# Dynamics and determinants of primaquine-induced methaemoglobinaemia in the radical cure of *Plasmodium vivax* malaria: a mathematical modelling study

**DOI:** 10.64898/2026.12.11.26370256

**Authors:** Ihsan Fadilah, Robert J Commons, Ayodhia P Pasaribu, Cindy S Chu, Erni J Nelwan, Francois Nosten, Inge Sutanto, Julie A Simpson, Kamala Thriemer, Megha Rajasekhar, Nicholas PJ Day, Nguyen H Chau, Robert Moss, Walter RJ Taylor, Ric N Price, J Kevin Baird, James A Watson

## Abstract

Relapsing *Plasmodium vivax* malaria is only cured with the 8-aminoquinoline drugs, primaquine or tafenoquine, which eliminate dormant liver-stage hypnozoites. These drugs variably increase methaemoglobin in blood with a dose dependent effect. Increased methaemoglobin following 8-aminoquinoline treatment is associated with greater anti-hypnozoite therapeutic efficacy; although it is not directly on the causal pathway. Despite the therapeutic importance of methaemoglobin, its dynamics and key determinants following primaquine or tafenoquine remain largely uncharacterised. We developed and calibrated a mechanistic population within-host model of primaquine-induced methaemoglobin using longitudinal measurements from 1,595 *P. vivax* patients with a G6PD activity of at least 30% (18,269 observations across five trials in Indonesia, Thailand, and Vietnam). Model-estimated methaemoglobin response to primaquine, the drug-induced increase in production at a given dose, varied substantially between patients, with a nearly tenfold difference between the 10^th^ and 90^th^ percentiles. Variability was not materially explained by age, sex, or baseline haemoglobin alone, and likely attributable to unmeasured effect modifiers such as *CYP2D6* polymorphisms. With primaquine dose regimen and other key patient characteristics held constant, each doubling of methaemoglobin exposure was associated with a 33-42% lower *P. vivax* recurrence rate (adjusted HR 0.67 [95% CI: 0.51-0.86] for empirical day 7 and 0.58 [0.41-0.83] for predicted AUC_0_*_−_*_28_). Empirical day 7 methaemoglobin and model-predicted AUC performed comparably as within-trial surrogate endpoints, with the latter more directly capturing cumulative drug exposure. These metrics may be used in future anti-relapse drug trials to help explain differences in recurrence rates between primaquine regimens and potentially identify patients at higher risk of recurrence.

## Introduction

*Plasmodium vivax* is the most geographically widespread cause of human malaria. The parasite remains endemic throughout South and Southeast Asia, the Western Pacific region, the Korean Peninsula, the Americas, and focal areas in the Middle East, and the Horn of Africa (Weiss et al., 2025). This pervasiveness reflects the parasite’s distinctive biological characteristic: it can form dormant liver-stage hypnozoites that can activate weeks, months, or even years later (i.e., relapse) after the initial blood-stage infection. The only effective drugs to prevent relapse following acute *P. vivax* malaria are the 8-aminoquinolines, primaquine and tafenoquine. Primaquine is currently the only widely available hypnozoitocidal drug. Tafenoquine is a single dose that cannot be stopped if haemolysis occurs, so it requires at least 70% glucose-6-phosphate dehydrogenase (G6PD) activity (Chu and Freedman, 2019); primaquine’s daily doses can be stopped, allowing use down to 30% activity, or weekly dosing in G6PD deficiency (World Health Organization, 2025).

Two main blood toxicities of 8-aminoquinolines are acute haemolytic anaemia and methaemoglobinaemia (oxidation of haemoglobin iron from Fe^2^*^+^* to Fe^3^*^+^* which prevents oxygen binding). Both result from oxidative damage to red blood cells (White et al., 2022). If methaemoglobinaemia reaches sufficiently high levels (e.g., over 10%) alongside hypoxic manifestations (e.g., cyanosis, headache, fatigue) (Mansouri and Lurie, 1993), it may risk hypoxia-associated morbidity and/or prevent patients from adhering to the full primaquine regimen required to clear hypnozoites. Despite being clinically recognised for over a century (Manson-Bahr, 1927), our understanding of 8-aminoquinoline-induced methaemoglobinaemia remains incomplete. While methaemoglobinaemia can be clinically severe and cause patient discomfort, most cases occur without symptoms and resolve within weeks after stopping the drug (Fryauff et al., 1995). Consequently, in malaria research, drug-induced methaemoglobinaemia has received less clinical attention than acute iatrogenic haemolysis. Relevant pharmacokinetic-pharmacodynamic modelling of 8-aminoquinoline-induced methaemoglobinaemia has only been conducted in animal models (Brueckner and Fleckenstein, 1991; Fasanmade and Jusko, 1995). Recently, two large pooled analyses demonstrated that higher primaquine- and tafenoquine-induced methaemoglobinaemia measured on day 7 is associated with improved anti-hypnozoite efficacy in G6PD-normal patients with *P. vivax* malaria (Fadilah et al., 2024; Watson et al., 2022), suggesting methaemoglobin could be used as a surrogate marker of radical cure efficacy. As methaemoglobinaemia represents both a safety and an efficacy signal in comparative trials of radical cure, an improved characterisation of methaemoglobin dynamics in response to 8-aminoquinoline exposure is warranted.

Primaquine does not oxidise haemoglobin directly. Its active hydroxylated metabolites, generated primarily by the polymorphic cytochrome P450 2D6 enzyme (CYP2D6) (Baird et al., 2018), are responsible for methaemoglobin formation, haemolysis in G6PD deficient patients, and anti-hypnozoite killing (White et al., 2022). The temporal dynamics of methaemoglobin reflects a balance between two opposing processes (Marrs and Bright, 1986): production (oxidation of haemoglobin to methaemoglobin) and reduction (enzyme-dependent reconversion of methaemoglobin back to functional haemoglobin, primarily through cytochrome *b*_5_ reductase and methaemoglobin reductases (Kinoshita et al., 2007)). To characterise these dynamics following daily primaquine dosing during radical cure, we developed a population within-host Bayesian mathematical model of primaquine-induced methaemoglobinaemia in *P. vivax* malaria. We calibrated this model using pooled individual patient data (IPD) from clinical trials of acute *P. vivax* malaria treated with primaquine to (1) characterise the expected dynamics and determinants of methaemoglobin concentrations and (2) evaluate the added prognostic value of this biomarker for later recurrences. We discuss potential improvements to the model and current limitations of methaemoglobin measurement as a surrogate endpoint for anti-hypnozoite efficacy in relapsing *P. vivax* malaria.

## Results

### Overview of pooled data

We included 1,595 patients with a recent diagnosis of acute uncomplicated *P. vivax* malaria who received multiday primaquine for relapse prevention and enrolled in antimalarial drug trials. The data were pooled from individuals across five clinical trials conducted in Southeast Asia (Indonesia, Thailand, and Vietnam) (Pasaribu et al., 2013; Sutanto et al., 2013; Nelwan et al., 2015; Chu et al., 2019; Taylor et al., 2019). Over one or two weeks, approximately half (771, 48.3%) and one-third (562, 35.2%) of patients received target daily doses of 0.5 and 1.0 mg base primaquine per kilogram body weight (mg/kg), respectively. Both regimens targeted a cumulative dose of 7.0 mg/kg. The remaining patients (262, 16.4%) received a target daily dose of 0.25 mg/kg over two weeks, giving a target cumulative dose of 3.5 mg/kg. All patients had normal G6PD activity, defined as at least 30% of the male population median by quantitative testing, or a negative result by qualitative testing (***Table 1***). ***Figure 1*** displays the methaemoglobin longitudinal data by study. For the recurrence endpoint, which are mostly relapses (Commons et al., 2020), patients were followed for at least 42 days and up to 120 days. All studies were previously evaluated as having low-to-moderate within-study risk of bias (Fadilah et al., 2024).

**Figure 1.**
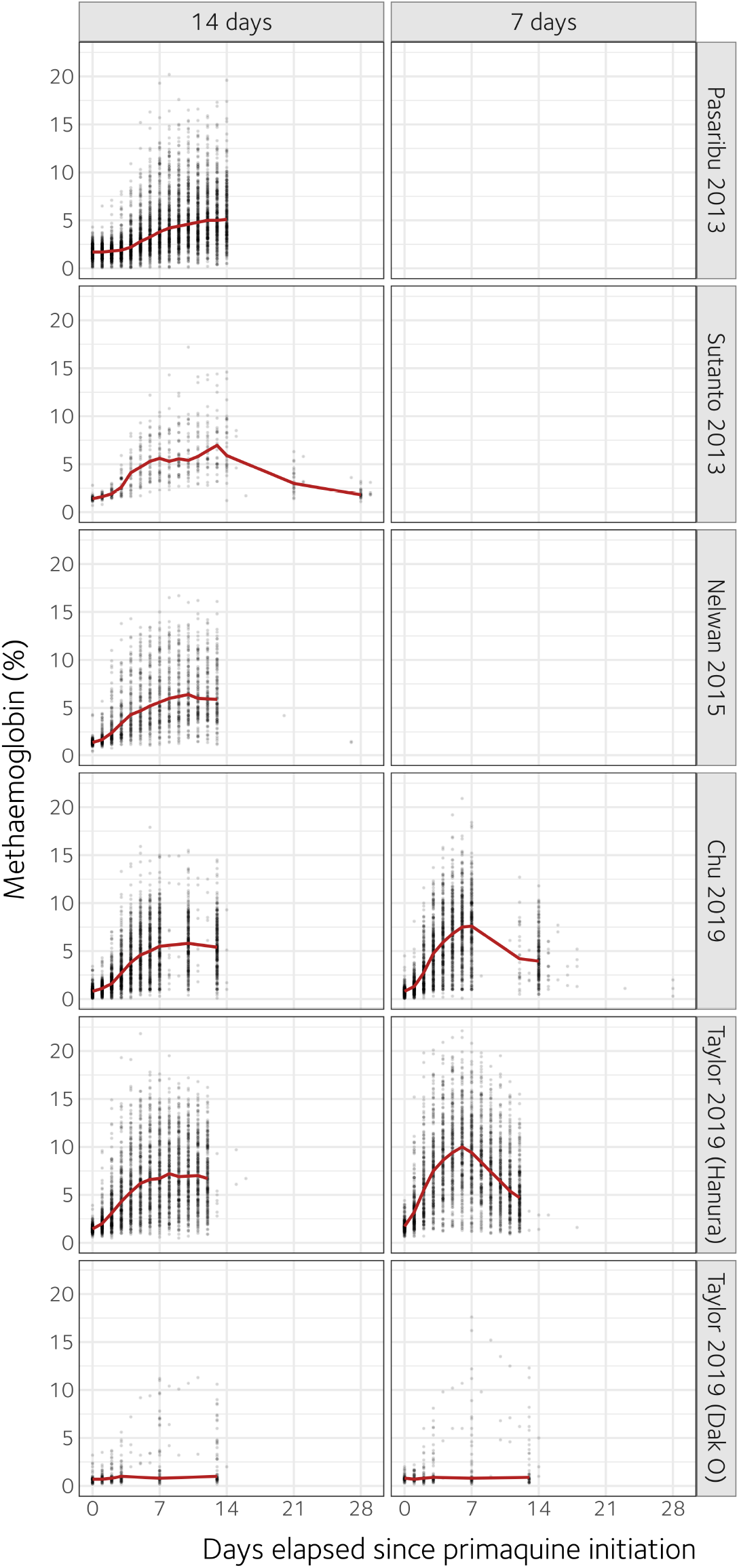
Daily methaemoglobin measurements across studies and primaquine regimens. Panels are stratified by study and primaquine regimen duration (7 or 14 days). Pasaribu 2013 administered low daily doses of primaquine, whereas Sutanto 2013, Nelwan 2015, Chu 2019, and Taylor 2019 (14-day regimens) administered intermediate daily doses. Chu 2019 and Taylor 2019 (7-day regimens) administered high daily doses of primaquine. Taylor 2019 comprised two study sites: Hanura (Indonesia) and Dak O (Vietnam). The red line shows the median at each time point with at least 20 observations (*n ≥* 20). Daily primaquine dose groups (mg/kg/day) are defined as: no primaquine, 0; low, 0 *< d <* 0.375; intermediate, 0.375 *≤ d <* 0.75; and high, *d ≥* 0.75, where *d* is the daily dose.

**Table 1.** Patient characteristics.

|  |  | **Study** |  |  |  |  |  |
| **Characteristic** | **Overall** | **Pasaribu 2013** | **Sutanto 2013** | **Nelwan 2015** | **Chu 2019** | **Taylor 2019 (Hanura)** | **Taylor 2019 (Dak O)** |
|---|---|---|---|---|---|---|---|
| **Number of patients** | 1595 | 303 | 38 | 120 | 578 | 451 | 105 |
| **Age (years)** | 18.0 (11.0, 29.9) | 13.0 (9.0, 25.0) | 27.0 (25.0, 29.0) | 28.0 (25.0, 31.0) | 20.0 (13.0, 32.0) | 13.9 (8.9, 26.9) | 21.3 (15.1, 32.7) |
| <5 | 90 (5.6%) | 26 (8.6%) | 0 (0%) | 0 (0%) | 24 (4.2%) | 39 (8.6%) | 1 (1.0%) |
| ≥5 and <15 | 549 (34.4%) | 144 (47.5%) | 0 (0%) | 0 (0%) | 168 (29.1%) | 212 (47.0%) | 25 (23.8%) |
| ≥15 | 956 (59.9%) | 133 (43.9%) | 38 (100%) | 120 (100%) | 386 (66.8%) | 200 (44.3%) | 79 (75.2%) |
| **Male sex** | 585 (36.7%) | 134 (44.2%) | 0 (0%) | 0 (0%) | 215 (37.2%) | 218 (48.3%) | 18 (17.1%) |
| **Body weight (kg)** | 46.0 (27.0, 56.0) | 35.0 (20.5, 50.0) | 64.0 (59.0, 72.0) | 69.0 (63.0, 74.0) | 47.0 (33.0, 54.0) | 37.6 (21.5, 52.0) | 50.0 (43.0, 60.0) |
| **Schizontocidal drug** |  |  |  |  |  |  |  |
| Artesunate/Amodiaquine | 146 (9.2%) | 146 (48.2%) | 0 (0%) | 0 (0%) | 0 (0%) | 0 (0%) | 0 (0%) |
| Artesunate/Pyronaridine | 60 (3.8%) | 0 (0%) | 0 (0%) | 60 (50.0%) | 0 (0%) | 0 (0%) | 0 (0%) |
| Dihydroartemisinin/Piperaquine | 956 (59.9%) | 157 (51.8%) | 0 (0%) | 60 (50.0%) | 290 (50.2%) | 449 (99.6%) | 0 (0%) |
| Quinine | 37 (2.3%) | 0 (0%) | 37 (97.4%) | 0 (0%) | 0 (0%) | 0 (0%) | 0 (0%) |
| Chloroquine | 395 (24.8%) | 0 (0%) | 0 (0%) | 0 (0%) | 288 (49.8%) | 2 (0.4%) | 105 (100%) |
| **Primaquine duration** |  |  |  |  |  |  |  |
| 7 days | 564 (35.4%) | 0 (0%) | 0 (0%) | 0 (0%) | 289 (50.0%) | 226 (50.1%) | 49 (46.7%) |
| 14 days | 1031 (64.6%) | 303 (100%) | 38 (100%) | 120 (100%) | 289 (50.0%) | 225 (49.9%) | 56 (53.3%) |
| **Primaquine daily dose (mg/kg/day)** | 0.54 (0.47, 0.97) | 0.31 (0.27, 0.34) | 0.51 (0.47, 0.59) | 0.53 (0.47, 0.60) | 0.87 (0.50, 1.00) | 0.69 (0.53, 1.03) | 0.62 (0.54, 1.06) |
| Low (>0 and <0.375) | 262 (16.4%) | 253 (83.5%) | 0 (0%) | 0 (0%) | 4 (0.7%) | 3 (0.7%) | 2 (1.9%) |
| Intermediate (≥0.375 and <0.75) | 771 (48.3%) | 50 (16.5%) | 38 (100%) | 120 (100%) | 282 (48.8%) | 226 (50.1%) | 55 (52.4%) |
| High (≥0.75) | 562 (35.2%) | 0 (0%) | 0 (0%) | 0 (0%) | 292 (50.5%) | 222 (49.2%) | 48 (45.7%) |
| **Primaquine total dose (mg/kg)** | 6.93 (6.30, 7.41) | 4.29 (3.75, 4.77) | 7.12 (6.56, 8.08) | 7.12 (6.46, 8.08) | 7.00 (6.68, 7.24) | 7.29 (6.77, 8.20) | 7.64 (7.00, 8.40) |

Numbers are median (first quartile, third quartile) or frequency (percentage). NA, not available; ACT, artemisinin-based combination therapy; mg, milligram; kg, kilogram. Taylor 2019 comprised two study sites: Hanura (Indonesia) and Dak O (Vietnam). Daily primaquine dose groups (mg/kg/day) are defined as: no primaquine, 0; low, 0 < *d* < 0.375; intermediate, 0.375 ≤ *d* < 0.75; and high, *d* ≥ 0.75, where *d* is the daily dose.

### Within-host model of primaquine-induced methaemoglobinaemia

We developed a population within-host model of primaquine-induced methaemoglobinaemia in *P. vivax* malaria. ***Figure 2*** illustrates the structural compartmental model. The key assumptions underlying our model are: (i) methaemoglobin production is substrate-limited: for a methaemoglobin fraction *M*, it scales with the unoxidised fraction (1 *− M*), rather than being a constant zero-order input as in a standard indirect-response model; (ii) the stimulatory effect of primaquine on methaemoglobin formation is subject to a metabolic activation delay, represented by an “effective dose” that builds up over the days following dose initiation as active metabolites accumulate; (iii) the dose-response relationship is adequately described by a power-law function, since the observed dose range lies within the near-linear region of the exposure-response curve (Fadilah et al., 2024), precluding reliable identification of a saturating (Hill-type) model; and (iv) on day 0, each patient’s methaemoglobin concentration is at their drug-free steady state, with no effect of acute uncomplicated *P. vivax* malaria on this baseline. There is some evidence that acute *P. falciparum* malaria elevates baseline methaemoglobin levels (Anstey et al., 1996). Further details on the mechanistic and statistical model are provided in the Methods section.

**Figure 2.**
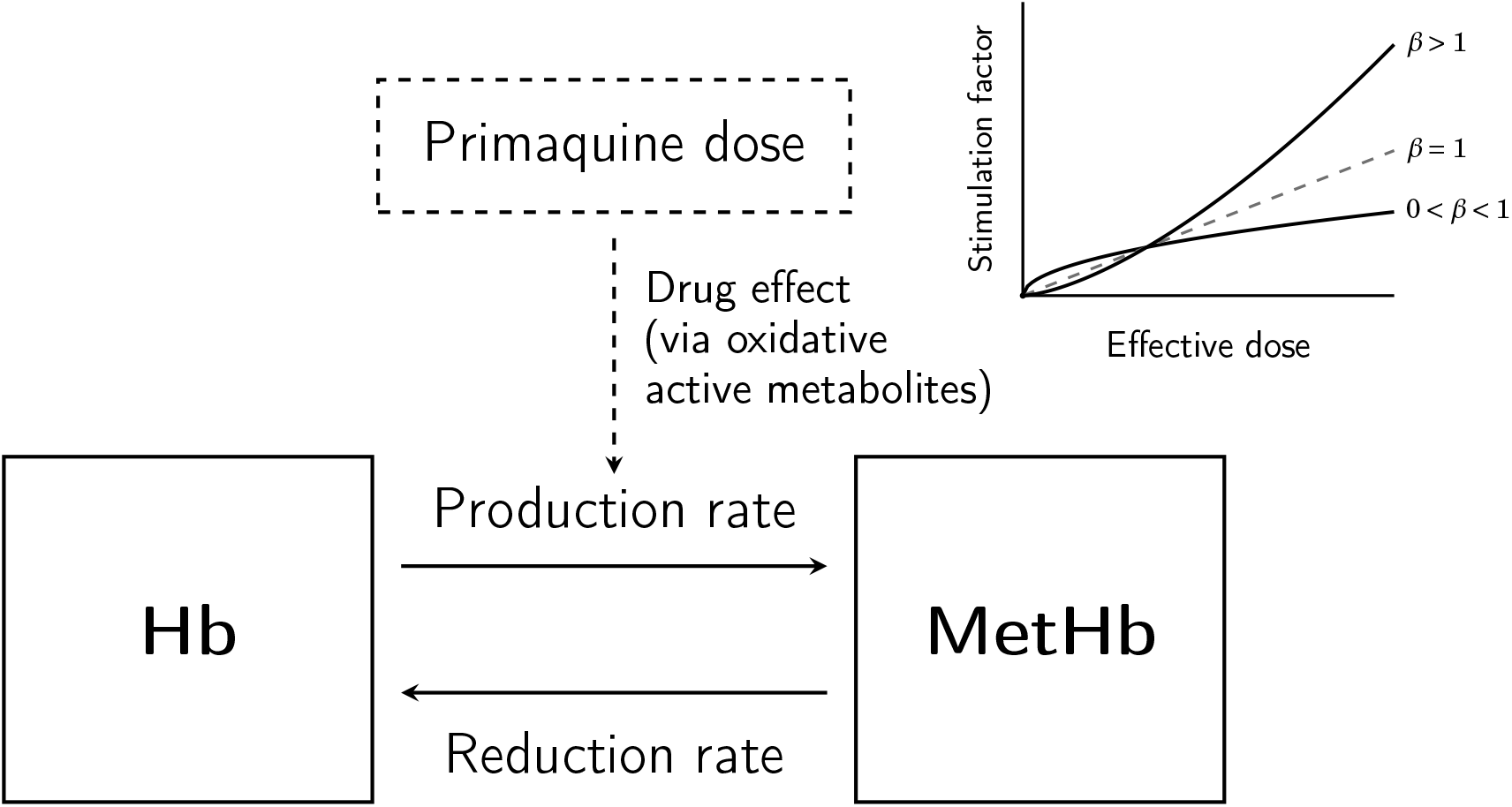
Compartmental model of primaquine-induced methaemoglobin formation and conversion. Reduced haemoglobin (Hb) is oxidised to methaemoglobin (MetHb) in response to primaquine exposure. The baseline oxidation (production) rate is amplified by oxidative primaquine metabolites generated primarily via CYP2D6-dependent activation. This overwhelms the endogenous reduction pathway and leads to methaemoglobin accumulation during radical cure treatment. The inset compares the stimulation factor *S*_p_ — the factor by which primaquine multiplies the rate of methaemoglobin production, relative to the drug-free rate (*S*_p_ = 1) — against the effective dose, i.e. the administered daily dose after allowing for the gradual accumulation of active metabolites. Curves are shown for three values of the dose exponent *β*, which governs how steeply the drug effect scales with dose: more than proportionally when *β >* 1, proportionally when *β =* 1, and less than proportionally when 0 *< β <* 1. All three use the same sensitivity coefficient (the magnitude of the drug effect at a given dose) and the same drug-free baseline.

We fitted the model within a Bayesian framework to the pooled methaemoglobin data from the 1,595 vivax patients with normal G6PD activity (18,269 unique measurements). The final fitted model showed satisfactory goodness-of-fit and convergence, with *R̂* *<*1.01 and effective sample sizes *>*4000 for all population- and individual-level parameters (see ***Figure A2***-***Figure A5*** for other diagnostics), as well as good predictive accuracy (***Figure 3***, ***Figure A7***). Our model demonstrated substantial posterior updating (***Figure A6***), indicating high data informativeness and parameter identifiability. Key model parameter estimates are shown in ***Table 2***.

**Figure 3.**
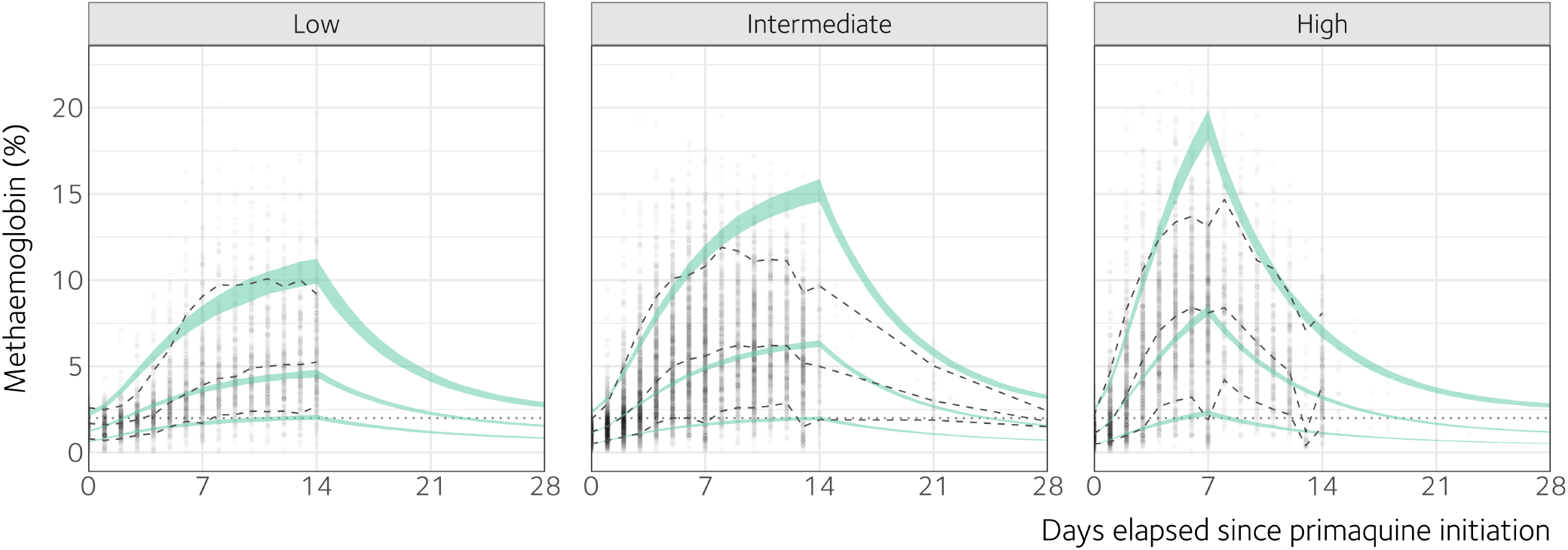
Bayesian visual predictive checks for concentration-time trajectories. Top: Observed 10^th^, 50^th^, and 90^th^ percentiles (dashed lines) are shown with their corresponding 80% prediction intervals, overlaid on the observed data points (black transparent dots). Dotted horizontal lines indicate the threshold below which methaemoglobin concentrations (*<*2%) are considered within the physiological range. Observed 10^th^, 50^th^, and 90^th^ percentiles were computed at dose values with n *≥*25 observations. Bottom: Bars represent the 80% prediction intervals (simulated) or the empirical 10^th^ and 90^th^ percentiles (observed) across patients. Daily primaquine dose groups (mg/kg/day) are defined as: low, 0 *< d <* 0.375; intermediate, 0.375 *≤ d <* 0.75; and high, *d ≥* 0.75, where *d* is the daily dose.

**Table 2.** **Summary of key parameter estimates from the fitted power-law indirect-response model.*^a^***

| **Parameter** | **Population median<br>(95% CrI)** | **Inter-individual variation:<br>median (10<sup>th</sup> to 90<sup>th</sup> percentiles)** |
|---|---|---|
| Steady-state methaemoglobin (%) | - | 1.0 (0.7-1.4) |
| Turnover rate (day<sup>−1</sup>)<sup>*b*</sup> | 0.161 (0.156-0.167) | - |
| Primaquine sensitivity coefficient (scaling factor)<sup>*c*</sup> | 13.3 (12.3-14.4) | 12.3 (3.6-33.0) |
| Delay time (days)<sup>*d*</sup> | 4.5 (4.2-4.8) | - |
| Shape parameter<sup>*e*</sup> | 1.28 (1.19-1.37) | - |
| Residual coefficient of variation (%)<sup>*f*</sup> | 42.1 (41.6-42.7) | - |

<sup>*a*</sup> Posterior medians are presented with 95% credible intervals (CrIs). Inter-individual variation is expressed as median with 10<sup>th</sup> and 90<sup>th</sup> percentile bounds across patients’ posterior medians. Dashes (-) indicate not estimated.
<sup>*b*</sup> Turnover rate, *k*<sub>total</sub> = *k*<sub>prod,*p*</sub> + *k*<sub>red,*p*</sub> (Eq. 4): the sum of the methaemoglobin production and reduction rate constants.
<sup>*c*</sup> Sensitivity coefficient, exp(*α*), in the methaemoglobin production multiplier 1 + exp(*α*)*d*<sub>eff</sub><sup>*β*</sup>, where *d*<sub>eff</sub> is the effective primaquine dose, taken as its numerical value in mg/kg/day. At *d*<sub>eff</sub> = 1 mg/kg/day, the drug-induced increase relative to baseline equals exp(*α*).
<sup>*d*</sup> Calculated as 3/*λ*, corresponding to the time required to reach approximately 95% of the maximum delayed effect.
<sup>*e*</sup> Dose exponent (*β*); values > 1 indicate that drug-induced stimulation of methaemoglobin production increases more than proportionally with effective dose.
<sup>*f*</sup> Proportional (multiplicative) residual error in observed methaemoglobin around the model prediction, after accounting for between-patient variation. It reflects measurement noise and within-patient fluctuations not captured by the model.

The fitted model identified a dose-dependent methaemoglobin response. The estimated turnover rate (*k*_total_, the sum of the production and reduction rate constants) was 0.161 day*^−^*^1^ (95% CrI: 0.156-0.167); for example, after treatment stops, methaemoglobin moves back towards baseline by about one-sixth of the remaining difference each day, closing roughly half the gap in 4 days. Doubling the effective daily dose increased the drug-induced component of methaemoglobin production 2.4-fold (95% CrI: 2.3–2.6), more than the 2-fold expected if the effect were proportional to dose (*β* = 1.28, 95% CrI: 1.19–1.37). Inter-individual variability in sensitivity to primaquine (the magnitude of the drug-induced increase in methaemoglobin production at a given dose) was substantial, with nearly a 10-fold difference between the 10^th^ and 90^th^ percentiles, indicating meaningful heterogeneity in drug metabolism across patients. Baseline steady-state methaemoglobin concentrations were estimated at approximately 1.0%, consistent with known physiological expectations (1–2%). The residual coefficient of variation was 42.1% (95% CrI: 41.6-42.7), indicating substantial proportional scatter around individual predictions, reflecting the noise of transcutaneous CO-oximetry.

### Dose-dependent methaemoglobinaemia and its determinants

The estimated delayed drug effect and dose-response relationship are shown in ***Figure 4***. The modelled effective dose increased gradually after treatment began, approaching the full administered daily dose within approximately one week. Within the standard radical cure regimens evaluated, primaquine daily dose was a primary determinant of methaemoglobinaemia, with a monotonic increase in day 7 concentrations. Individual sensitivity to primaquine varied by patient age (non-linear J-shaped relationship) and sex (female-to-male ratio: 0.83 [95% CrI: 0.75-0.93]), whereas no clear trend with baseline haemoglobin was evident (***Figure A1***). Two unmeasured factors contributed substantially to methaemoglobin variation: differences in patient sensitivity to primaquine and systematic measurement differences across study sites. After accounting for age, sex, and baseline haemoglobin, patients one standard deviation above the typical patient on the log-sensitivity scale were 2.55 times as sensitive to primaquine (95% CrI: 2.43-2.67). This variation may partly reflect CYP2D6 polymorphisms. Median site-specific measurement bias ranged from −28% to +60% relative to model expectations. These latent effects were as large as or larger than the effect of measured covariates.

**Figure 4.**
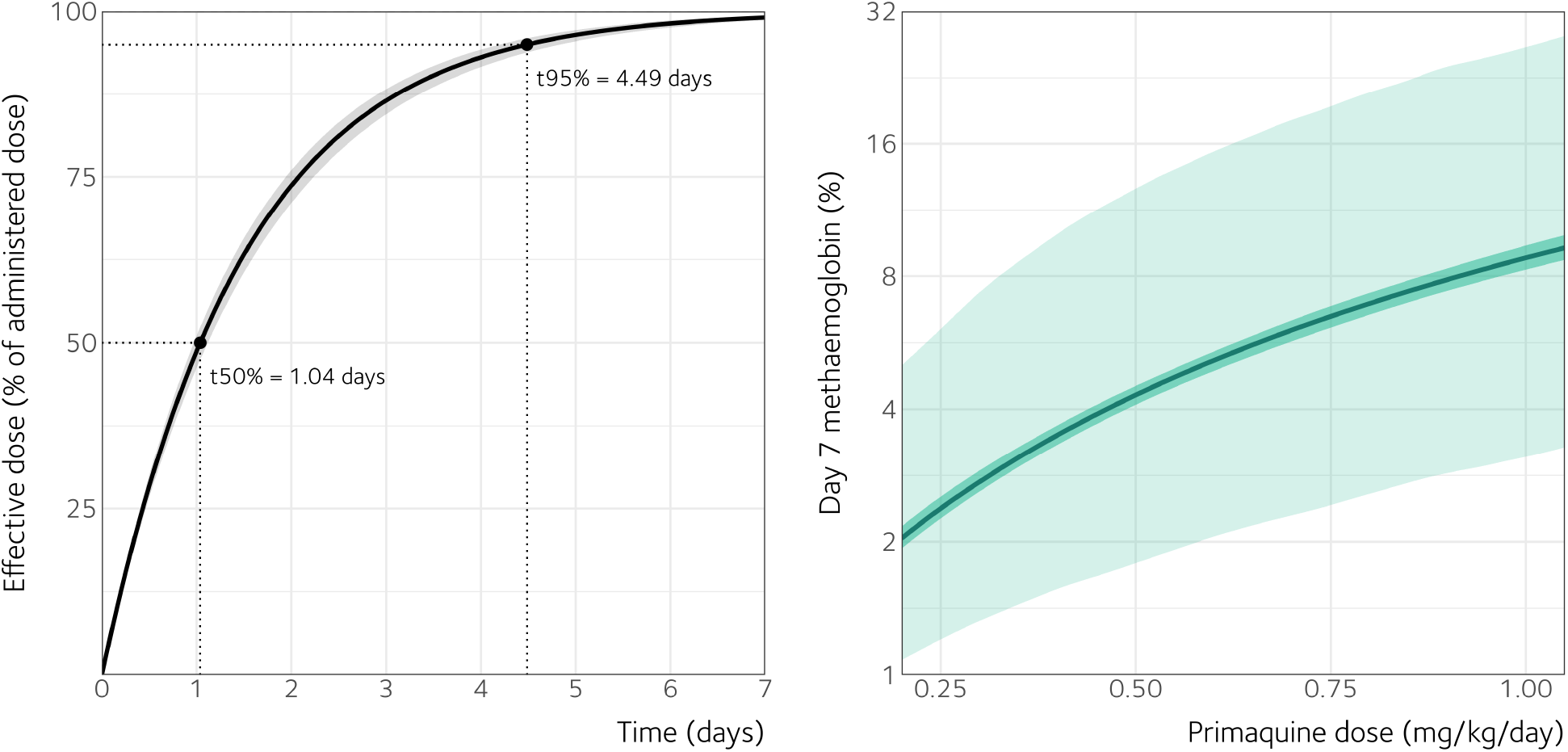
Simulated predictions of the delayed primaquine effect model. Left panel shows the predicted time course for achieving the full effect following primaquine administration, expressed as the effective dose relative to the administered dose. The solid line represents the posterior median effective dose trajectory and the shaded region represents the 95% credible interval (CrI). Right panel shows the relationship between primaquine effective dose and predicted methaemoglobin at day 7. Site effect set to zero (population-average site). Solid line: posterior median; inner band: 95% CrI; outer band: 80% prediction interval. The CrI reflects uncertainty in fixed parameters and site calibration only (population-average response) while the PI additionally includes between-patient variability and residual measurement error.

### Methaemoglobin as a surrogate endpoint

A surrogate endpoint can be utilised to improve either drug development and/or individual patient management (Korn and Freidlin, 2018). We discuss three related but distinct purposes of surrogacy: within-trial, across-trial, and individual-level surrogacy (see the Methods section for further explanation). We assume the same causal directed acyclic graph as before (Fadilah et al., 2024), in which increases in methaemoglobin concentrations early during radical cure treatment and decreases in *P. vivax* recurrence rates weeks to months later are both caused by primaquine’s active metabolites.

For within-trial surrogacy, we found that patients with higher primaquine-induced methaemoglobin production developed fewer *P. vivax* recurrences (***Figure 5***). For a given primaquine regimen and key covariates, a doubling in each of the four metrics evaluated (empirical day 7 and predicted day 7, peak, and area under the curve) was prognostic of a reduction in *P. vivax* recurrence rates by approximately 30-40% (***Table 3***). The predicted area under the methaemoglobin concentration curve (from day 0 to 28: AUC_0-28_) appeared to show stronger prognostic value than the other metrics, although interval estimates generally overlapped. We were unable to assess across-trial surrogacy because the available number of informative trials (n = 2) for this analysis was limited.

**Figure 5.**
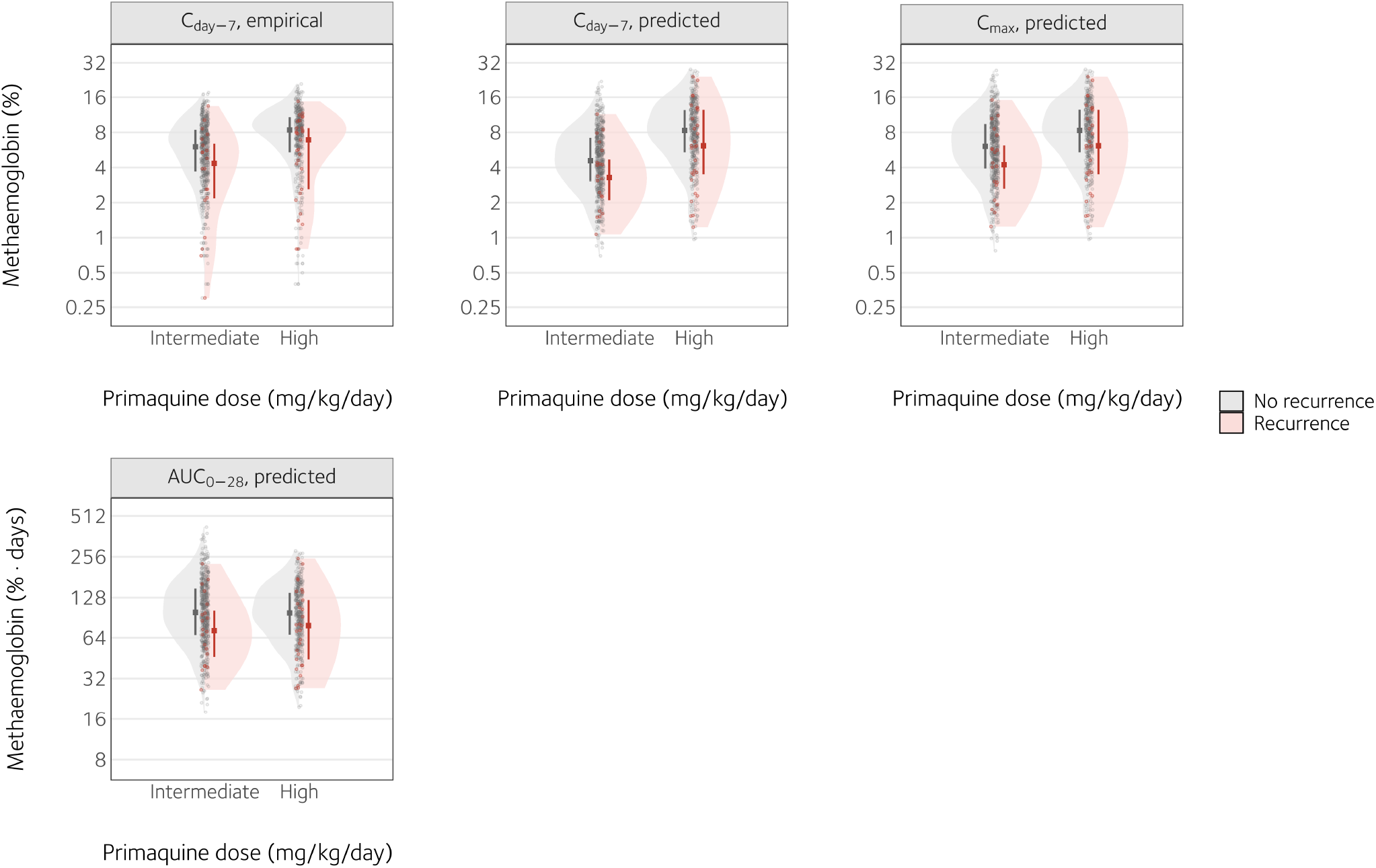
Methaemoglobin levels across four metrics stratified by primaquine dose group and recurrence status by day 120. Solid squares represent median values with vertical lines extending to the interquartile ranges (25^th^ to 75^th^ percentiles). Density plots (semi-transparent shaded regions) overlay the individual observations for each group. Four metrics are shown: *C*_day-7_, empirical (observed day 7 methaemoglobin concentration); *C*_day-7_, predicted (model-predicted day 7 methaemoglobin concentration); *C*_max_, predicted (model-predicted peak methaemoglobin concentration); and AUC_0−28_, predicted (model-predicted area under the concentration-time curve from baseline to day 28). Patients stratified by low, intermediate, and high primaquine doses (mg/kg/day) are further stratified by recurrence status (red circle = recurrence; black circle = no recurrence). Within a dose group, across all four metrics, patients who developed vivax malaria recurrence typically had lower methaemoglobin exposure compared to those without recurrence. However, the low-dose group contained too few patients with follow-up of at least 120 to allow reliable comparisons, and interpretation here should be restricted to intermediate and high-dose groups. Similar AUC_0−28_ values between intermediate and high-dose groups reflect equivalent total dose regimens administered over different dosing schedules. Daily primaquine dose groups (mg/kg/day) are defined as: no primaquine, 0; low, 0 *< d <* 0.375; intermediate, 0.375 *≤ d <* 0.75; and high, *d ≥* 0.75, where *d* is the daily dose.

**Table 3.** Estimated hazard ratios for *P. vivax* recurrence within days 7-120 post-treatment.

| **Surrogate methaemoglobin metric** | **HR (95% CI)** | **p-value** |
|---|---|---|
| Log<sub>2</sub>(observed day 7 concentration) | 0.67 (0.51-0.86) | 0.0023 |
| Log<sub>2</sub>(predicted day 7 concentration) | 0.63 (0.47-0.84) | 0.0019 |
| Log<sub>2</sub>(predicted peak concentration) | 0.64 (0.48-0.85) | 0.0022 |
| Log<sub>2</sub>(AUC from baseline to day 28) | 0.58 (0.41-0.83) | 0.0024 |

Cox proportional hazards models were fitted separately, each adjusted for primaquine duration, primaquine daily dose, age, sex, parasite density at baseline, stratified by study site. Outcome is vivax recurrence within days 7-120 post-treatment. CI, confidence interval; AUC, area under the concentration-time curve.

For individual-level surrogacy, two aspects were considered. ***Figure 4*** suggests a dose-dependent relationship with substantial inter-individual variability. For example, high methaemoglobin concentrations (e.g., *≥*5%, *≥*7.5%, and *≥*10% in patients receiving 14-day 0.25 mg/kg/day, 14-day 0.5 mg/kg/day, and 7-day 1 mg/kg/day regimens, respectively) suggest that patients likely produce sufficient active metabolites. Conversely, low concentrations suggest at least two possibilities: (i) patients likely produce insufficient active metabolites in a supervised setting where adequate compliance can be ensured, or (ii) regimen noncompliance. Together with the expected reduction in *P. vivax* recurrence rates as methaemoglobin concentrations increase, methaemoglobin concentrations (regardless of metric used) could potentially serve as an informative predictor of individual-level prognosis for *P. vivax* recurrence following radical cure.

## Discussion

Progress in optimising radical cure for *P. vivax* malaria has been slow, partly because evaluating anti-relapse efficacy is logistically demanding. Trials require months of follow-up to detect recurrences, increasing costs and limiting the number of doses and drug combinations that can be evaluated. Uncertainty over whether tafenoquine’s limited efficacy with dihydroartemisinin–piperaquine reflects inadequate dosing or a drug-drug interaction highlights this need (Sutanto et al., 2023; Watson et al., 2021). If validated as a surrogate for anti-relapse efficacy, methaemoglobin could help identify promising regimens in smaller, shorter exploratory trials before definitive evaluation.

Higher methaemoglobin concentrations were incrementally predictive of improved efficacy, i.e., lower rates of *P. vivax* recurrence, after accounting for primaquine dose and other key covariates. Southeast Asian populations are known to carry a higher frequency of reduced-function *CYP2D6* alleles, with the *\*10* allele occurring at frequencies up to 50% in this region (Dorji et al., 2019). CYP2D6 is the primary enzyme catalysing primaquine bioactivation to its active metabolites, which are essential for anti-malarial efficacy against liver-stage hypnozoites (Pybus et al., 2013; Baird et al., 2018). In treated patients with acute *P. vivax* malaria, primaquine exposure is both a necessary cause and a primary determinant of methaemoglobinaemia, acting in conjunction with CYP2D6-catalysed bioactivation. Trials including concurrent no-primaquine control arms consistently showed that methaemoglobin levels remained stable at approximately 1% without primaquine exposure (Lacerda et al., 2019; Sutanto et al., 2023, 2013; Taylor et al., 2019; Walsh et al., 2004).

We observed that increasing doses of daily primaquine exposure administered over 7 or 14 days of treatment increased day 7 methaemoglobin concentrations monotonically, consistent with findings from our prior work that also included Latin American populations (Fadilah et al., 2024). We predicted that day 7 concentrations represent a good approximation to peak methaemoglobin level under standard dosing regimens. The AUC_0-28_ also appeared as a proxy for cumulative primaquine exposure. Our model predicted similar AUC values for regimens targeting identical total doses despite different daily dosing schedules. Inter-individual variation in methaemoglobin response to primaquine due to unmeasured factors was substantial (e.g., likely particularly due to CYP2D6 polymorphisms) compared to age and sex effects. We observed that female sex was associated with lower methaemoglobin responses, which may partly reflect unmeasured *G6PD* heterozygosity with intermediate activity in the study population. G6PD-deficient individuals show paradoxically lower methaemoglobin formation than G6PD-replete individuals following primaquine exposure (Brewer et al., 1962). Although the precise reason is currently unclear, this counter-intuitive observation may reflect selective haemolysis of the most oxidatively-stressed (oldest) erythrocytes in G6PD deficiency, which are preferentially destroyed and removed from circulation. Consequently, the remaining younger erythrocytes, with greater G6PD enzymatic reserves, are more resistant to oxidant-induced methaemoglobin formation. Despite these complexities, our mechanistic model provided a satisfactory fit to the data.

Ideally, primaquine’s active metabolites, i.e., 5-hydroxyprimaquine and its derivatives, would be the optimal surrogate endpoint, as they likely represent true mechanistic mediators on the causal pathway to hypnozoite kill and *P. vivax* recurrence prevention (Baird, 2019). However, these metabolites are highly unstable and undergo rapid oxidation, precluding reliable plasma measurement (Marcsisin et al., 2016). Methaemoglobin, which accumulates with increasing primaquine exposure, offers practical utility as a stable alternative surrogate biomarker (White et al., 2022; Fadilah et al., 2024). Recently, 5,6-orthoquinone, a urinary metabolite of primaquine, has similarly been proposed as a biomarker of efficacy (Vernandes et al., 2026; Vanachayangkul et al., 2022). The applicability of methaemoglobin as a surrogate endpoint can differ, either for (i) drug development, where valid surrogates may expedite compound screening and optimisation and reduce trial sample sizes; and (ii) clinical practice, which may guide individual treatment decisions based on measured methaemoglobin levels (e.g., adjusting the primaquine dose according to the methaemoglobin response). An ideal surrogate endpoint satisfies both purposes simultaneously, but this need not be the case.

This within-trial prognostic utility suggests that primaquine-induced methaemoglobinaemia can inform early treatment outcomes in comparative trials: methaemoglobin levels provide both an early biomarker for assessing treatment prognosis and a complementary mechanistic explanation for why a particular regimen succeeds or fails to prevent recurrence. This satisfies within-trial surrogacy for improving drug development. Across-trial surrogacy, whereby treatment effects on the surrogate biomarker at the trial level predict treatment effects on the clinical outcome (Buyse et al., 2000), represents another important but a distinct validation method. In the current analysis, we could not assess across-trial surrogacy due to the scarcity of trials for this analysis. However, following recent recognition of 8-aminoquinoline-induced methaemoglobinaemia as a surrogate biomarker for anti-relapse efficacy (Watson et al., 2022; Fadilah et al., 2024), a number of ongoing trials have incorporated methaemoglobin concentrations as secondary efficacy endpoints, including TADORE (NCT06148792), TADORE+ (NCT07060794), and SEADOT (NCT04704999). As these and future 8-aminoquinoline trials increasingly publish detailed methaemoglobin data, the evidence base for across-trial surrogacy validation will accumulate.

In theory, methaemoglobin measurement also may help inform personalised treatment during acute *P. vivax* malaria. In an adherent patient treated with an adequate dose, lower-than-expected methaemoglobin responses suggest impaired CYP2D6-mediated bioactivation and consequently carry higher risk of subsequent relapse. However, when low responses occur systematically across multiple patients, exceeding the expected local prevalence of impaired CYP2D6 activity, alternative causes warrant investigation including device miscalibration or calibration drift, suboptimal measurement procedures (e.g., excessive ambient light interfering with the optical sensor), population-level measurement bias (e.g., skin pigmentation affecting device readings), or counterfeit or substandard drugs. Reduced adherence to the radical cure regimen is also a possibility. Development and validation of clinical prediction models for individual relapse risk constitutes a separate and important step for this purpose. Other key predictors of recurrence risk include baseline transmission intensity and the population reservoir of latent hypnozoites (White, 2011; Chu et al., 2026), which can show meaningful spatiotemporal variation. Consequently, temporal and geographical validation, coupled with continuous model updating to account for these changes, is essential for clinical implementation of methaemoglobin-informed personalised treatment.

Our study has several limitations. First, we could not include studies from Latin America in our pooled analysis as their data-sharing terms did not extend to this secondary analysis. We could not include key mechanistic covariates, i.e, CYP2D6 activity and G6PD activity, as these were not uniformly measured across trials. Incorporating these covariates in future models would likely better explain inter-individual variability in drug response. We modelled drug effect delay and turnover rate phenomenologically merely as nuisance parameters. Detailed data on, for example, antioxidant depletion and enzyme saturation kinetics, could better improve model interpretability. Site-specific effects (including measurement procedures, skin pigmentation, drug quality, and co-medications) could not be decomposed as data on these factors were unavailable. Future studies could systematically capture these variables to reduce measurement heterogeneity.

In summary, primaquine daily dose for radical cure of *P. vivax* malaria is a primary determinant of methaemoglobinaemia. Substantial inter-individual variability in methaemoglobin sensitivity may reflect underlying latent differences in CYP2D6 and G6PD activity. Higher methaemoglobin concentrations provided incremental prognostic value for predicting later *P. vivax* recurrence. Methaemoglobin shows promise as both a surrogate biomarker for 8-aminoquinoline efficacy in drug development and a potential clinical tool for patient management. Future studies can further systematically characterise the determinants of methaemoglobin measurements to improve reliability for these research and clinical applications.

## Methods

### Study and patient selection

This study extends our original work (Fadilah et al., 2024) to develop a mechanistic model of methaemoglobin dynamics in response to primaquine exposure. The patient selection process, inclusion–exclusion criteria, and data description have been reported in detail previously. Briefly, we performed a systematic review from 1 January 2000 to 29 September 2024 to identify clinical trials of *P. vivax* malaria involving patients treated with primaquine for radical cure. Authors from eligible studies were invited to contribute IPD through the collaborative data-reuse platform Infectious Diseases Data Observatory (IDDO) and to join the Primaquine Methaemoglobin Study Group.

In the current modelling study, we excluded 176 individuals from three industry-sponsored trials (Llanos-Cuentas et al., 2014, 2019; Lacerda et al., 2019) due to a recent policy restricting data sharing outside sand-boxed environments. Therefore, 1,571 individuals from five trials conducted in Indonesia, Thailand, and Vietnam provided IPD for this analysis. An additional 24 patients from these five trials were re-included in the mechanistic model because it required fewer covariates than the surrogacy models. This study analysed pseudo-anonymised data from IDDO. Original data controllers ensured datasets were collected with appropriate local ethical approvals and informed consent. IDDO performed additional de-identification during curation to ensure pseudonymisation before release. This IPD based analysis met the Oxford Tropical Research Ethics Committee criteria for waiving ethical review and patient informed consent, as it represents a secondary analysis of existing pseudonymised data without new patient recruitment or interventions.

### Measurements

Methaemoglobin concentrations, expressed as a fraction (range: 0–100%) of total haemoglobin concentration, were measured by transcutaneous pulse CO-oximetry in all included studies. The day 7 measurement was a prespecified time point of interest and approximately corresponds to when methaemoglobin concentrations reach their peak following the start of the daily radical cure regimen. Drug exposure was defined as the weight-adjusted daily primaquine dose (i.e., mg of primaquine base per kg of body weight [mg/kg]). Baseline haemoglobin (g/dL) was measured either using the HemoCue^TM^ system or a complete blood count. Age was recorded in continuous years, and sex was recorded as either male or female. Baseline parasite density (asexual parasites/*µ*L) was measured using microscopy on blood smears. Other baseline information, such as the blood-stage schizontocidal drug and study site, were collected according to each study’s protocol. For the surrogacy analysis, we collected data on first recurrent *P. vivax* parasitaemia, ascertained by blood-smear microscopy, occurring between day 7 and day 120 irrespective of symptoms, as well as other censoring events: parasitaemia from any other species of malaria, loss to follow-up, blood smear gap of >60 days, or the last day of the study.

### Mechanistic and statistical model

#### Notation

To specify the population within-host model for methaemoglobin dynamics in response to radical cure primaquine, we use the following notation:

| **Notation** | **Definition** |
|---|---|
| *s* = 1,…,*N*<sub>site</sub> | Study site index |
| *p* = 1,…,*N*<sub>pat</sub> | Patient index |
| *t* = 1,…,*T*<sub>*p*</sub> | Day index for patient *p* |
| *i* = 1,…,*N*<sub>obs</sub> | Observation index (subset of patient-days) |
| *d*<sub>*p*,*t*</sub> | Primaquine dose given to patient *p* on day *t* (mg/kg) |
| *M*<sub>*p*,*t*</sub> | Model-predicted methaemoglobin concentration for patient *p* on day *t* |
| *y*<sub>*i*</sub> | Observed methaemoglobin concentration for observation *i* |
| *s*(*i*) | Study site at which observation *i* was recorded |
| *p*(*i*),*t*(*i*) | Patient and day corresponding to observation *i* |

#### Structural model

Primaquine does not directly oxidise haemoglobin. Its active hydroxylated metabolites, generated primarily by CYP2D6, are responsible for methaemoglobin formation. The observed methaemoglobin at any point in time reflects a balance between two opposing processes (***Figure 2***): production (i.e., oxidation of reduced haemoglobin to methaemoglobin) and reconversion (i.e., enzyme-dependent reduction of methaemoglobin back to functional haemoglobin, mainly by cytochrome b_5_ reductase).

We model this balance using a modified indirect-response framework. In the classification of Dayneka et al. (1993), our model most closely resembles their type-III formulation, where the drug stimulates the production of the response variable (methaemoglobin). However, the standard type-III model considers the production rate as a zero-order constant input. Following Fasanmade and Jusko (1995), who modelled methaemoglobin formation by the related 8-aminoquinoline compound WR242511 (no established common name), we instead specify production in our model to depend on the fraction of reduced haemoglobin remaining (1*−M*). This reflects the fact that the substrate available for oxidation is finite: as methaemoglobin builds up, less reduced haemoglobin remains, and production naturally slows. A similar formulation was used by Brueckner and Fleckenstein (1991) for the primaquine analogue WR238605 (later developed as tafenoquine).

The resulting differential equation for patient *p* is as follows.

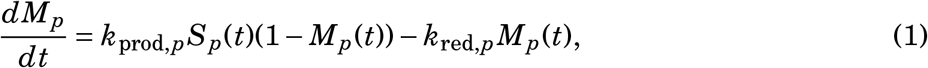

where *k*_prod,_*_p_* is the patient specific rate constant for methaemoglobin production, *k*_red,_*_p_* is the patient specific rate constant for methaemoglobin reduction, and *S_p_*(*t*) *≥* 1 is a time-varying stimulation factor that depends on the primaquine dose (i.e., dose effect multiplier on production rate). Because methaemoglobin observations are recorded daily, we step through this equation one day at a time (forward-Euler discretisation with Δ*t =* 1 day):

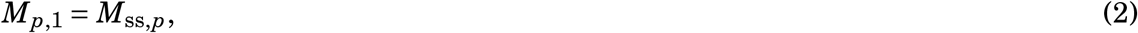

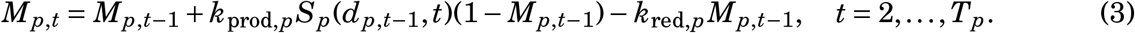

#### Steady-state reparameterisation

Rather than estimating *k*_prod,*p*_ and *k*_red,*p*_ directly (Marrs and Bright, 1986), which can be highly correlated and hard to estimate separately, we reparameterise in terms of two quantities with clearer biological meaning:

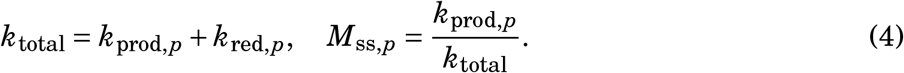

Here, *k*_total_ is the methaemoglobin turnover rate (day*^−^*^1^), defined as the sum of the production and reduction rate constants. It sets how quickly methaemoglobin changes when drug exposure changes: a larger *k*_total_ means methaemoglobin rises faster during treatment and falls back to baseline faster after treatment stops. Because the model advances in daily steps, *k*_total_ is constrained to (0, 1) (see Implementation). We treat *k*_total_ as a shared population-level parameter. *M*_ss,_*_p_ ∈* (0, 1) is the drug-free steady-state methaemoglobin fraction for patient *p* (approximately 1% in healthy individuals). This steady-state level is allowed to vary between patients to reflect natural inter-individual variation in baseline methaemoglobin. The individual rate constants are recovered as:

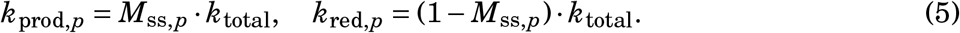

The latent steady state *M*_ss,_*_p_* is given a log-normal prior centred at 1%. When a day 0 methaemoglobin observation is available for patient *p*, it directly updates the posterior of *M*_ss,_*_p_* through the shared likelihood; patients without a day 0 measurement (n = 27, 1.7%) are shrunk towards the population prior.

The stimulation function *S_p_*(*d*, *t*) captures how a given dose on a given day amplifies methaemoglobin formation. It has two components: a metabolic activation delay and a power-law dose-response relationship.

#### Metabolic activation delay

Primaquine itself has little direct oxidising activity. It must first be converted to reactive hydroxylated metabolites. We model the build-up of effective drug exposure over the treatment course as:

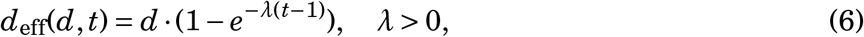

where *λ* is the delay rate constant and *t* is the day index. On day 1 (*t =* 1), the effective dose is zero (the drug has yet to be sufficiently metabolised). Over subsequent days, *d*_eff_ rises towards the full administered dose *d*. The time for 95% of the full effective dose to be reached is *t*_95_ *=* ln(20)/*λ*. At the prior median *λ =* 0.50/day, this corresponds to approximately 6 days.

This is a phenomenological parametrisation, similar to that previously used to model primaquine-induced haemolysis (Watson et al., 2025). The delay factor *λ* does not represent the pharmacokinetics of any single dose, but captures the net time-dependent process by which methaemoglobin levels build up after dosing begins. Biologically, this may reflect a combination of factors, including gradual accumulation of reactive metabolites in the red blood cell and progressive depletion of intracellular antioxidant defences (such as glutathione and NADPH). As these protective mechanisms become overwhelmed, a greater proportion of haemoglobin is oxidised to methaemoglobin with each successive day of dosing.

#### Dose-response relationship

During model development, we initially used a sigmoidal (Hill) *E_max_* function for the dose-response. However, over the narrow range of daily doses studied (0.25 to 1 mg/kg), the *E_max_* and *ED*_50_ parameters were not separately identifiable. We therefore use a power-law dose-response, which is linear on the log-log scale:

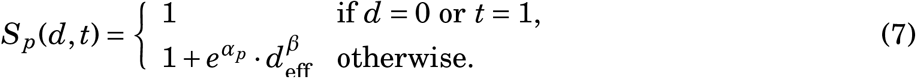

where *α_p_* is the individual log-sensitivity for patient *p* (log-scale intercept of the dose-response) and *β >* 0 is a shared dose-scaling exponent (the slope on the log-log scale), assumed to be common at the population level across patients. The exponent *β* determines how the drug-induced component of the production multiplier changes with effective dose: proportionally when *β =* 1, less than proportionally when 0 *< β <* 1, and more than proportionally when *β >* 1. Because *e^α_p_^ >* 0, the dose effect multiplier *S_p_ >* 1 whenever *d*_eff_ *>* 0, ensuring the drug always increases methaemoglobin production above steady-state.

#### Individual sensitivity to primaquine

We used a Bayesian hierarchical model framework allowing for inter-individual variation in the sensitivity to radical cure primaquine exposure. The individual log-sensitivity *α_p_* combines a population mean, fixed covariate effects, and a residual patient-level random effect:

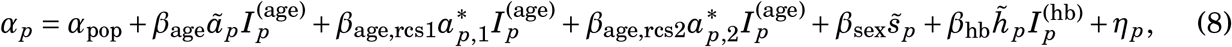

Where

| **Notation** | **Definition** |
|---|---|
| *α*<sub>pop</sub> | Population mean log-sensitivity at reference covariate val-ues (median age, median baseline haemoglobin, neutral sex) |
| *β*<sub>age</sub> | Linear effect of age on log-sensitivity, per year above the sample median |
| *β*<sub>age,rcs1</sub>, *β*<sub>age,rcs2</sub> | Nonlinear age effects, per unit of the corresponding spline basis term; together with *β*<sub>age</sub> they define the shape of the age-sensitivity relationship |
| *β*<sub>sex</sub> | Effect of sex on log-sensitivity; exp(*β*<sub>sex</sub>) is the female-to-male ratio of primaquine sensitivity |
| *β*<sub>hb</sub> | Effect of baseline haemoglobin on log-sensitivity, per g/dL above the sample median |
| *ã*<sub>*p*</sub> | Age centred at the sample median (years) |
| *a*<sup>\*</sup><sub>*p*,1</sub>,*a*<sup>\*</sup><sub>*p*,2</sub> | Two nonlinear restricted cubic spline basis terms for age (4 knots, 2 nonlinear degrees of freedom), each unit-SD scaled |
| *s̃*<sub>*p*</sub> | Sex, contrast-coded as male = −0.5, female = +0.5, missing = 0 |
| *h̃*<sub>*p*</sub> | Baseline haemoglobin centred at the sample median (g/dL) |
| *I*<sup>(age)</sup><sub>*p*</sub>,*I*<sup>(hb)</sup><sub>*p*</sub> | Indicators equal to 1 when the covariate is observed; 0 when missing (so missing patients contribute 0 to the covariate sum and receive the population-average sensitivity) |
| *η*<sub>*p*</sub> | Residual inter-individual variability in log-sensitivity not explained by the included covariates; assumed to follow Normal(0,*σ*<sub>*η*</sub>) |

All *β* coefficients act on the log-sensitivity scale, so exp(*β*) gives the multiplicative change in primaquine sensitivity per unit increase in the corresponding covariate. These are distinct from the dose exponent *β* in Eq. 7. These covariates were chosen because each has a plausible biological link to primaquine sensitivity. Age may affect CYP2D6 metaboliser activity and antioxidant capacity, sex may influence red blood cell physiology and drug metabolism (e.g., X-linked G6PD activity), baseline haemoglobin may reflect the substrate abundance available for oxidation and the resistance of erythrocytes to oxidative stress. The functional forms for continuous age and baseline haemoglobin were specified as a flexible restricted cubic spline and linear, respectively. The residual random effect *η_p_* captures remaining between-patient variation in primaquine sensitivity not explained by age, sex, or baseline haemoglobin. This includes, in particular, CYP2D6 activity (which determines how much active metabolite is generated), G6PD activity, and antioxidant reserves. The random effects are centred at zero by construction to represent deviations from the covariate-adjusted population mean *α*_pop_.

#### Study-site calibration offsets

The data come from six clinical trial sites across five studies (Pasaribu et al., 2013; Sutanto et al., 2013; Nelwan et al., 2015; Chu et al., 2019; Taylor et al., 2019. Taylor 2019 contributed two sites: Hanura and Dak O). Although all sites used non-invasive transcutaneous CO-oximetry to measure methaemoglobin, the exact measurement procedures and conditions, device calibration, timing relative to dosing, and other site-level factors, including patient population characteristics (e.g., amount of skin pigmentation) may vary in ways that are currently too complex to model precisely. We account for these systematic site-level differences with multiplicative offsets *δ_s_*:

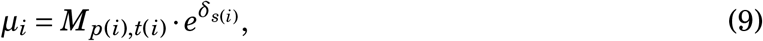

where *δ_s_ ∈* **R** is the offset for site *s*. On the log scale this is an additive shift, i.e., log *µ_i_ =* log *M_p_*_(_*_i_*_),_*_t_*_(_*_i_*_)_ + *δ_s_*_(_*_i_*_)_.

#### Likelihood

Observed methaemoglobin concentrations are assumed to follow approximately a log-normal distribution:

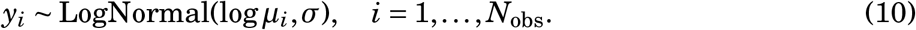

This specification assumes proportional (multiplicative) residual error. The lognormal likelihood was chosen because methaemoglobin measurements are strictly positive, right-skewed, and heteroscedastic, with variance increasing as concentration levels increase. With patient-level random effects *η_p_* now absorbing much of the between-patient variation in primaquine sensitivity, the residual standard deviation *σ* primarily represents within-patient variability that the structural model does not capture, including device measurement noise, day-to-day fluctuations in physiological state, and small-scale variation in dosing or sampling timing.

#### Priors

All priors are specified on the estimation scale. For each parameter, the implied prior median and approximate 95% interval on the biological scale are given in square brackets.

Turnover kinetics:

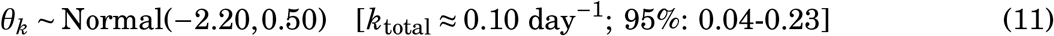

Per-patient baseline methaemoglobin:

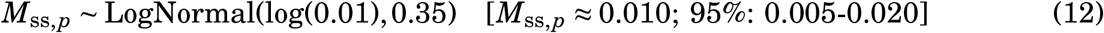

Power-law dose-response:

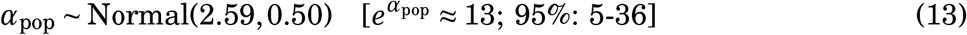

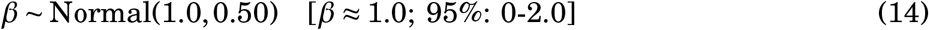

Covariate effects on log-sensitivity

All covariate coefficients share the same weakly informative prior. Because the restricted cubic splines (RCS) bases are unit-SD scaled and the linear covariate terms are expressed in original units (centred years and g dL*^−^*^1^), these priors reflect the expectation that a one-unit change in any covariate shifts sensitivity by at most a few fold:

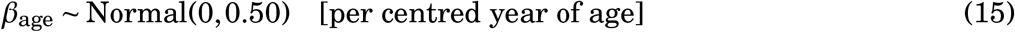

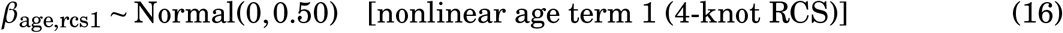

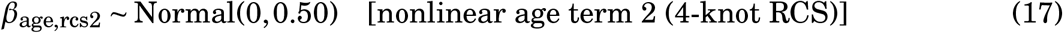

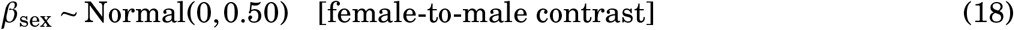

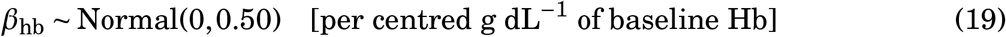

The 95% prior interval for each coefficient on the log scale is [*−*1.0, *+*1.0], corresponding to a sensitivity multiplier range of [0.37*×*, 2.72*×*] per unit covariate change.

Residual inter-individual variability:

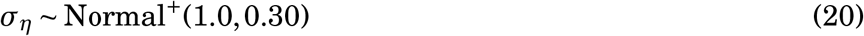

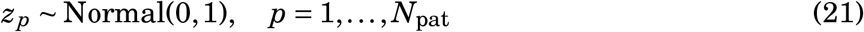

where *η_p_ = z_p_ · σ_η_*. A prior centred at *σ_η_ =* 1 on the log scale allows for wide inter-individual variation in sensitivity (a multiplicative range of roughly [0.14*×*, 7.4*×*] at *±*2 standard deviations), reflecting the large spread expected from residual sources such as CYP2D6 variability that the included covariates do not fully explain.

Metabolic delay:

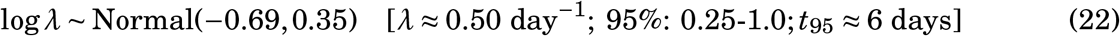

Observation model and site offsets:

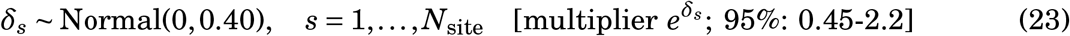

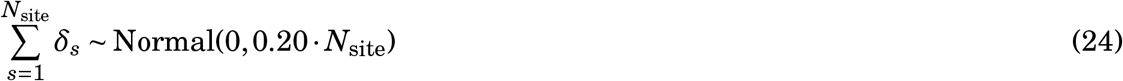

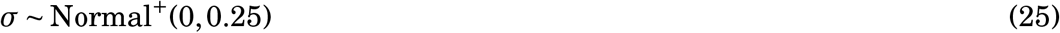

where Normal*^+^* denotes a half-normal distribution (truncated to positive values).

### Implementation

For sampling, parameters constrained on the biological scale were reparameterised onto the unconstrained real line. The turnover rate *k*_total_ (Eq. 4) and the metabolic activation delay rate *λ* (Eq. 6) were obtained from the unconstrained parameters *θ_k_* and log *λ* as

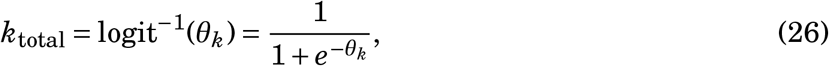

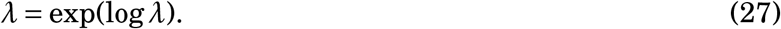

The drug-free steady-state fractions *M*_ss,_*_p_* were constrained to (0, 1), which Stan handles internally via a logit transformation. The model was fitted using Hamiltonian Monte Carlo via Stan (Carpenter et al., 2017), called from R using RStan (Guo et al., 2020). Four independent chains were run with 4,000 iterations each (2,000 warm-up, 2,000 sampling), yielding 8,000 post-warmup draws. Posterior summaries comprised the median and 95% credible interval (2.5^th^ and 97.5^th^ percentiles) for each parameter. Convergence was assessed by the split-*R̂* statistic (*R̂* < 1.01 for all parameters), effective sample sizes, visual inspection of trace, density, and residual plots, as well as, visual predictive checks. Prior and posterior distributions were compared visually for the key population parameters. Individual-level 80% predictive intervals (10^th^ and 90^th^ percentiles) were computed to quantify inter-individual variation in model predictions.

### Surrogacy analyses

We extracted individual observed and model-predicted methaemoglobin concentrations using four different metrics: day 7 observed (C_day 7, empirical_), day 7 predicted (C_day 7, predicted_), peak (maximum) predicted (C_max, predicted_), and area under the curve from day 0 to day 28 (AUC_0_*_−_*_28, predicted_). We then quantified the added prognostic value of each exposure summary metric (log_2_ transformed)-over and above primaquine dose and other key covariates (age, sex, log baseline parasite density, study site)-for the day 120 rate of vivax recurrence using multivariable Cox proportional hazards regression. The hazard ratio estimated from this model directly informs the added prognostic value of methaemoglobin measurements as within-trial, across-arm surrogate biomarkers of primaquine anti-hypnozoite activity. This is useful for providing complementary biomechanistic explanation of why a drug or regimen works or does not. We also discuss other conceptually related but distinct purposes of endpoint surrogacy: individual-level and across-trial surrogacy. In our context, the former is meant to predict an individual’s prognosis of the clinical endpoint based on the putative surrogate endpoint (e.g., to be used in clinical management), whereas the latter is meant to estimate study-specific relative drug efficacy based on the drug effect on the putative surrogate endpoint (Korn and Freidlin, 2018; Buyse et al., 2000). The most useful surrogate endpoint is arguably one that is informative for all three types of surrogacy, but it need not be (Korn and Freidlin, 2018). Each of the three types requires different methods, assumptions, and validity for interpretation before use in its appropriate context. While this paper is particularly suited for evaluating within-trial surrogacy, the other types of surrogacy are also discussed.

## Additional information

### Acknowledgements

We thank the patient volunteers, healthcare workers, and research staff who contributed to the individual studies. We thank the WWARN team for technical and administrative support. We remember Nicholas J. White, whose important contributions helped shape the idea of methaemoglobinaemia as a surrogate marker of primaquine efficacy, and who sadly passed away before this work was completed. IF is supported by the Nuffield Department of Medicine Tropical Network Fund. RNP, JAS and KT are supported by Australian National Health and Medical Research Council (NHMRC) Investigator Grants 2008501, 2042554, and 2033264, respectively. JAW is a Sir Henry Dale Fellow funded by the Wellcome Trust (223253/Z/21/Z). RJC is supported by the Royal Australasian College of Physicians (RACP) Cottrell Research Establishment Fellowship from the RACP Foundation and Dr Jack Dinham Cottrell. CSC is supported by the Wellcome Trust (993956). FN’s ORCID is http://orcid.org/0000-0002-7951-0745. This research was funded in whole, or in part, by the Wellcome Trust [Grant number 315982/Z/24/Z]. For the purpose of open access, the author has applied a CC BY public copyright licence to any Author Accepted Manuscript version arising from this submission. MR is supported by Australian NHMRC CRE Grant 2024622 (Australian Centre of Research Excellence for Malaria Elimination) and Synergy Grant 2018654. For open access, the authors have applied a CC BY public copyright licence to any Author Accepted Manuscript arising from this submission. The funders had no role in study design, data collection or analysis, manuscript preparation, or the decision to publish. During the preparation of this work, the author(s) used AI language models to assist with spell-checking and code review for errors. After using these tools, the author(s) reviewed and edited the content as needed and take(s) full responsibility for the content of the published article.

## Author contributions

IF, JAW, RNP, JKB, and RJC conceived the study, analysed and interpreted the data, and drafted the manuscript. IF, RJC and JAW accessed and verified the data. JAW, RJC, RNP, JKB, JAS, MR, and RM provided technical support. APP, CSC, FN, IS, KT, NPJD, NHC, WRJT, RNP, and JKB conceived and undertook the individual studies and enrolled the patients. All authors revised the manuscript and were responsible for the decision to submit it for publication.

## Data availability

Pseudo-anonymised participant data used in this analysis are available through the Infectious Diseases Data Observatory (IDDO) website (https://www.iddo.org). Data access requests will be reviewed according to IDDO procedures to protect the interests of participants and researchers, in accordance with the terms of ethics approval and principles of equitable data sharing. IDDO is registered with the Registry of Research Data Repositories (https://www.re3data.org/). Code for data analysis is available at https://github.com/ihsanfadil/methb-metrics.

## Data Availability

Pseudo-anonymised participant data used in this analysis are available through the Infectious Diseases Data Observatory (IDDO) website (https://www.iddo.org). Data access requests will be reviewed according to IDDO procedures to protect the interests of participants and researchers, in accordance with the terms of ethics approval and principles of equitable data sharing. IDDO is registered with the Registry of Research Data Repositories (https://www.re3data.org/).

## Appendix 1

**Appendix 1—figure A1.**
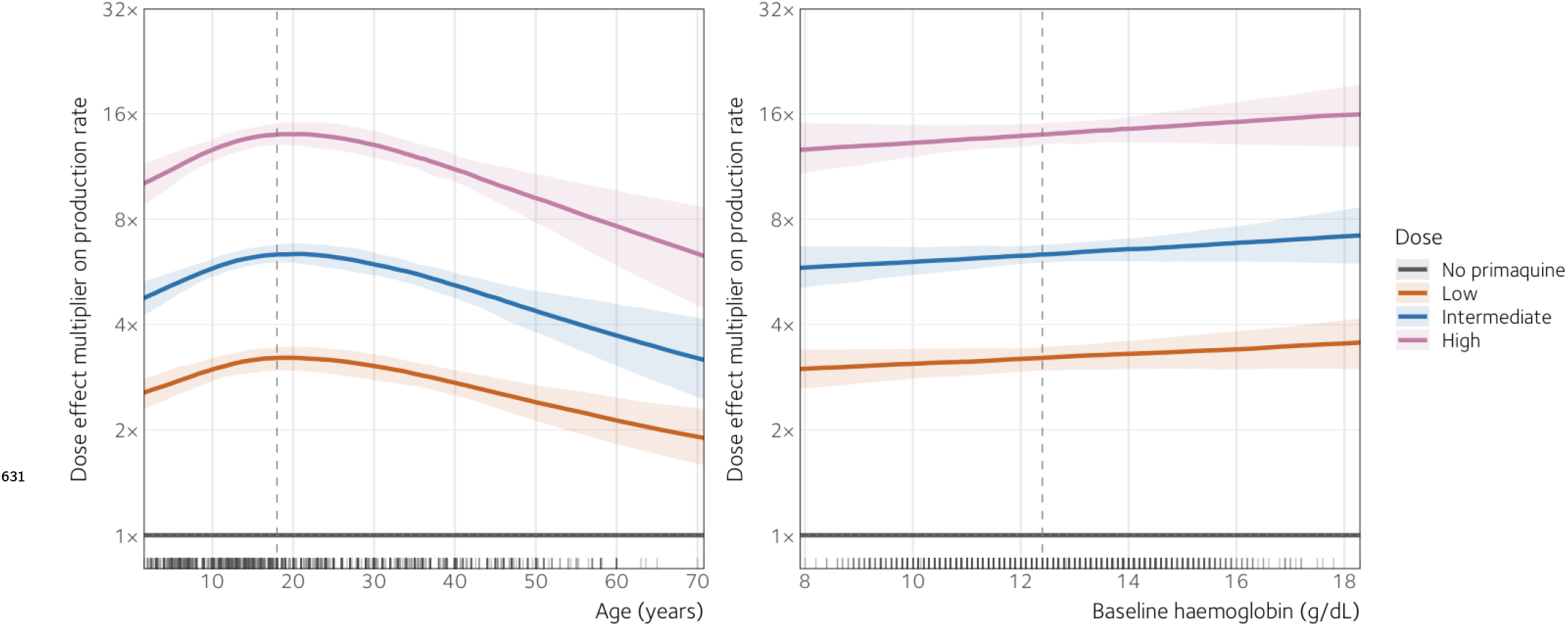
Age and baseline haemoglobin as determinants of the dose-dependent stimulation of methaemoglobin production Posterior median (solid line) and 95% credible interval (shaded band) of the dose effect multiplier on the methaemoglobin production rate, shown as a function of age (left) and baseline haemoglobin (right), at four representative daily primaquine doses. The multiplier represents the fold increase in the production rate relative to the drug-free baseline (1*×*). Estimates were derived from the fitted model, with all other covariates held at their reference values. The dashed vertical line indicates the sample median of each covariate. Tick marks along the horizontal axis display the distribution of observed values. Daily primaquine dose groups (mg/kg/day) are defined as: no primaquine, 0; low, 0 *< d <* 0.375; intermediate, 0.375 *≤ d <* 0.75; and high, *d ≥* 0.75, where *d* is the daily dose.

**Appendix 1—figure A2.**
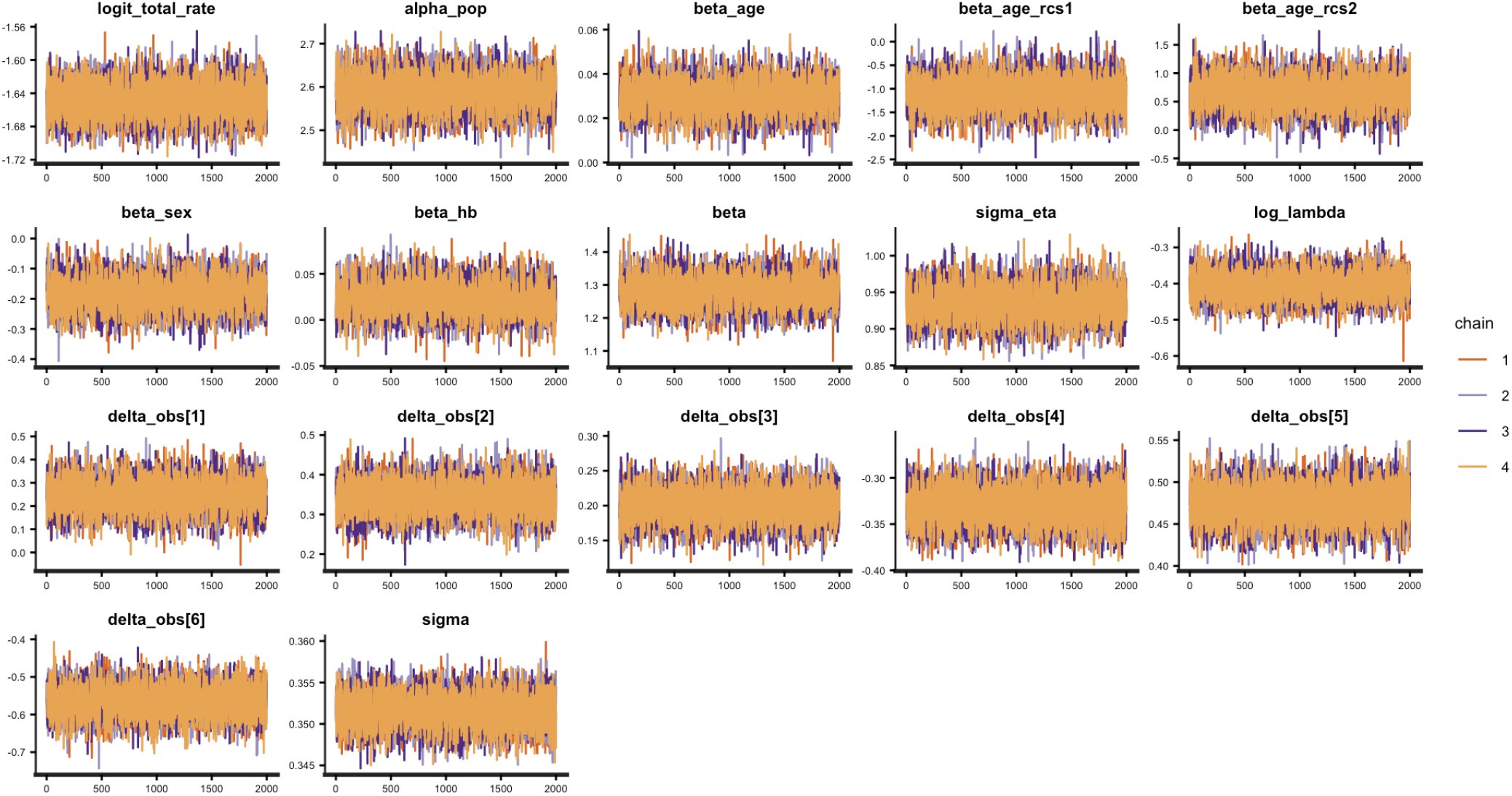
Caterpillar plot to assess convergence and mixing across chains. Assessment of Markov chain Monte Carlo convergence and mixing. Caterpillar plots display posterior parameter estimates and credible intervals across independent chains to evaluate model convergence (*R <* 1.01). Parameters are labelled by their names in the model code; full definitions are given in the Methods. In particular, beta is the dose exponent *β* of the power-law dose-response (Eq. 7), distinct from the covariate coefficients beta_age, beta_sex and beta_hb (Eq. 8); delta_obs are the study-site calibration offsets *δ*_*s*_ (Eq. 9), where *e^δs^* is the multiplicative measurement bias at site *s*; logit_total_rate is *θ*_*k*_, with *k*_total_ *=* logit^−1^(*θ*_*k*_); and log_lambda is log *λ*.

**Appendix 1—figure A3.**
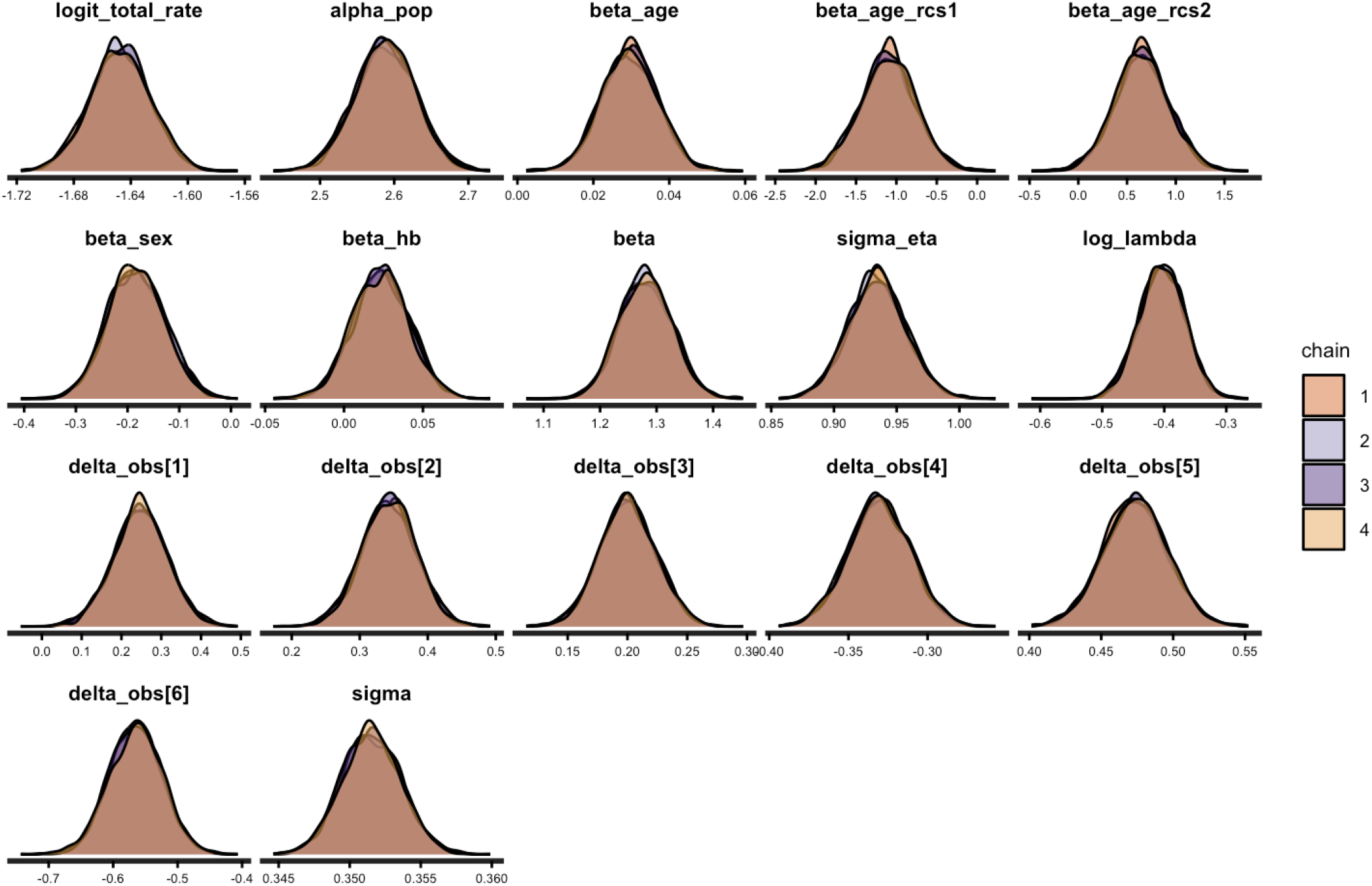
Key population-level posterior distributions across chains Marginal posterior distributions for population-level parameters across four independent chains. Overlapping distributions across chains indicate successful convergence and adequate mixing. Parameters are labelled by their names in the model code; full definitions are given in the Methods. In particular, beta is the dose exponent *β* of the power-law dose-response (Eq. 7), distinct from the covariate coefficients beta_age, beta_sex and beta_hb (Eq. 8); delta_obs are the study-site calibration offsets *δ*_s_ (Eq. 9), where *e^δs^* is the multiplicative measurement bias at site *s*; logit_total_rate is *θ*_k_, with *k*total *=* logit*^−^*^1^(*θk* ); and log_lambda is log *λ*.

**Appendix 1—figure A4.**
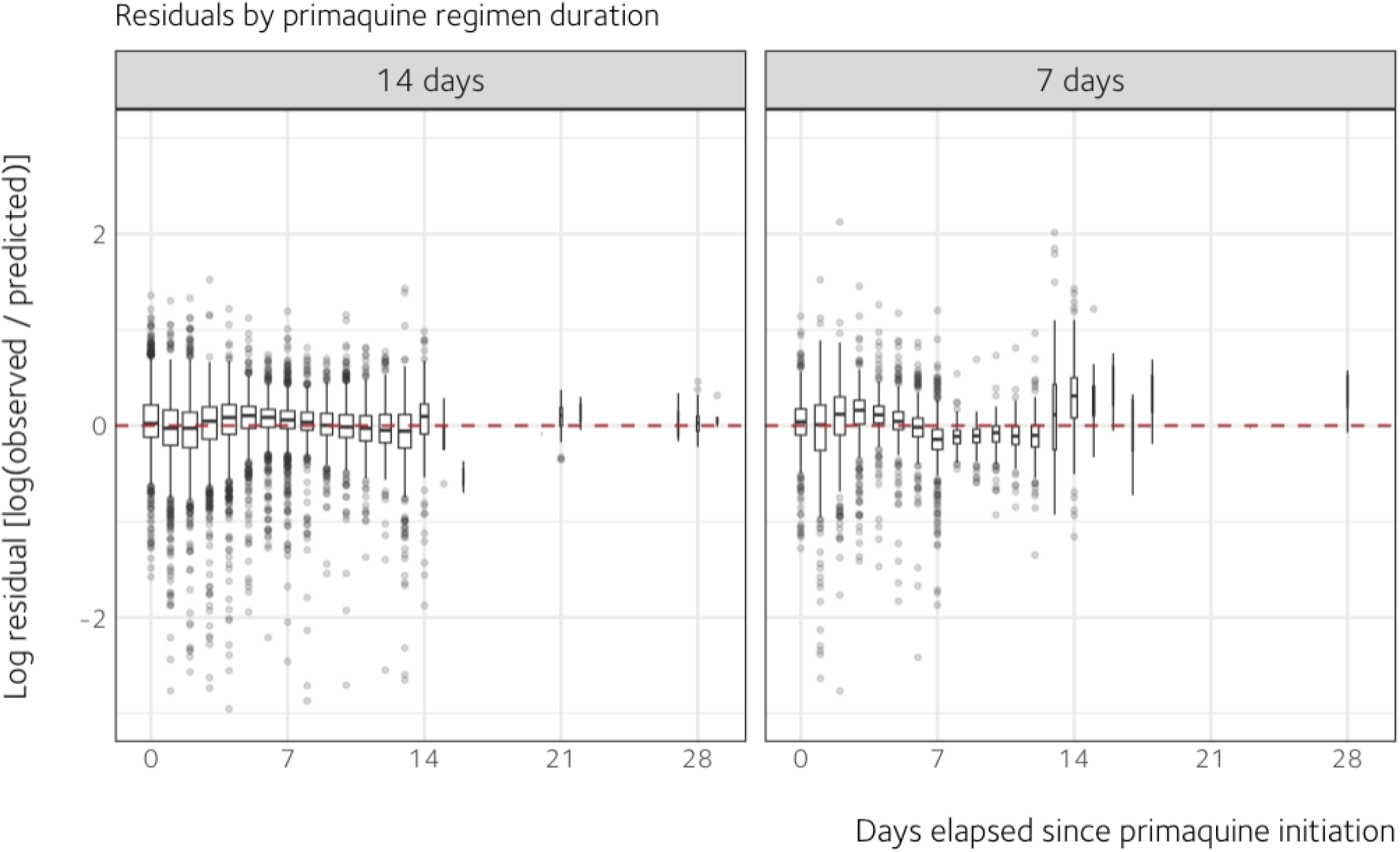
Model residuals by primaquine regimen Model residuals by primaquine regimen duration (14 and 7 days), plotted against days since treatment initiation. Box plots show the distribution of residuals at each time point; the dashed red line at zero indicates perfect model prediction. Residuals centred near zero with no substantial systematic trend suggest adequate model fit.

**Appendix 1—figure A5.**
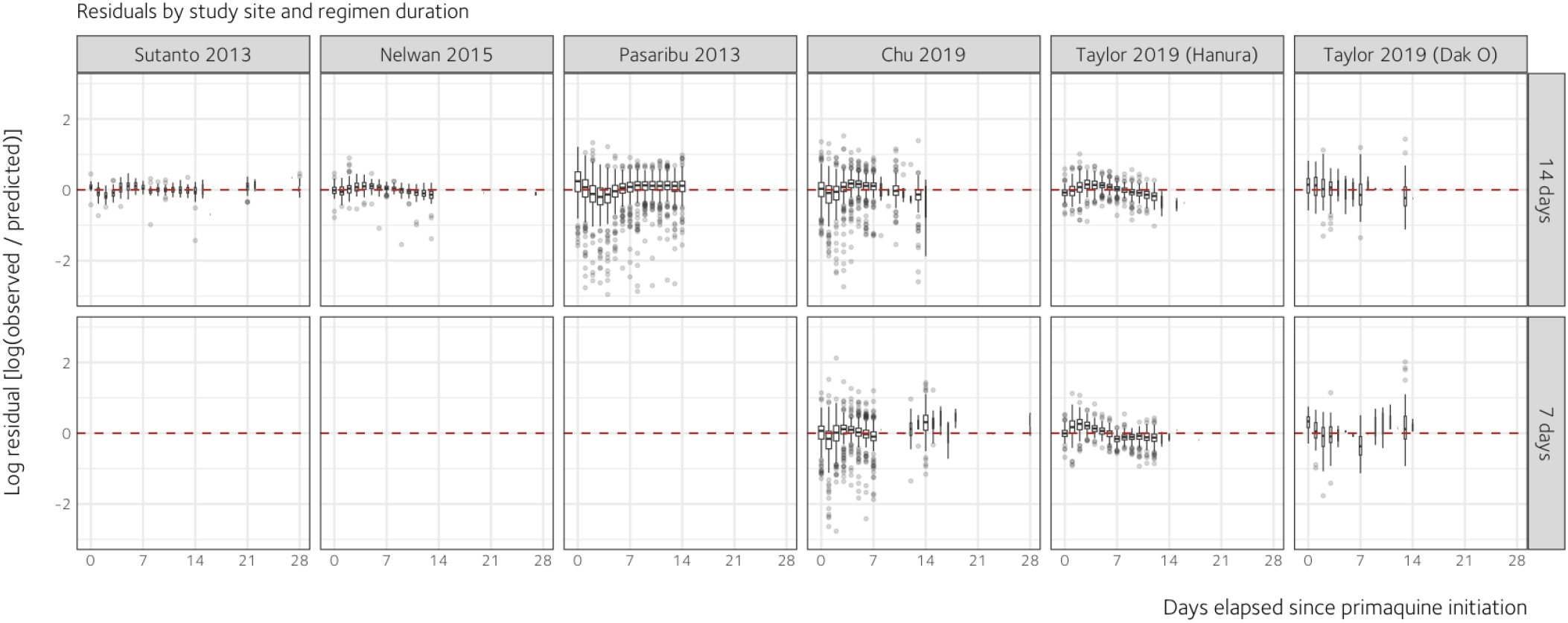
Model residuals by primaquine regimen and study site Model residuals by study site and primaquine regimen duration (14 and 7 days), plotted against days since treatment initiation. Box plots show the distribution of residuals at each time point; the dashed red line at zero indicates perfect model prediction. Residuals centred near zero with no substantial systematic trend suggest adequate model fit.

**Appendix 1—figure A6.**
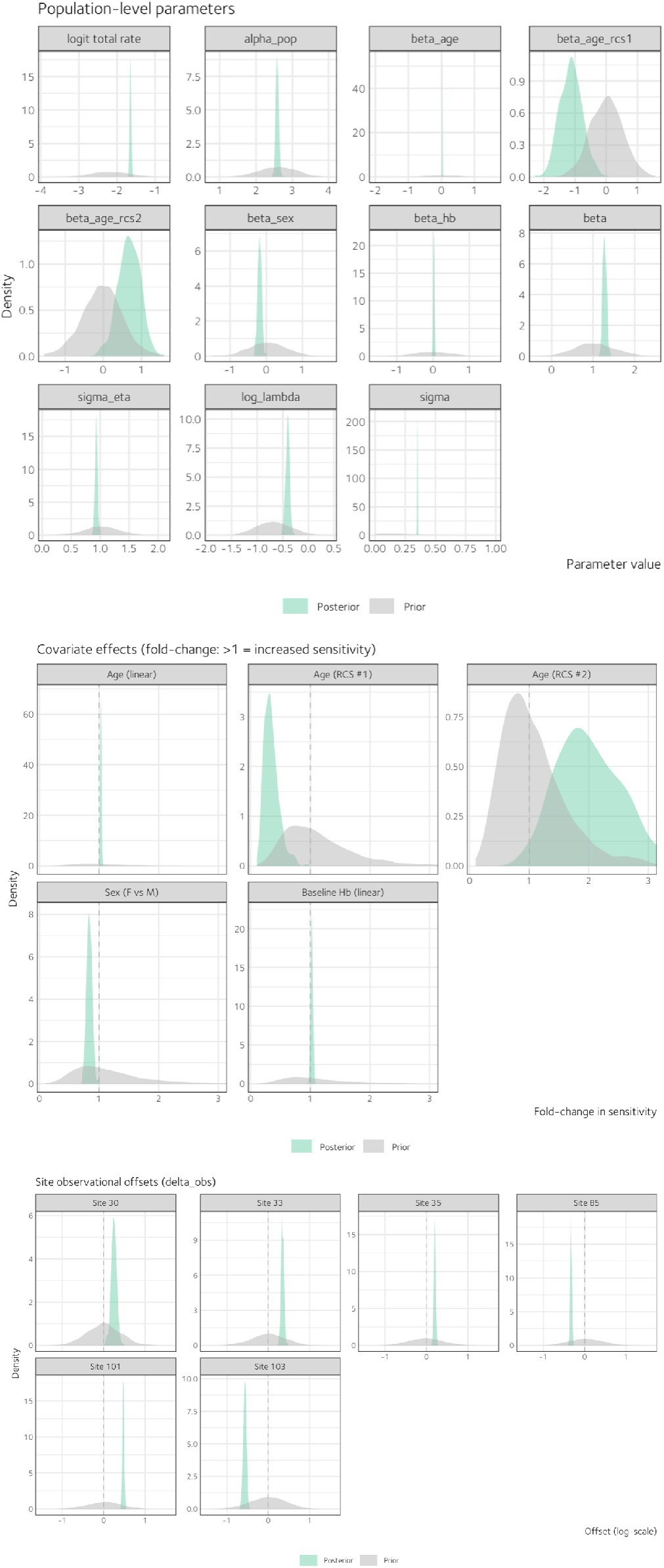
Posterior distributions showing substantial updating from prior specifications Population-level parameters, covariate effects, and six-dimensional random effects estimates from the population within-host model. Green and grey distributions represent posterior and prior densities, respectively. The substantial displacement between posterior and prior distributions indicates that calibration data informatively updated prior specifications for most parameters, supporting robust model estimation.

**Appendix 1—figure A7.**
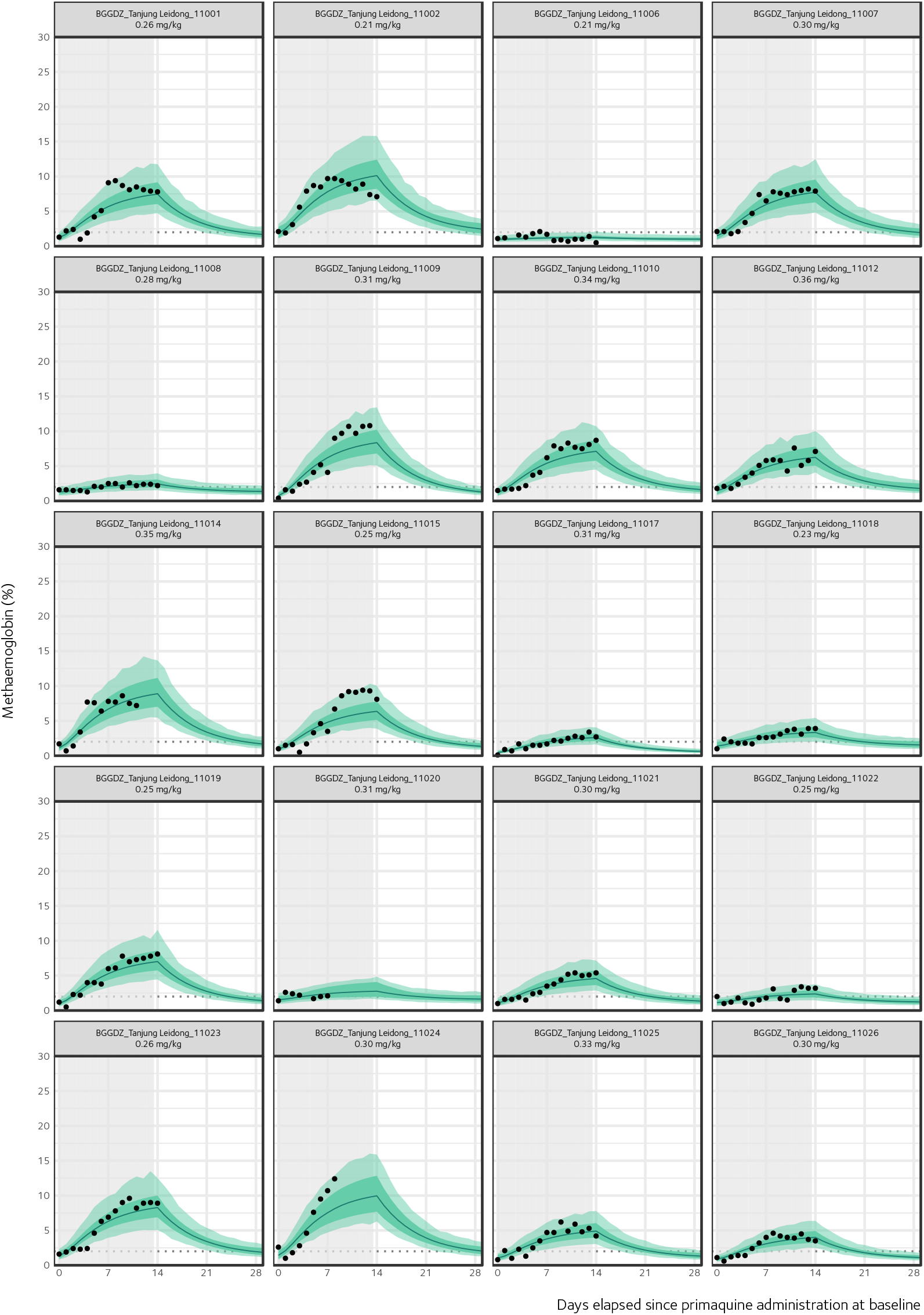
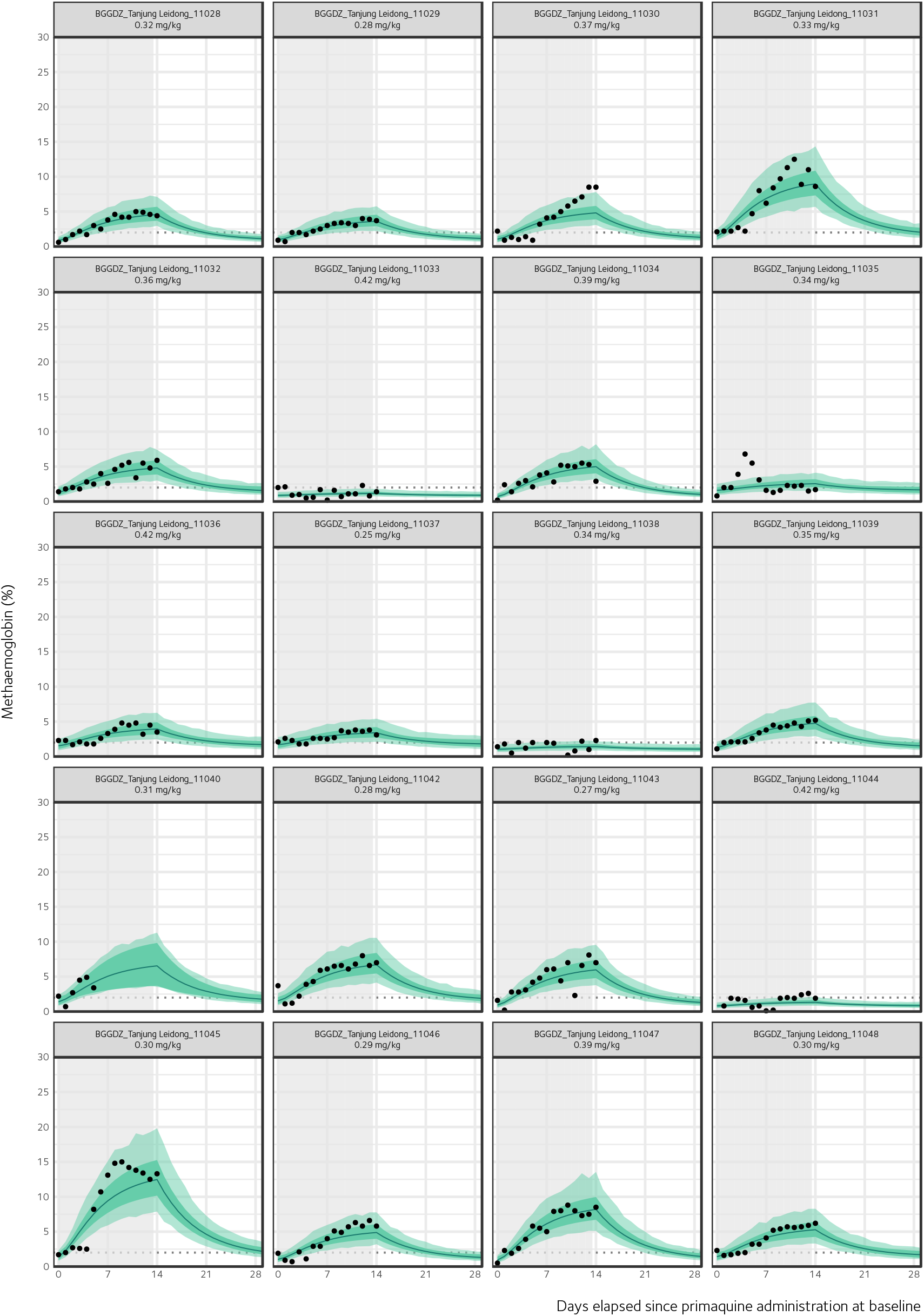
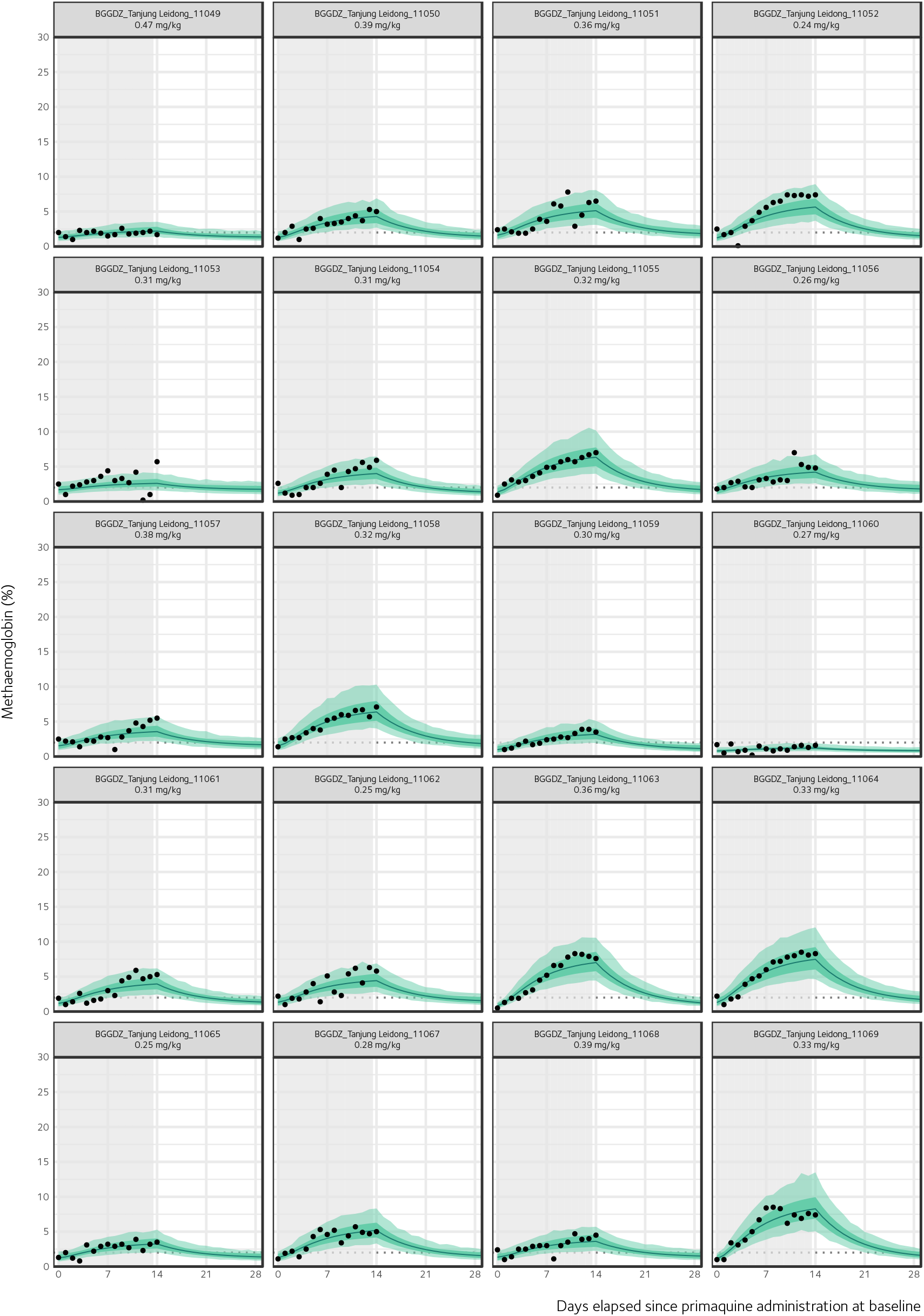
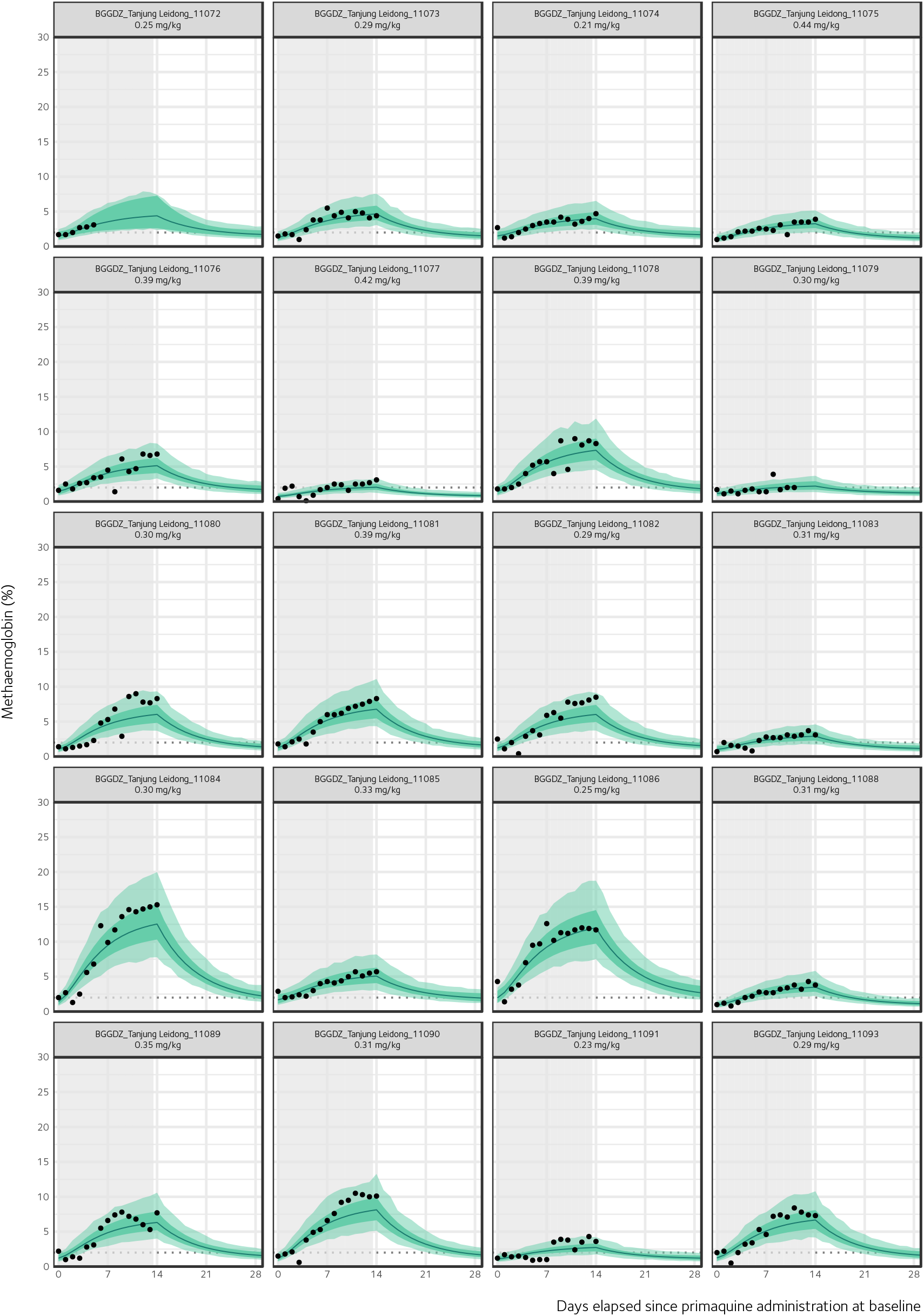
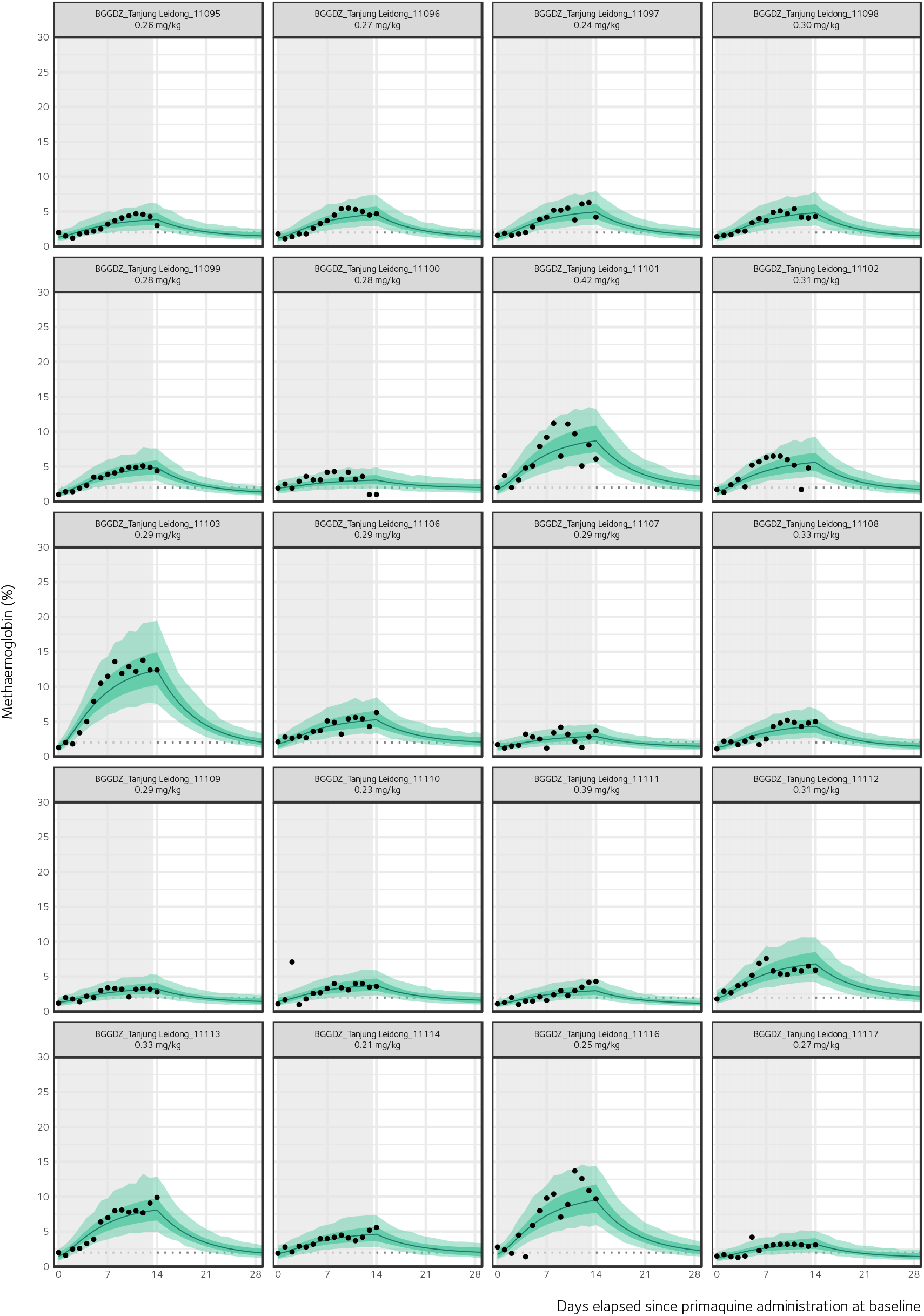
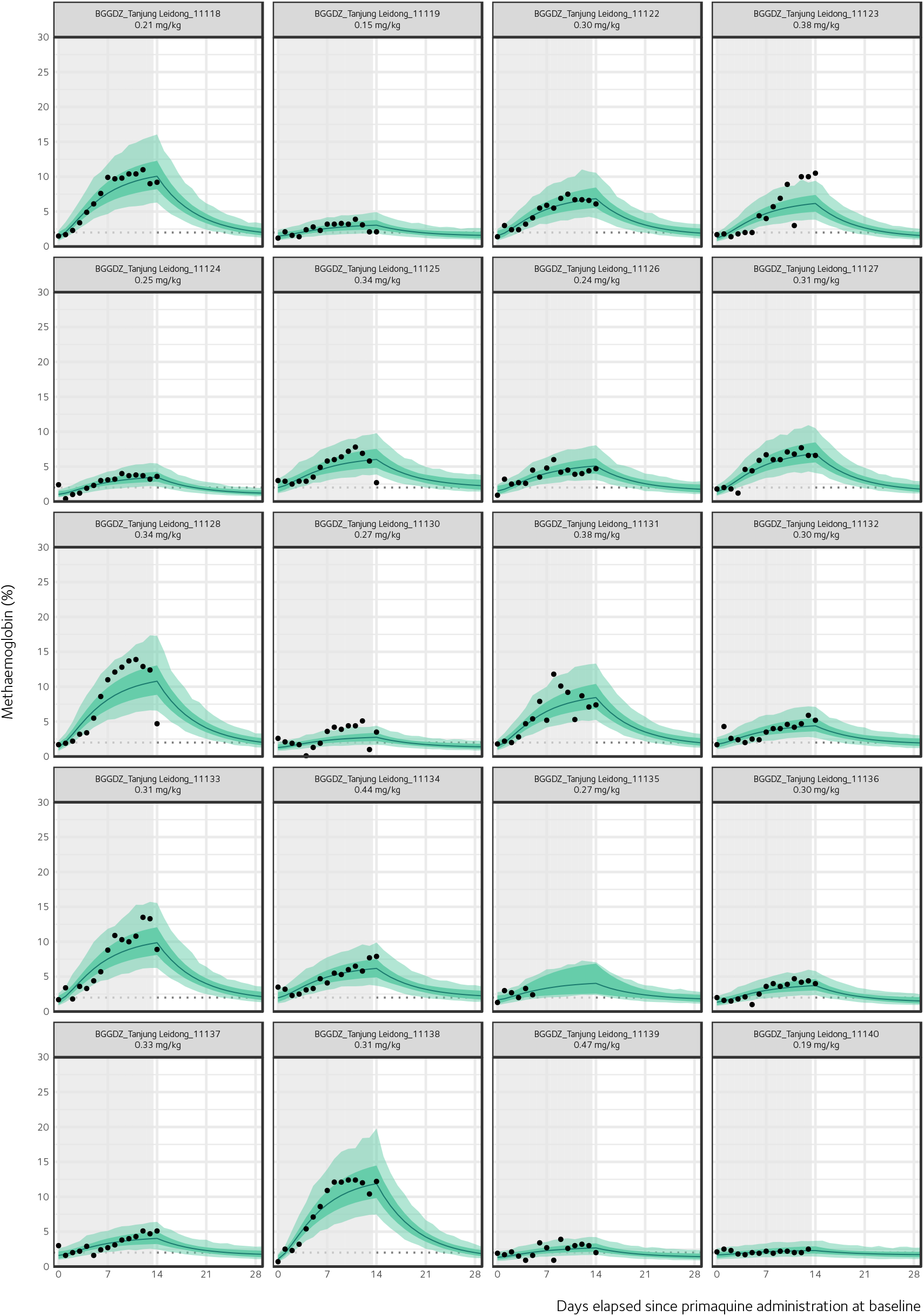
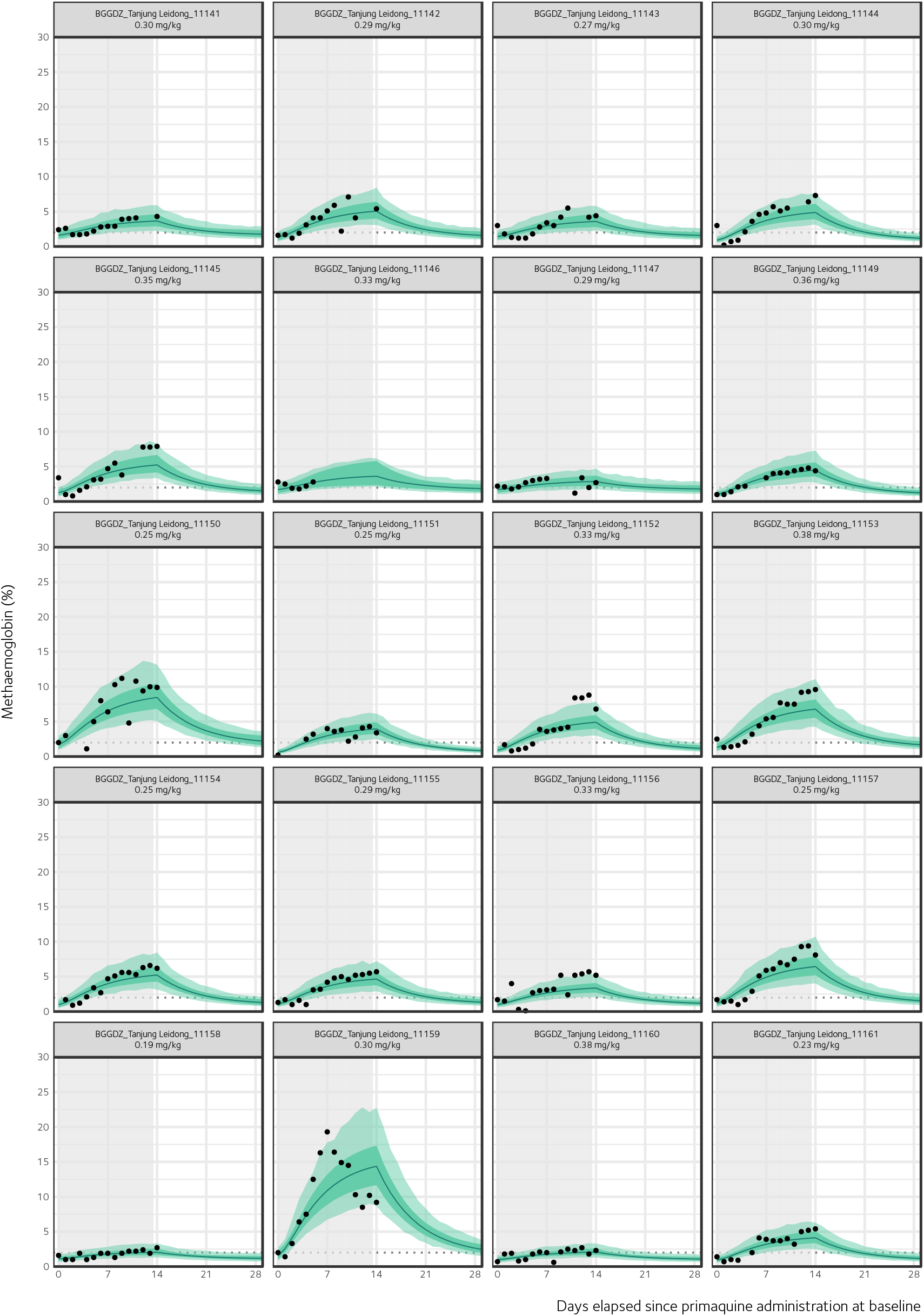
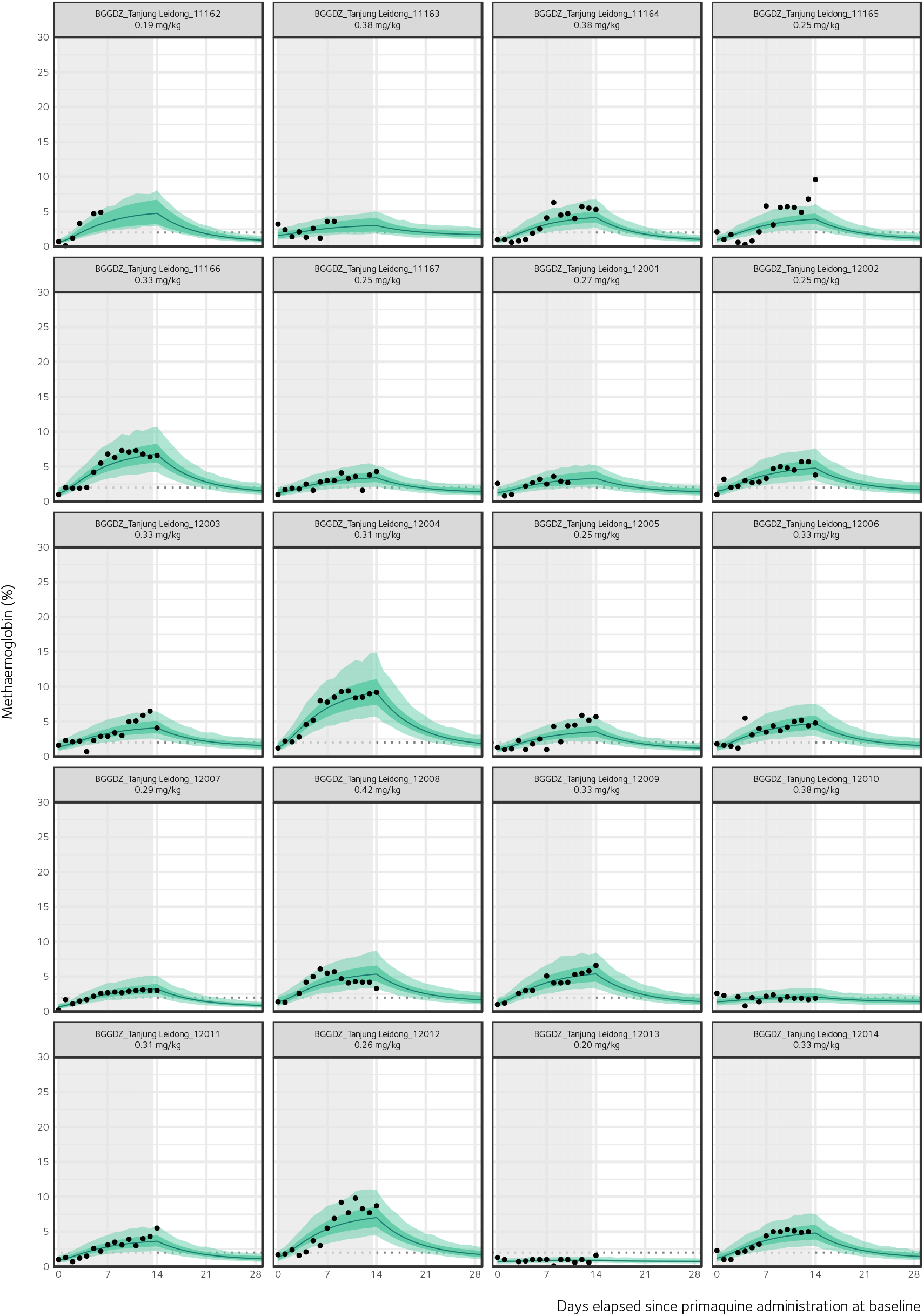
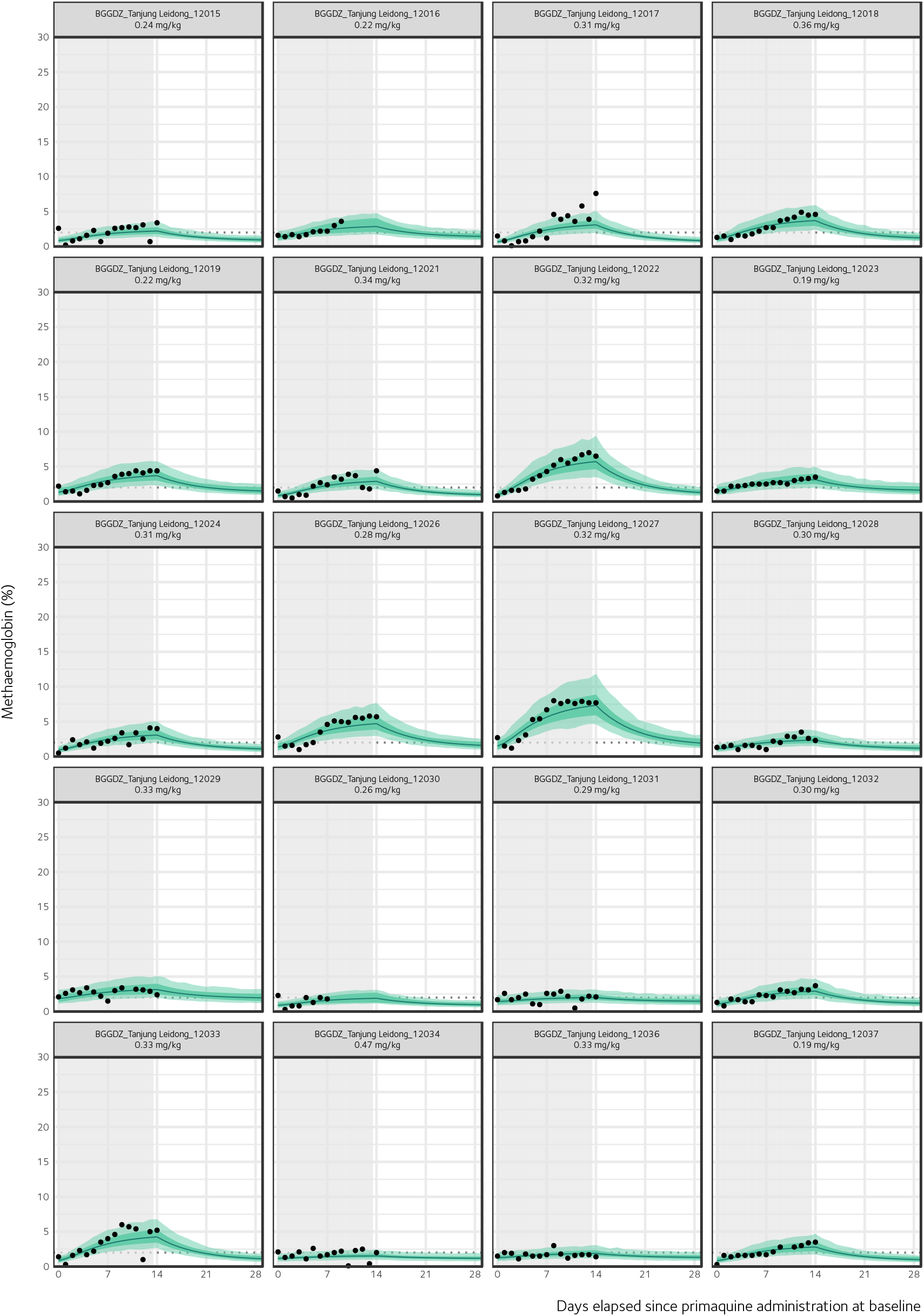
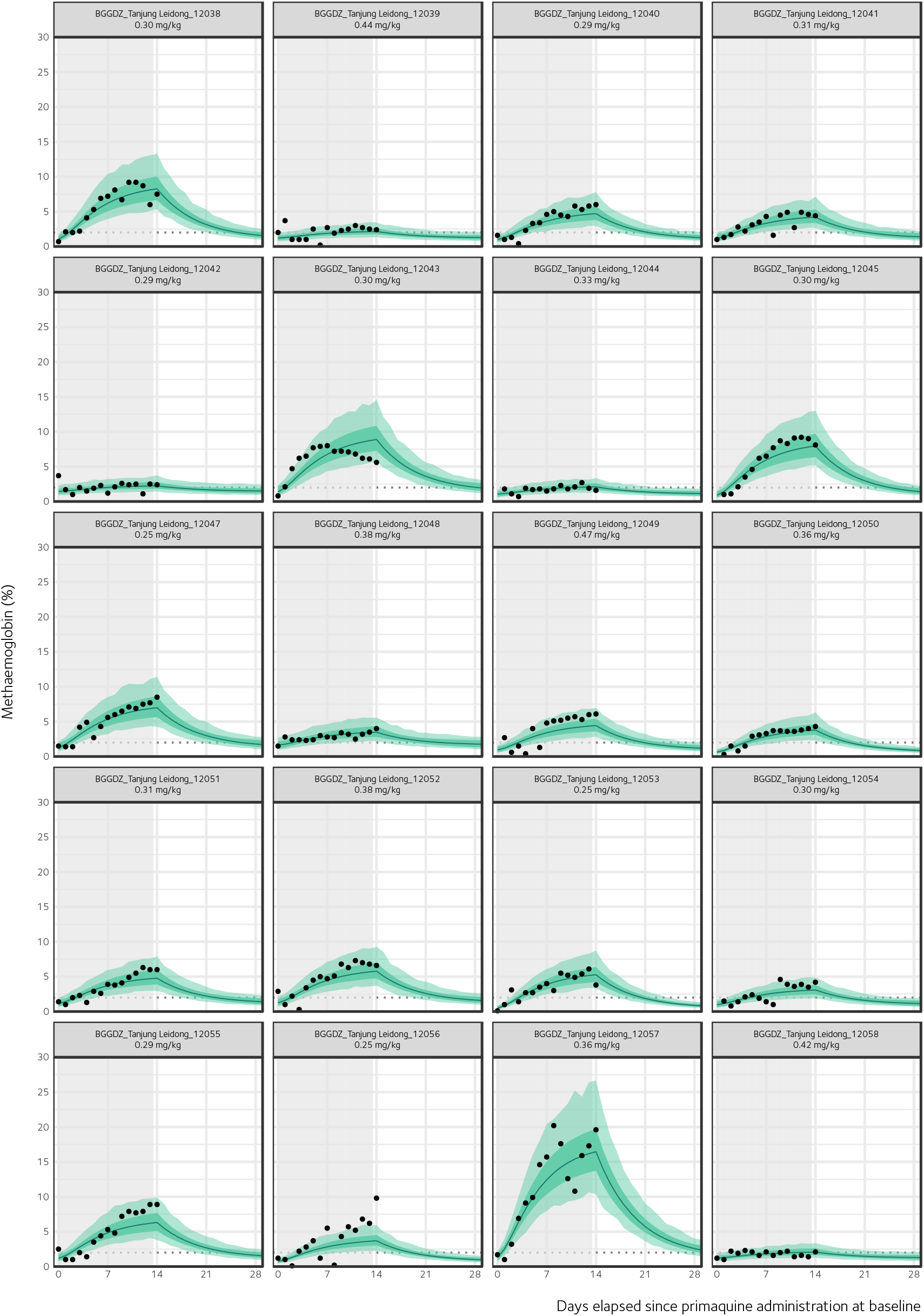
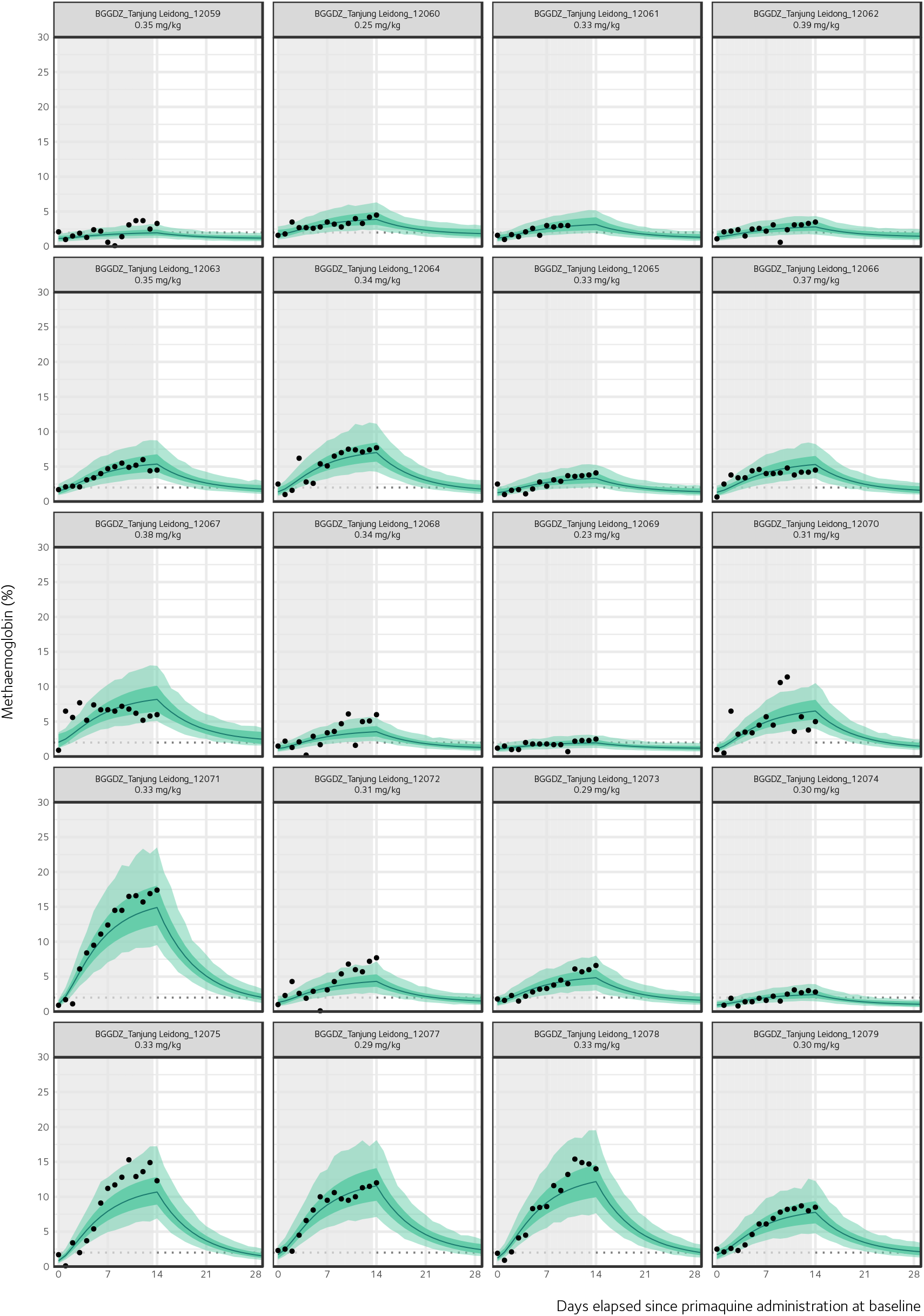
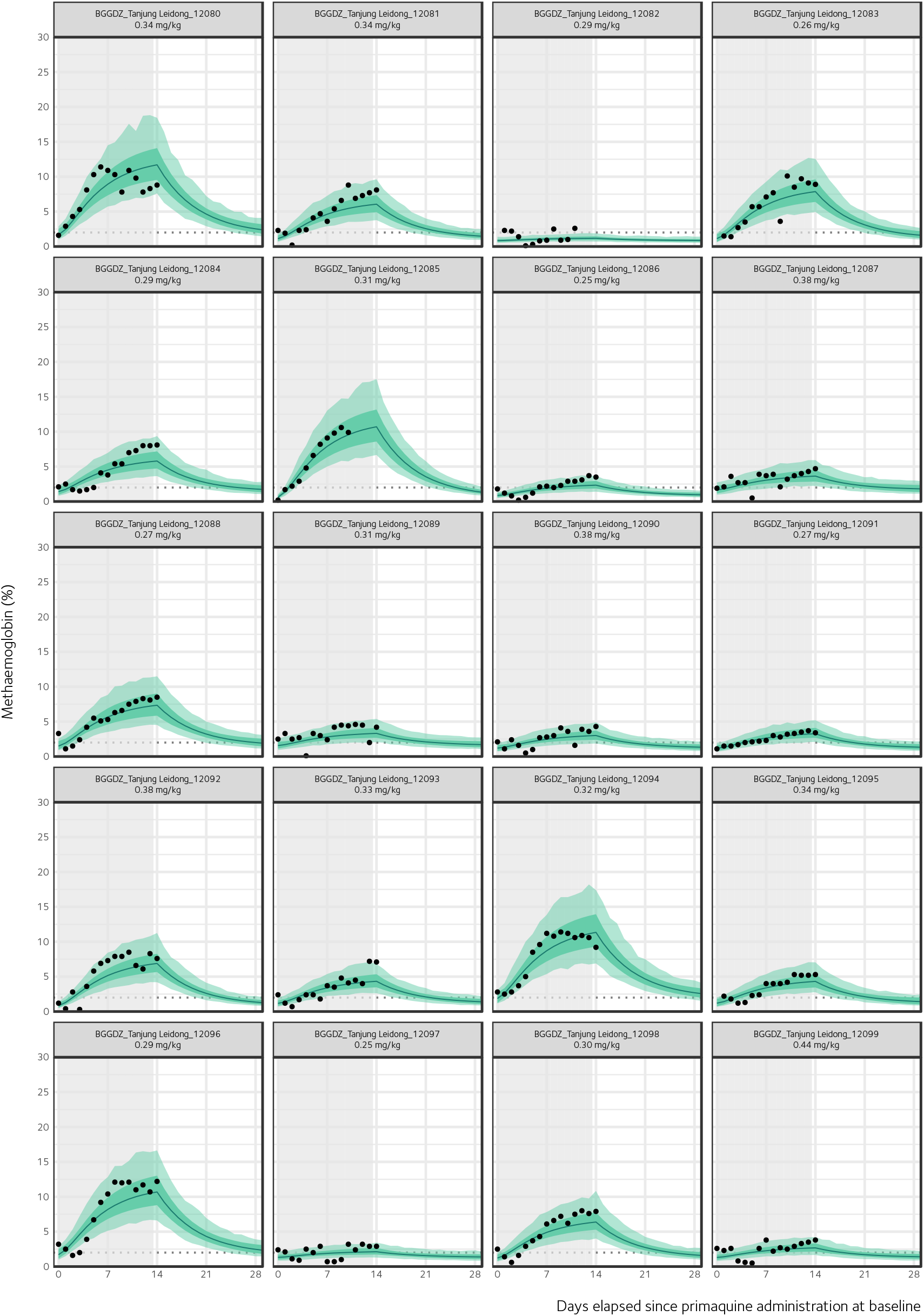
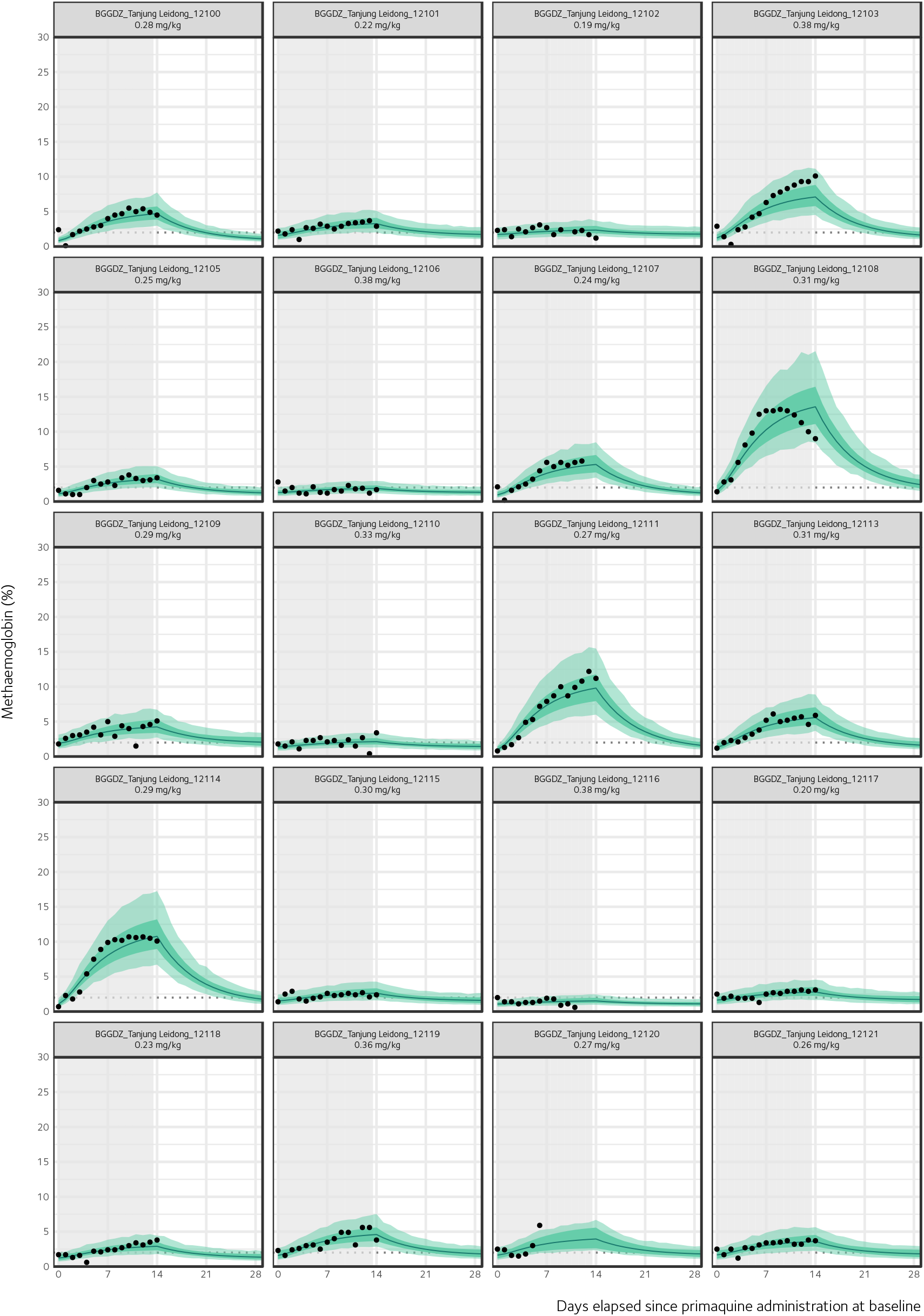
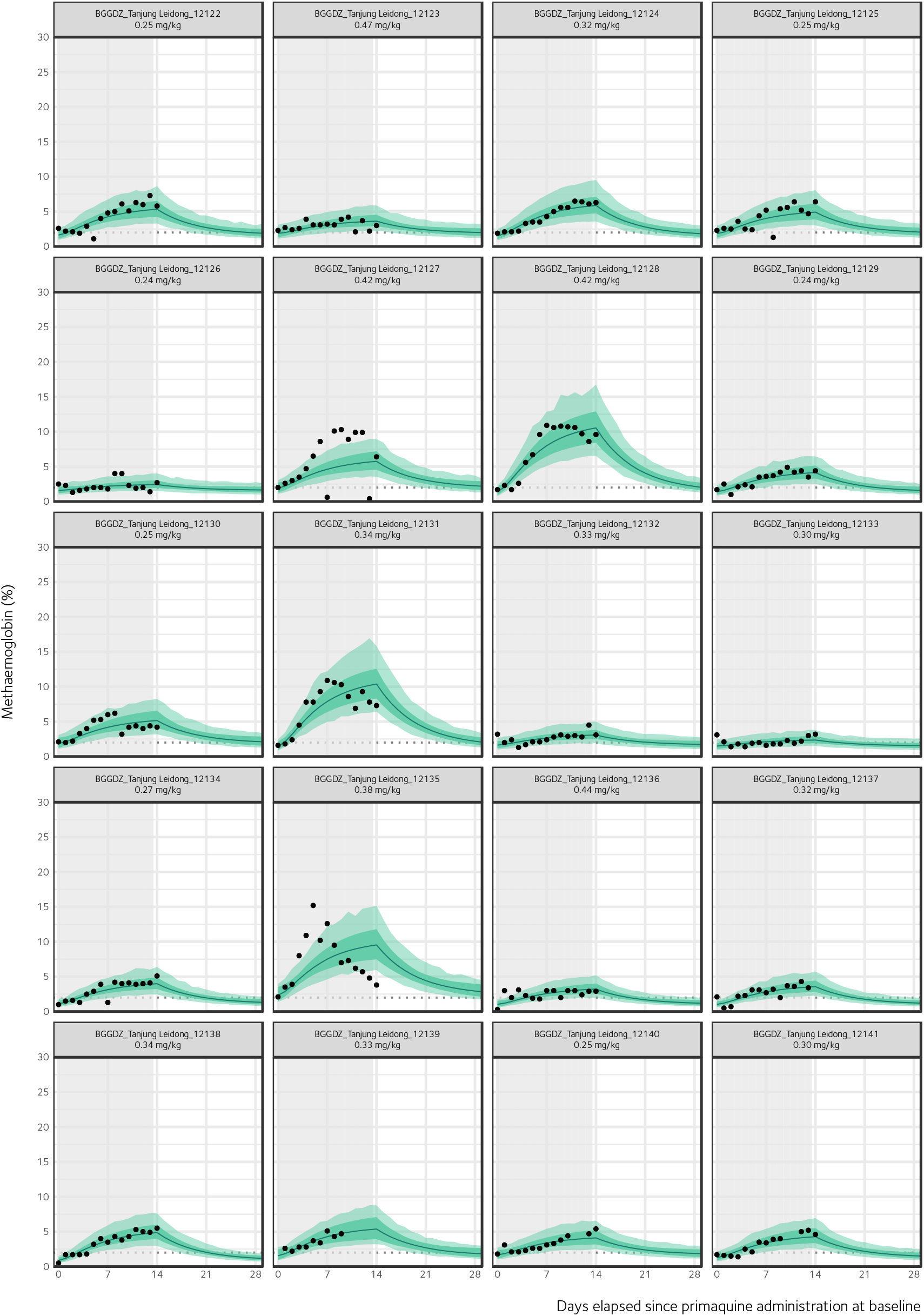
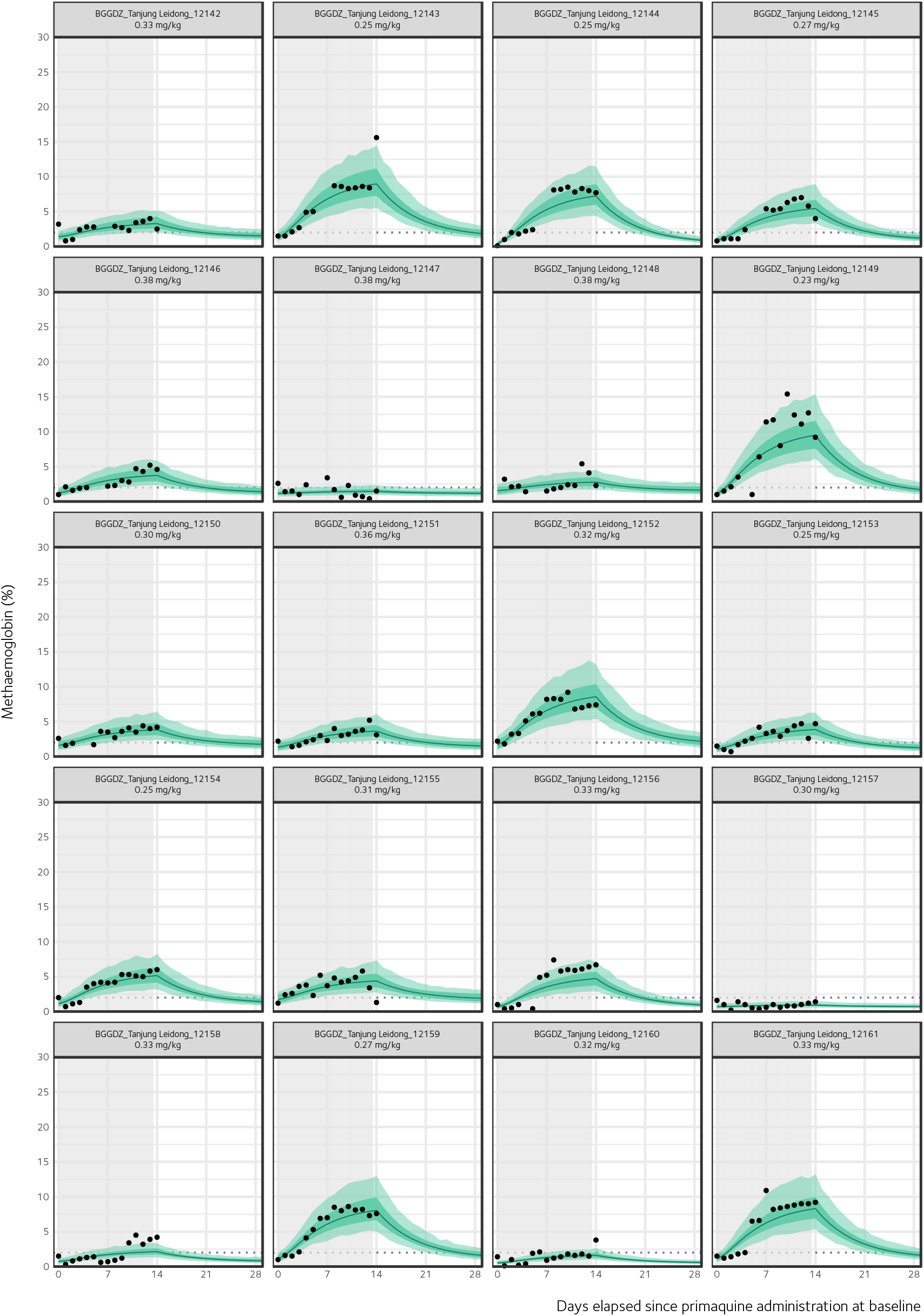
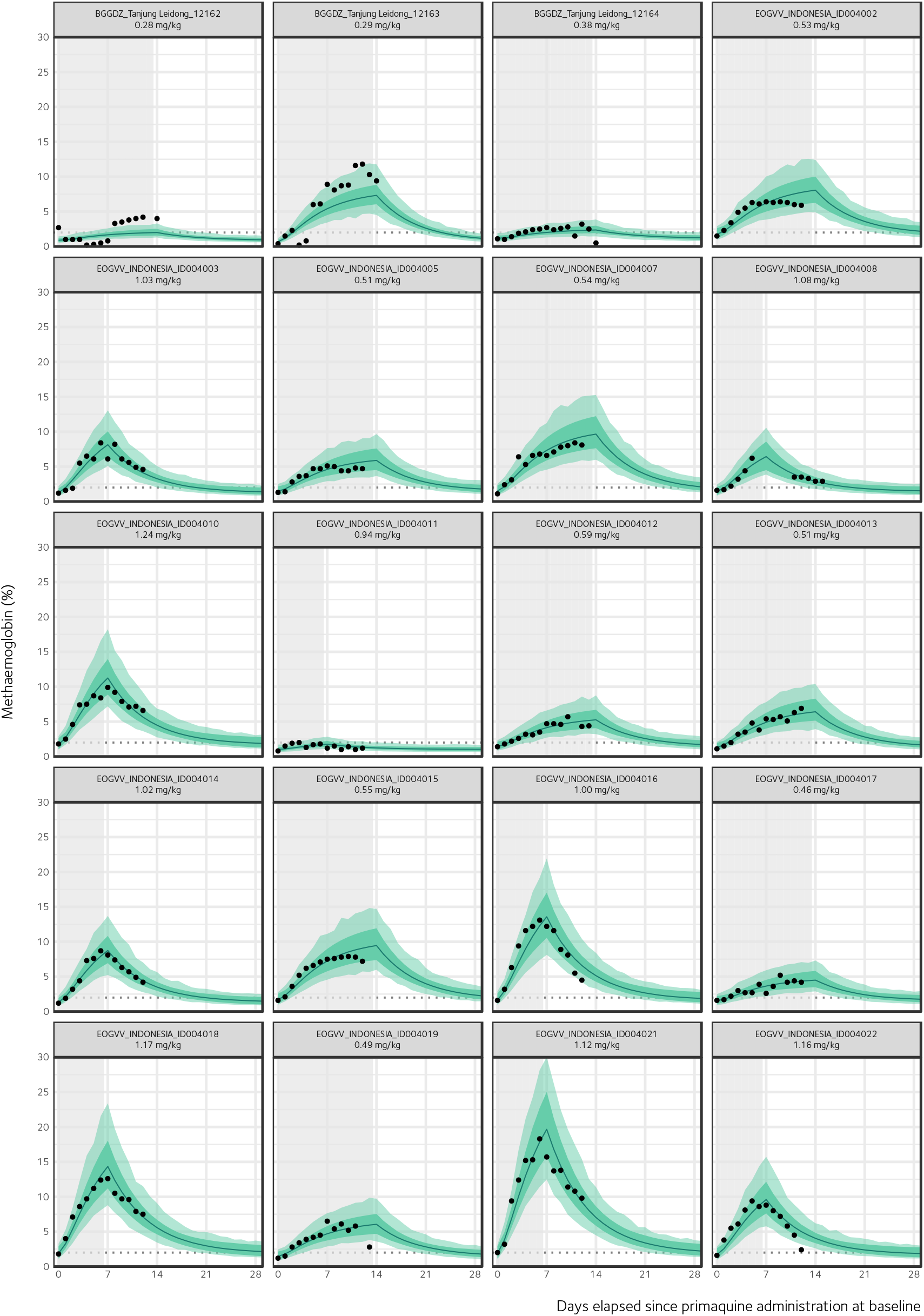
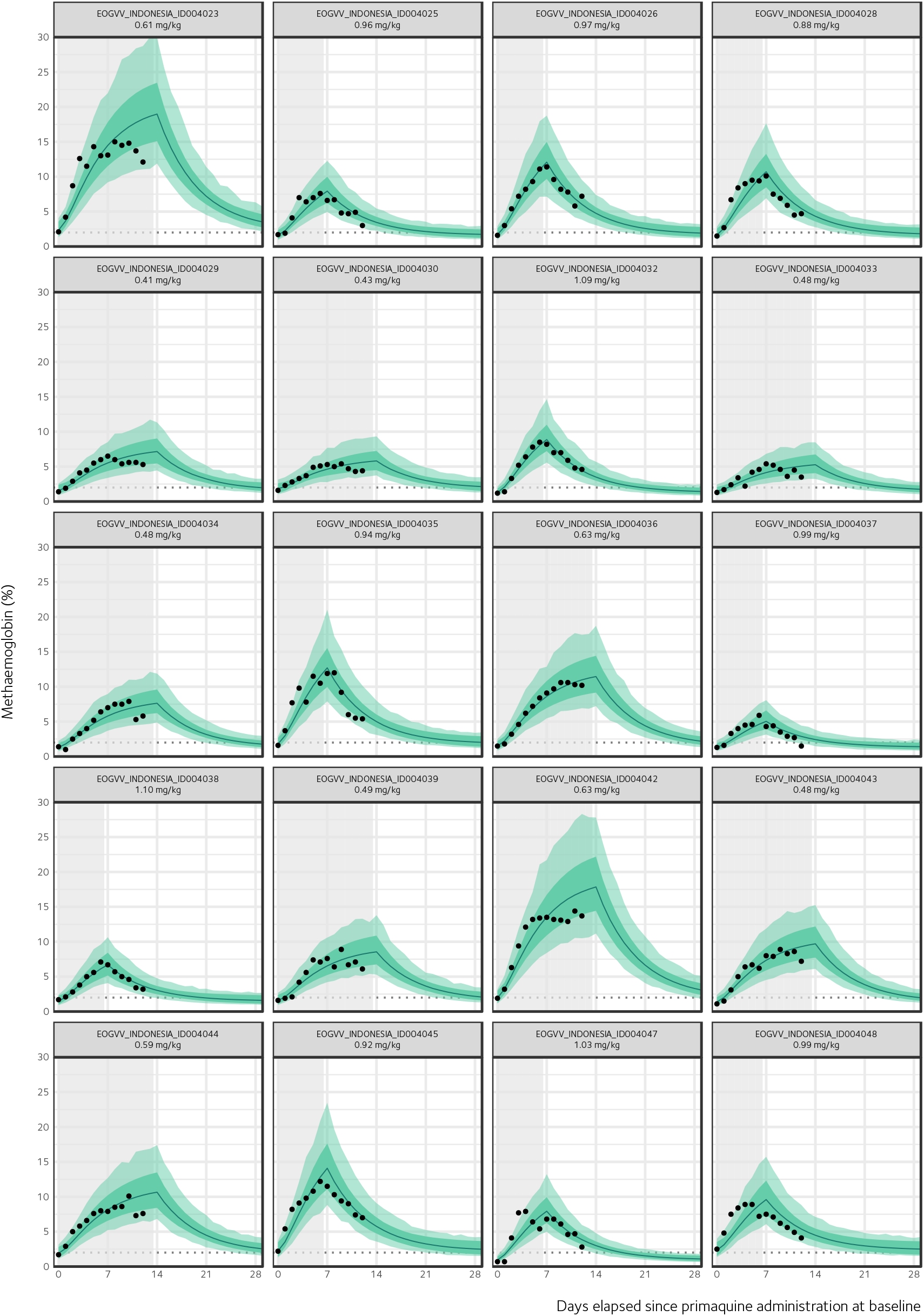
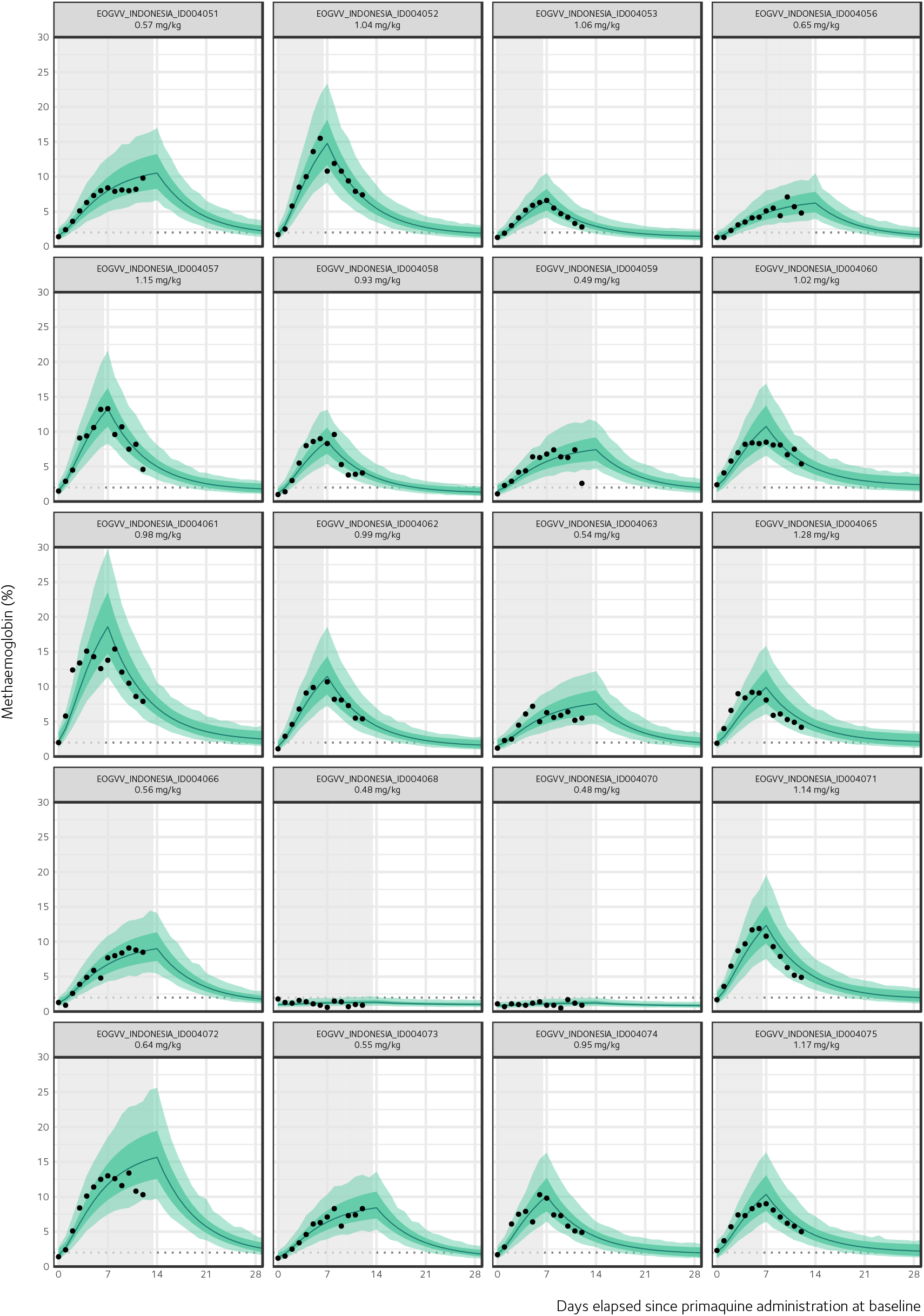
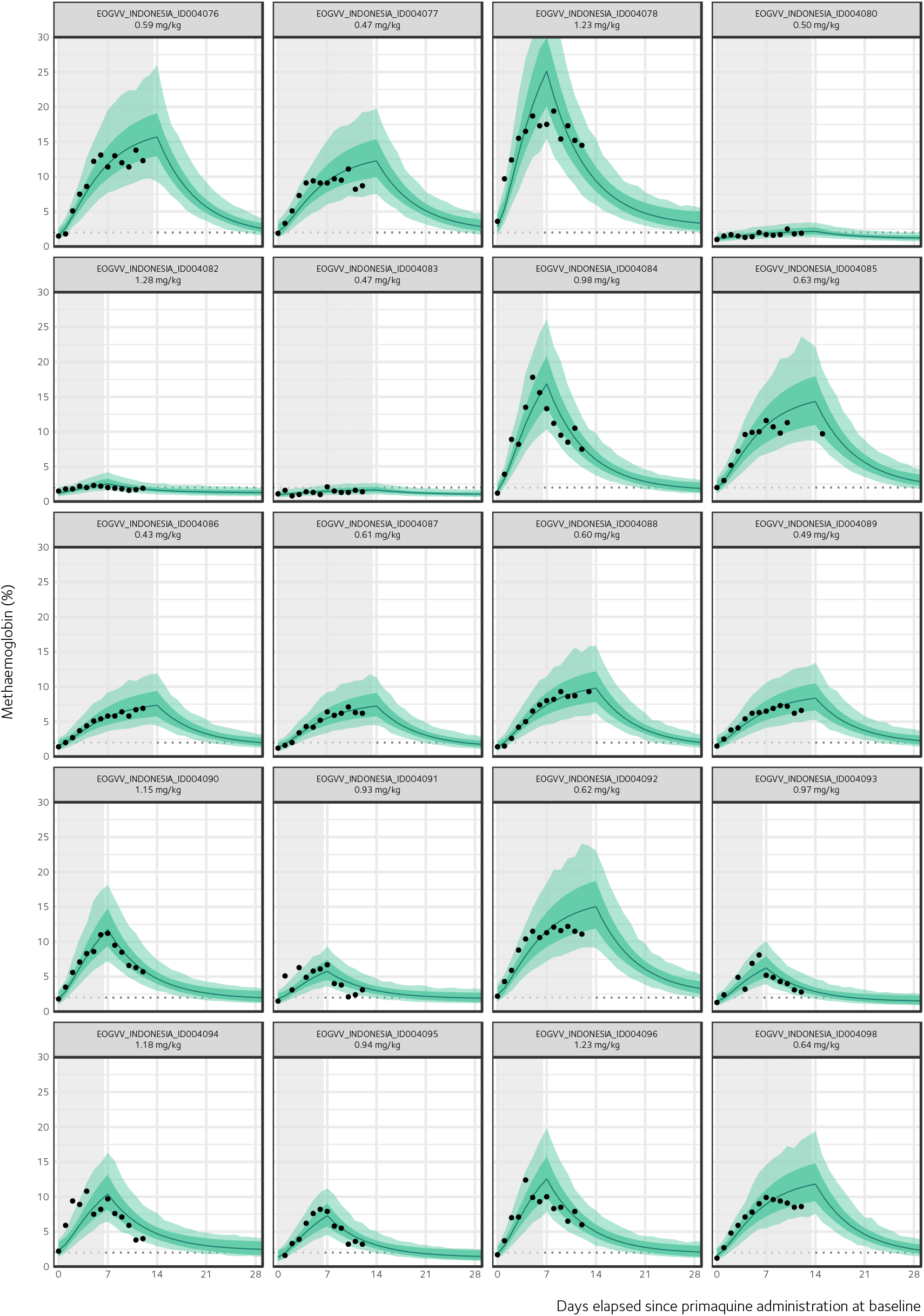
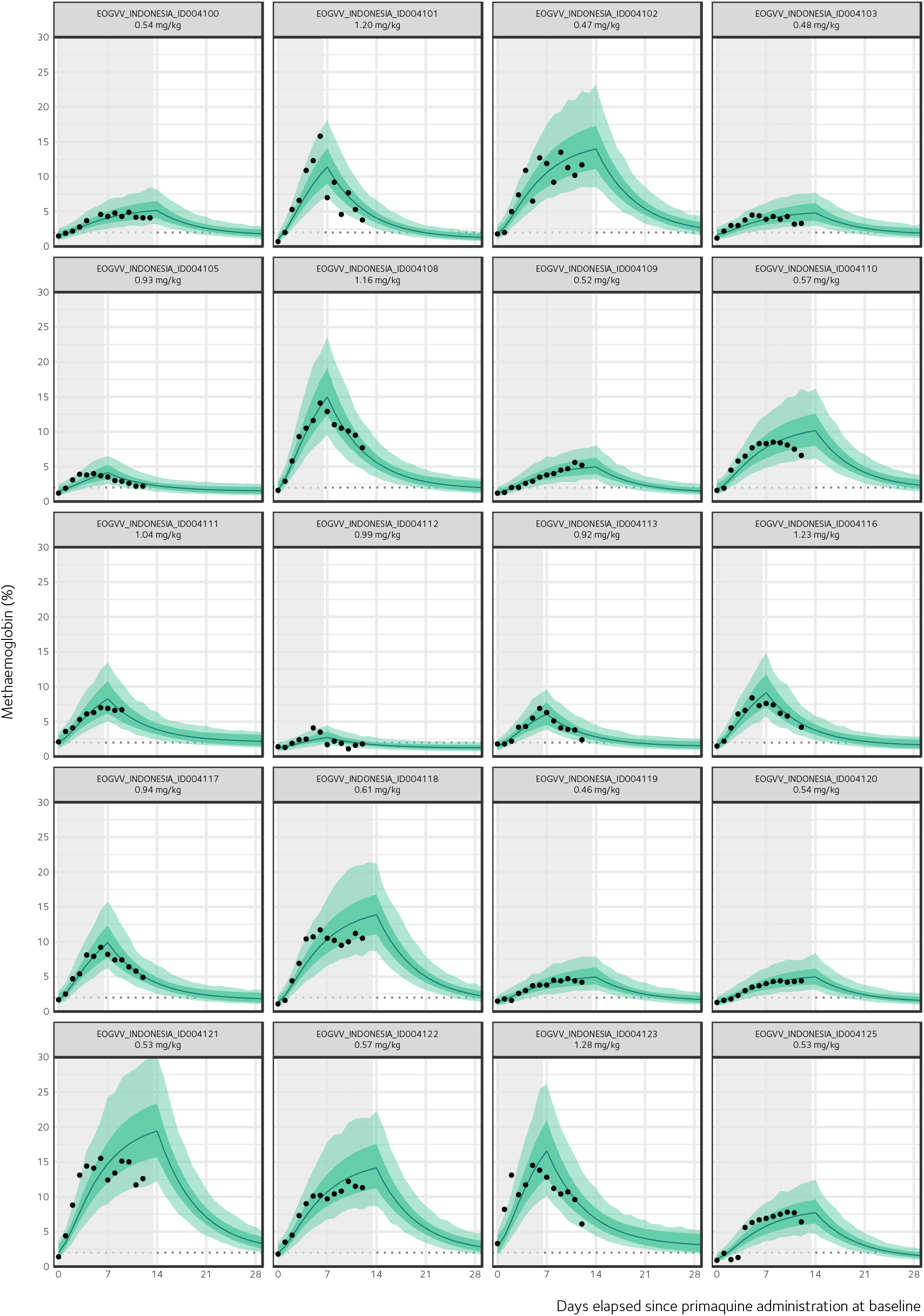
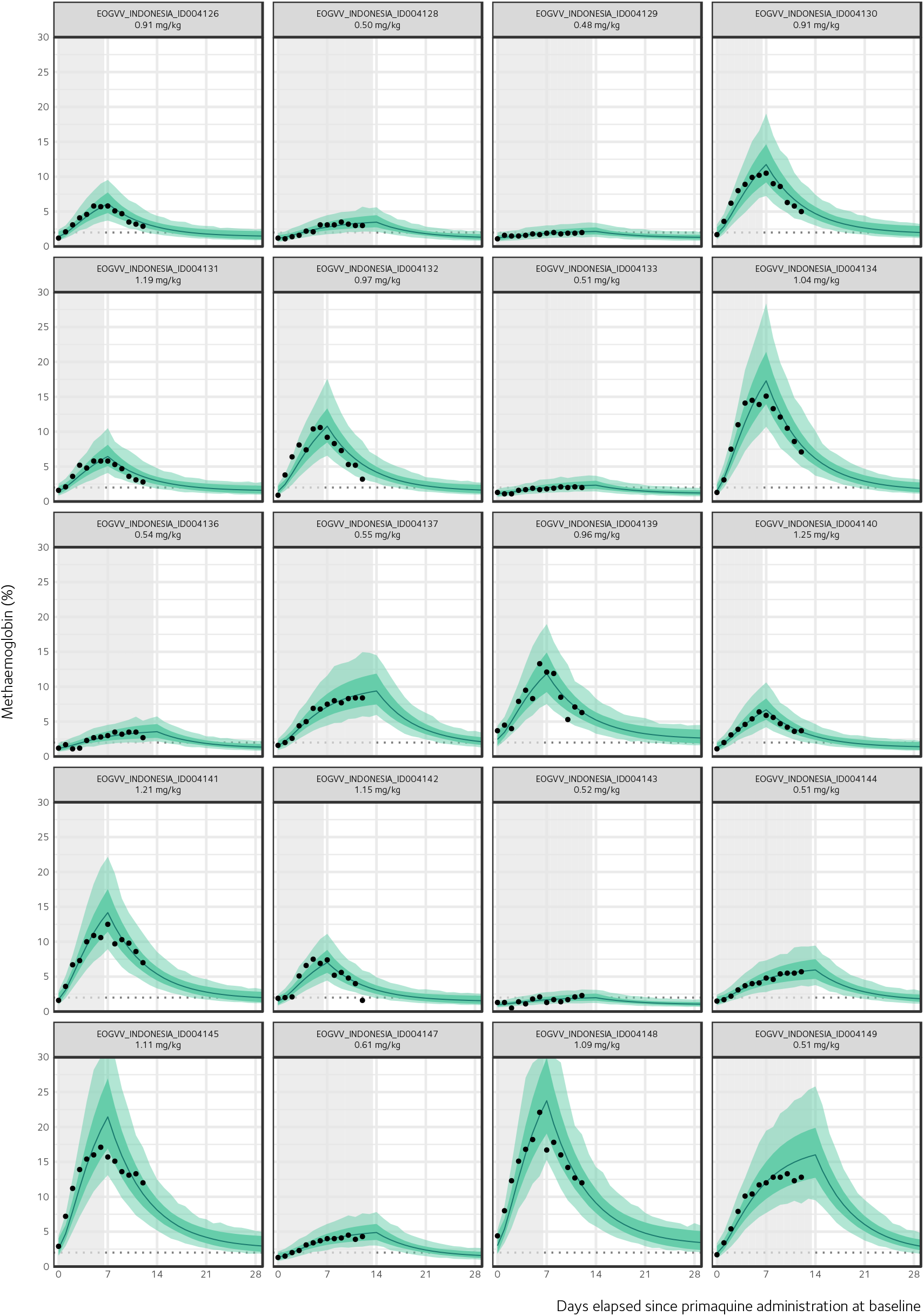
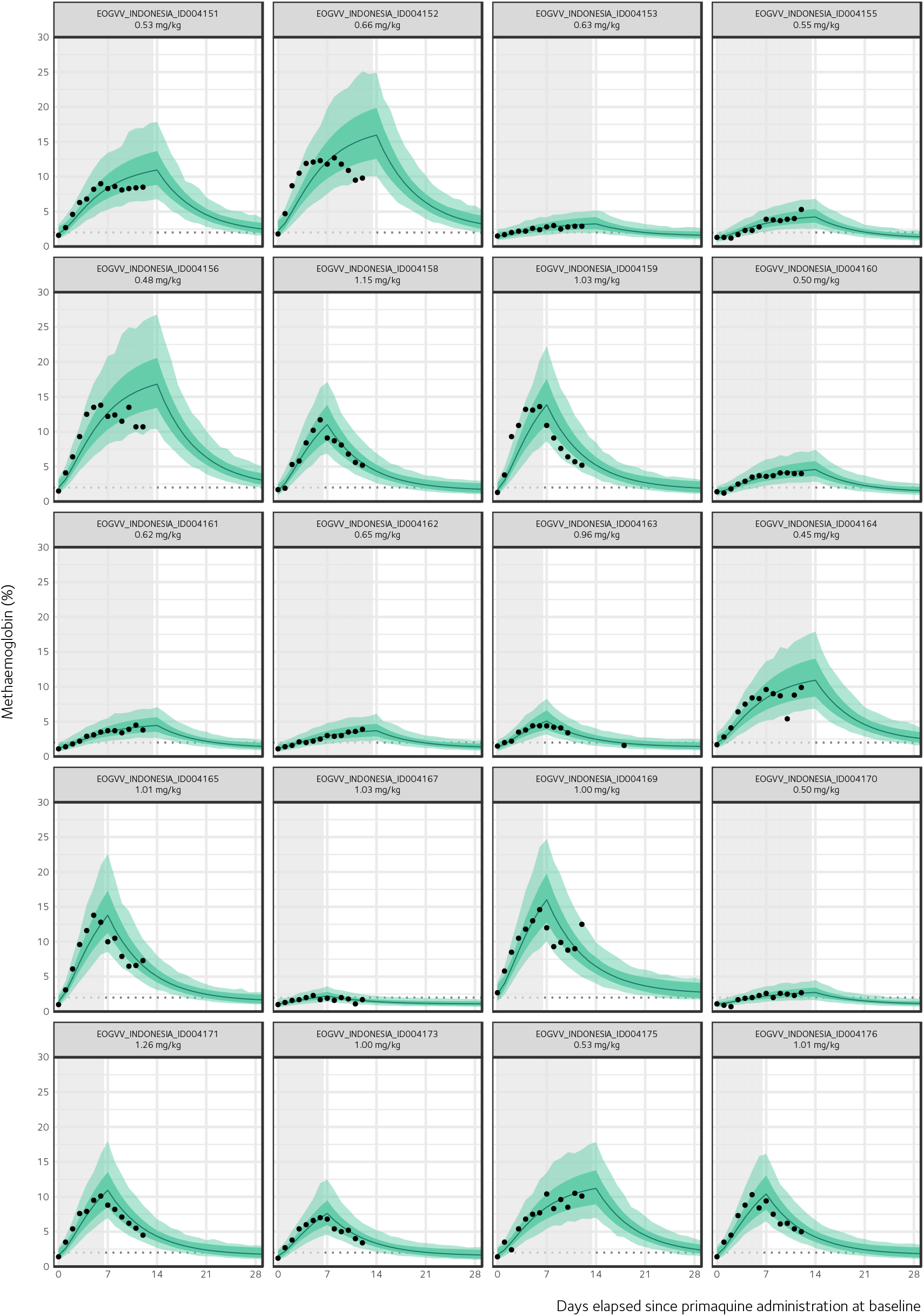
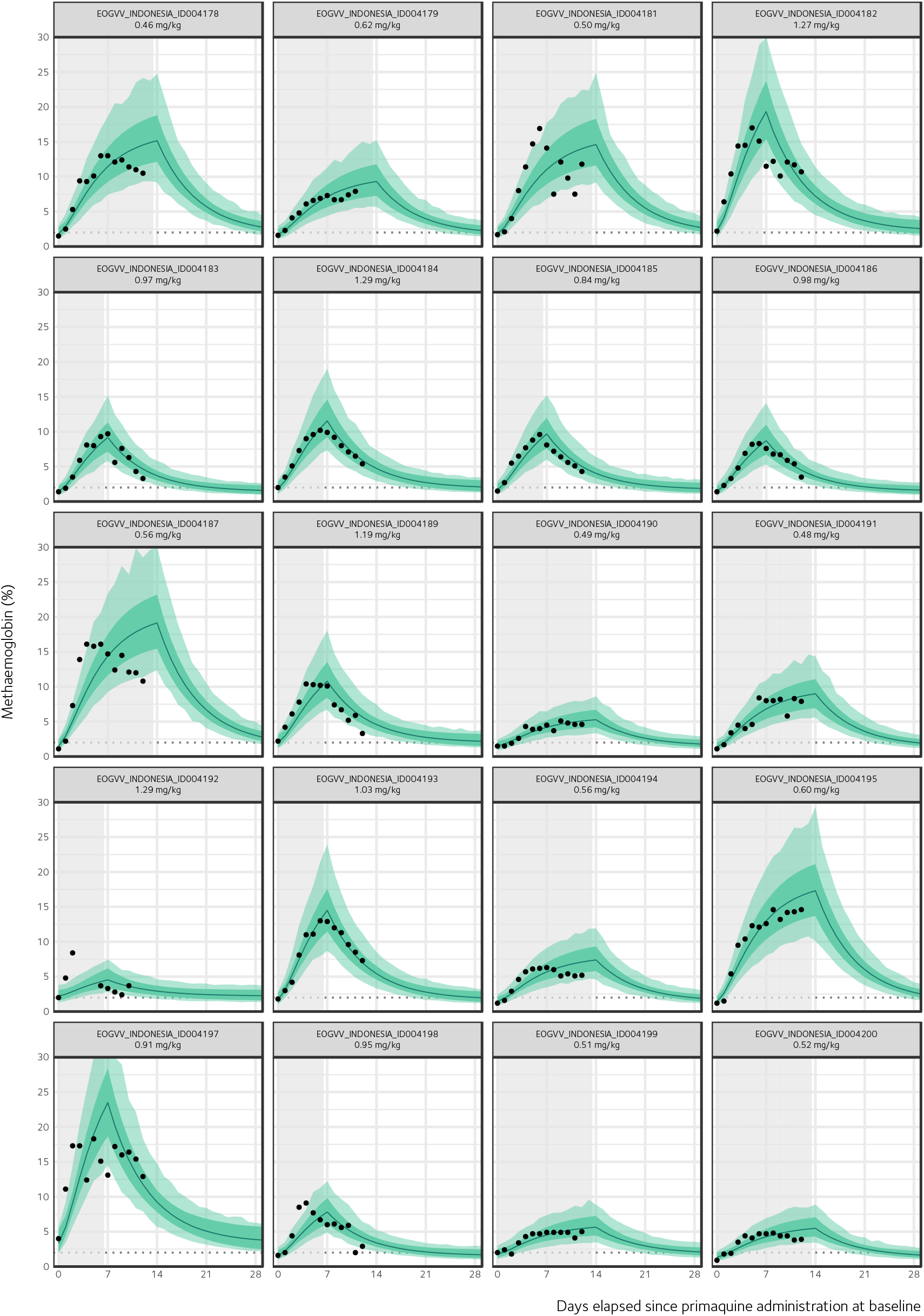
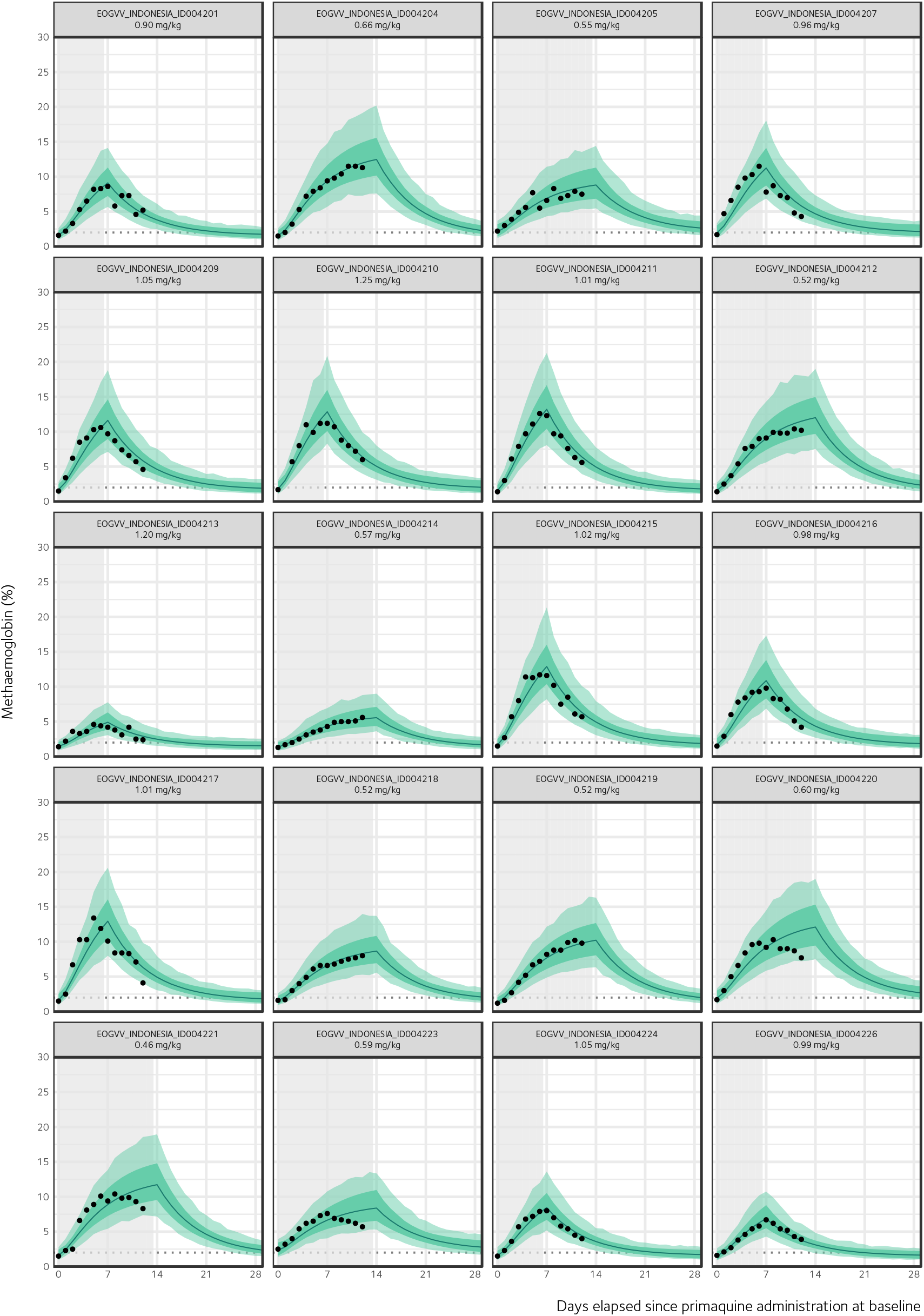
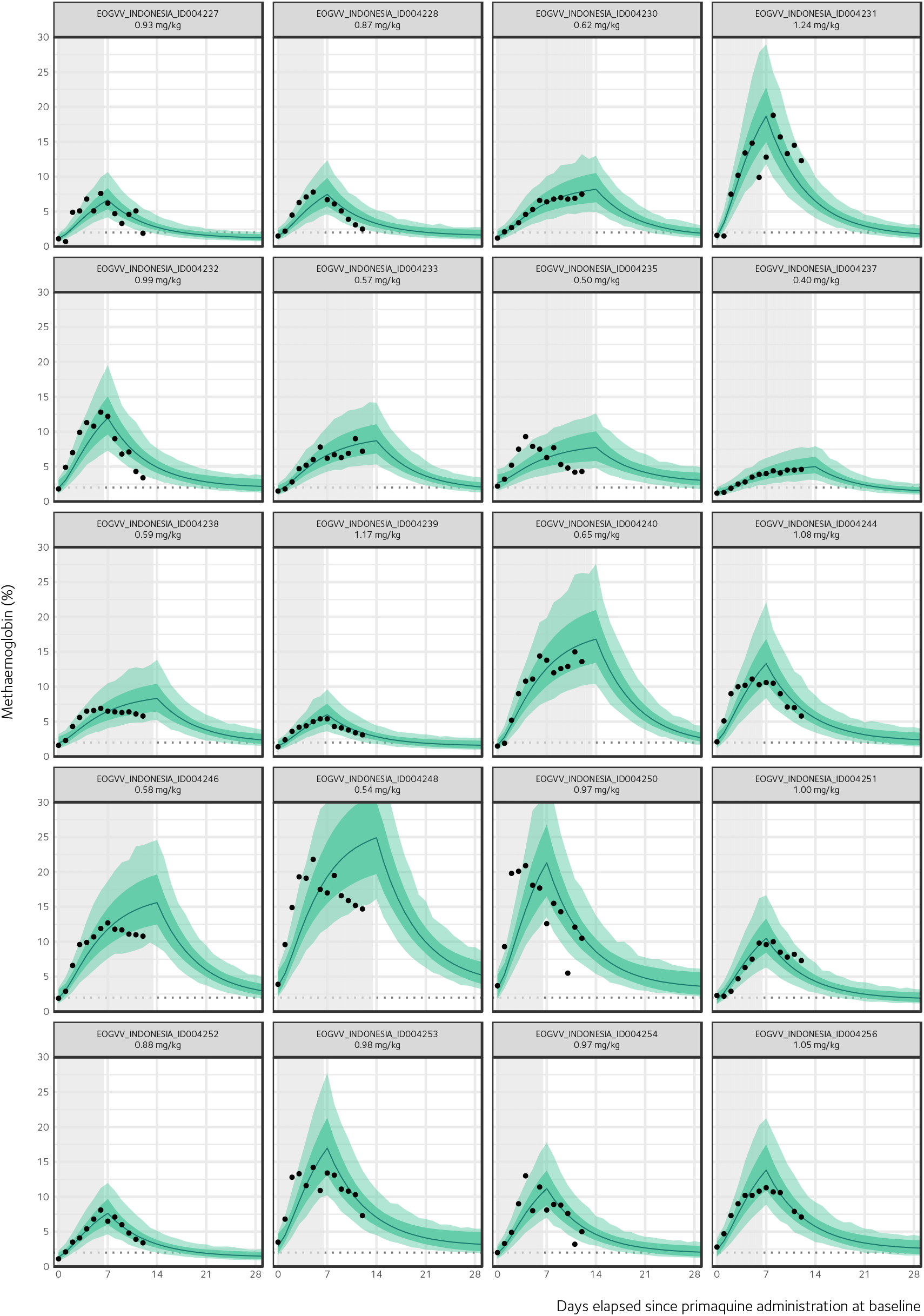
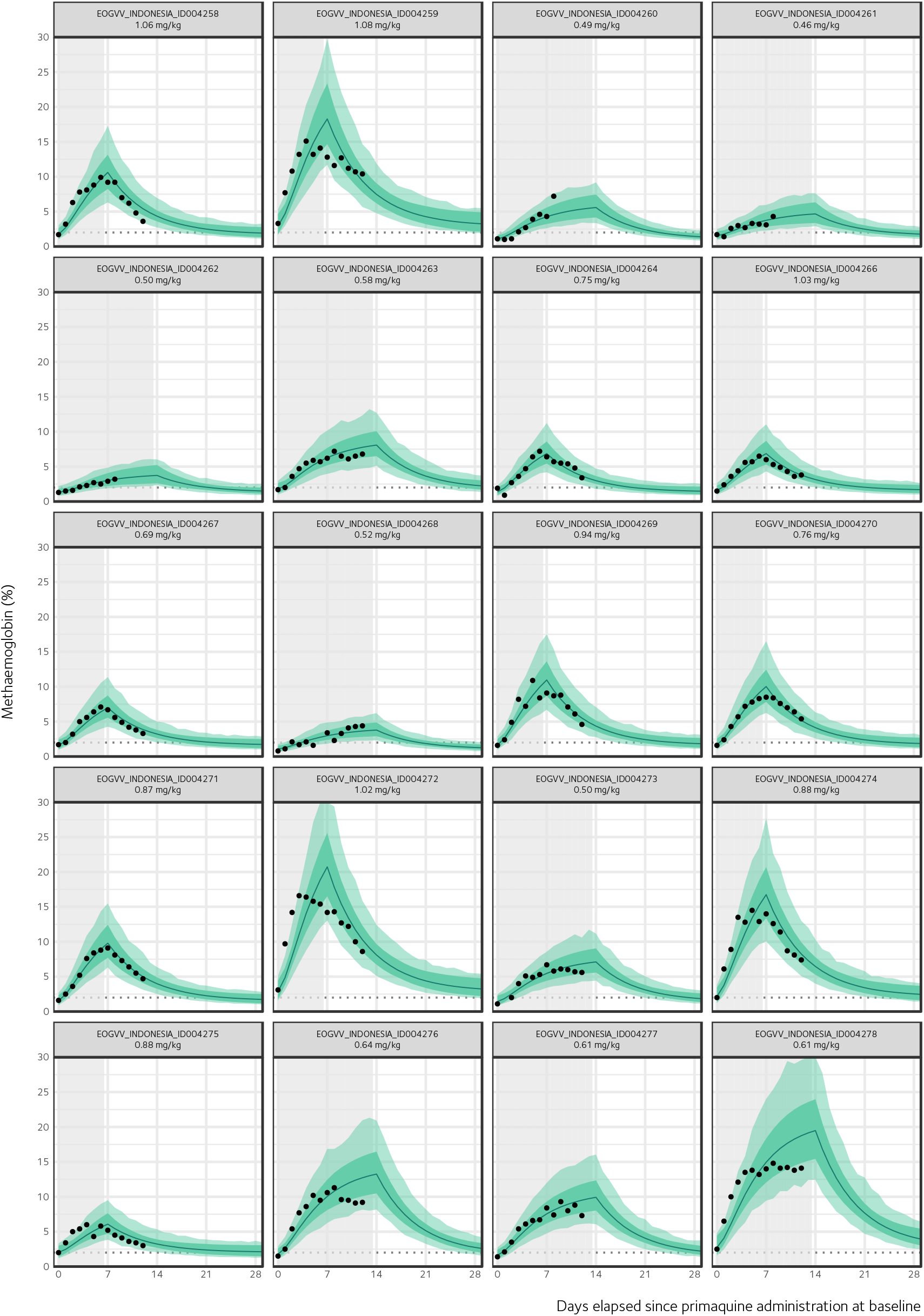
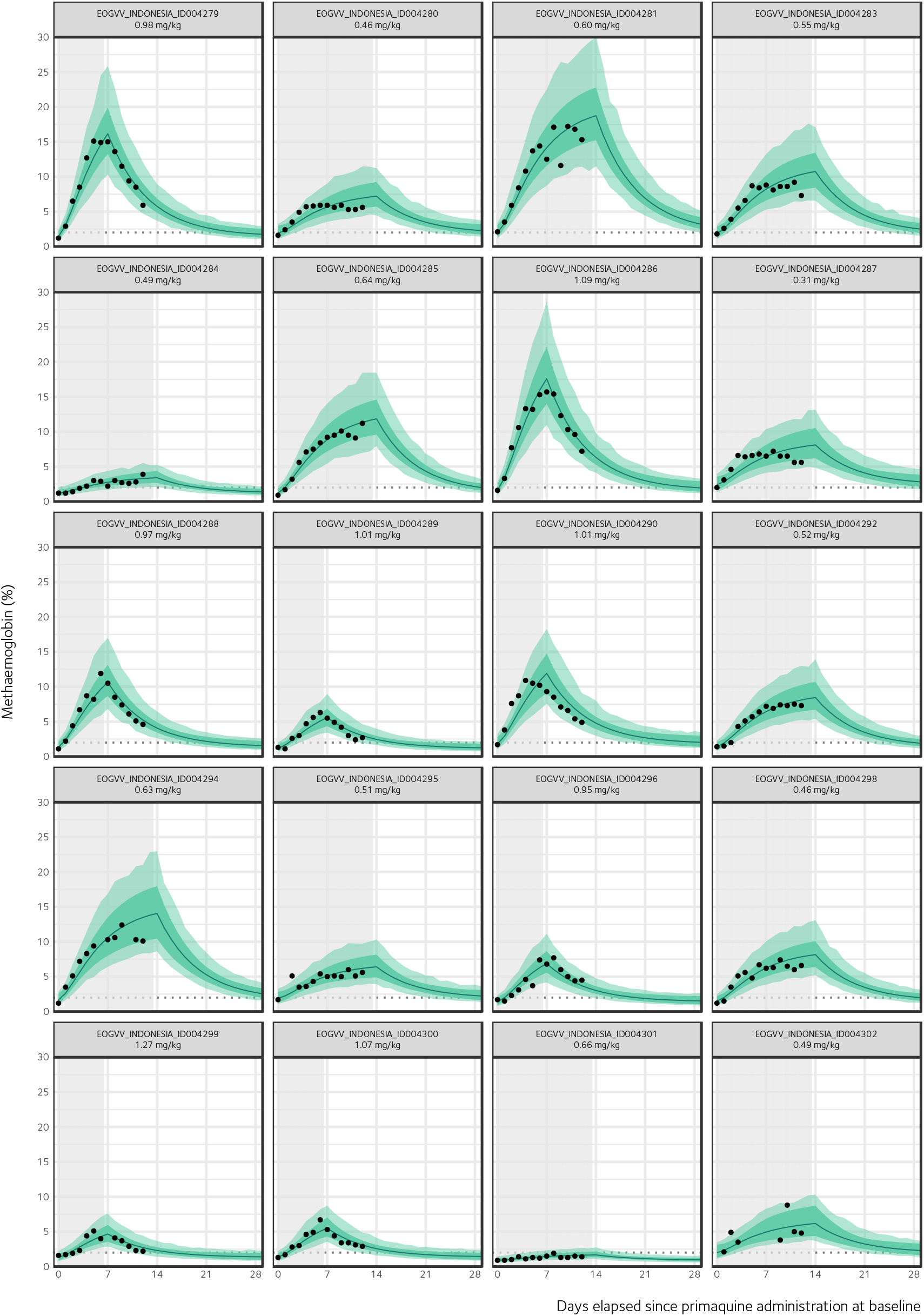
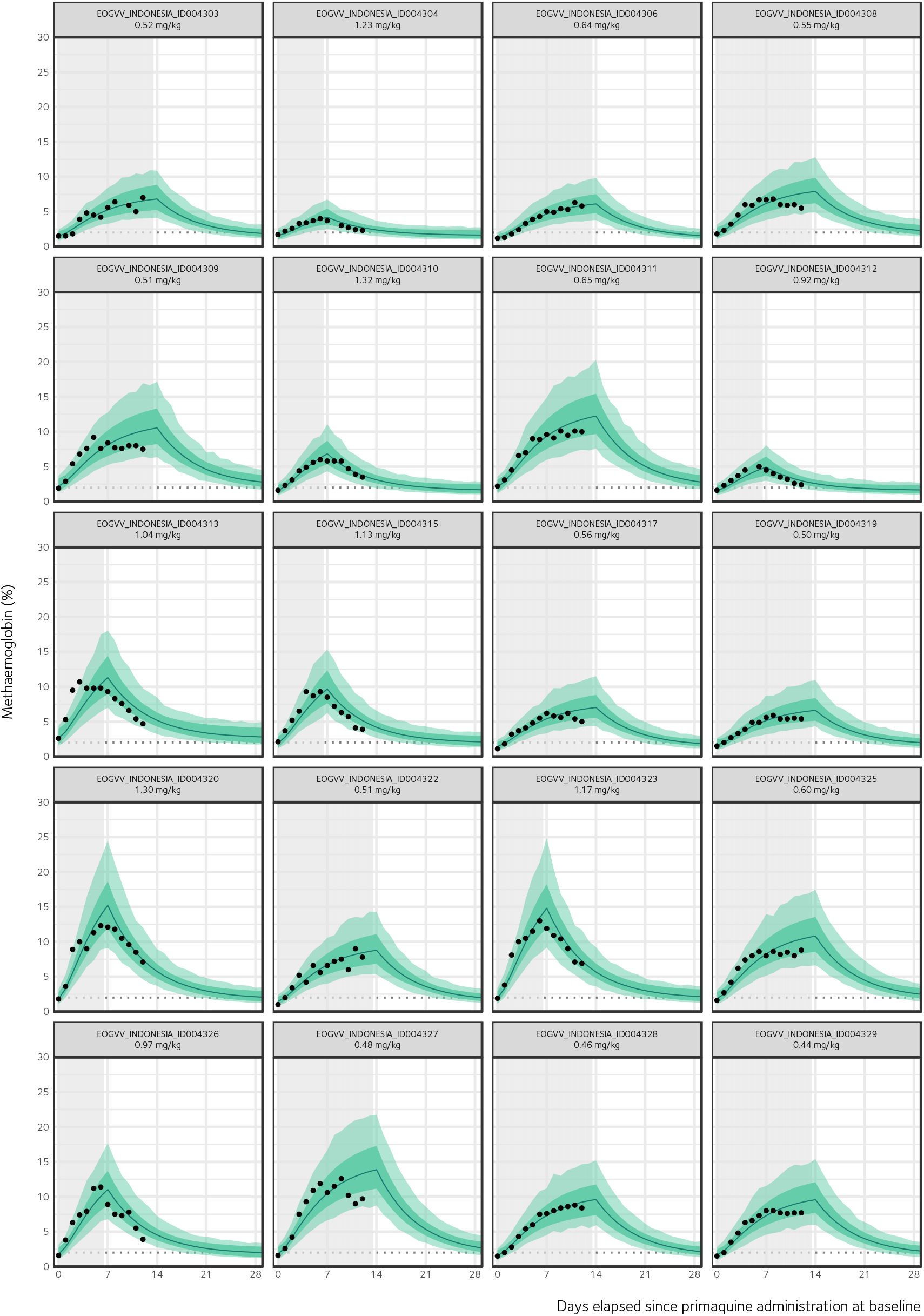
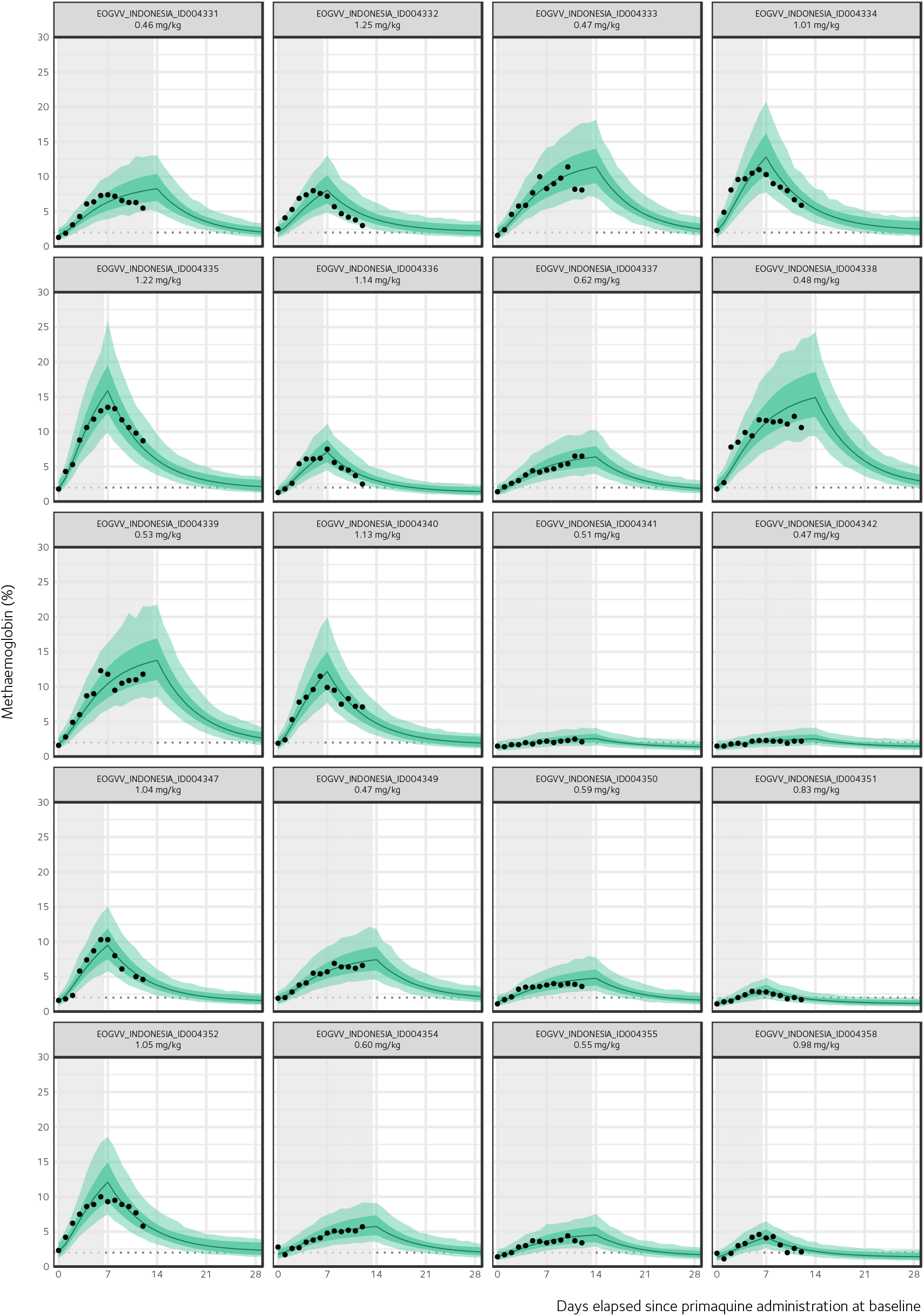
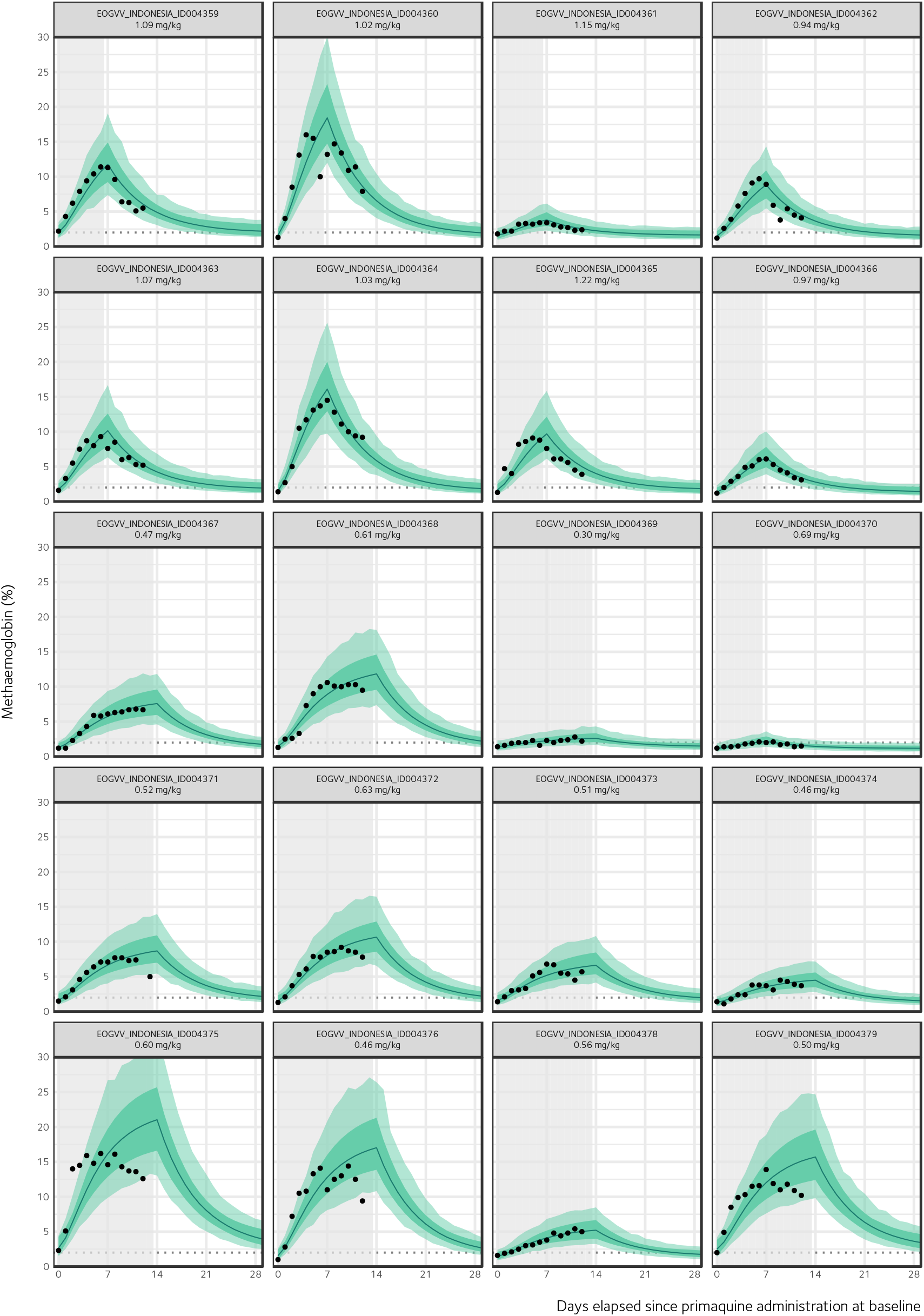
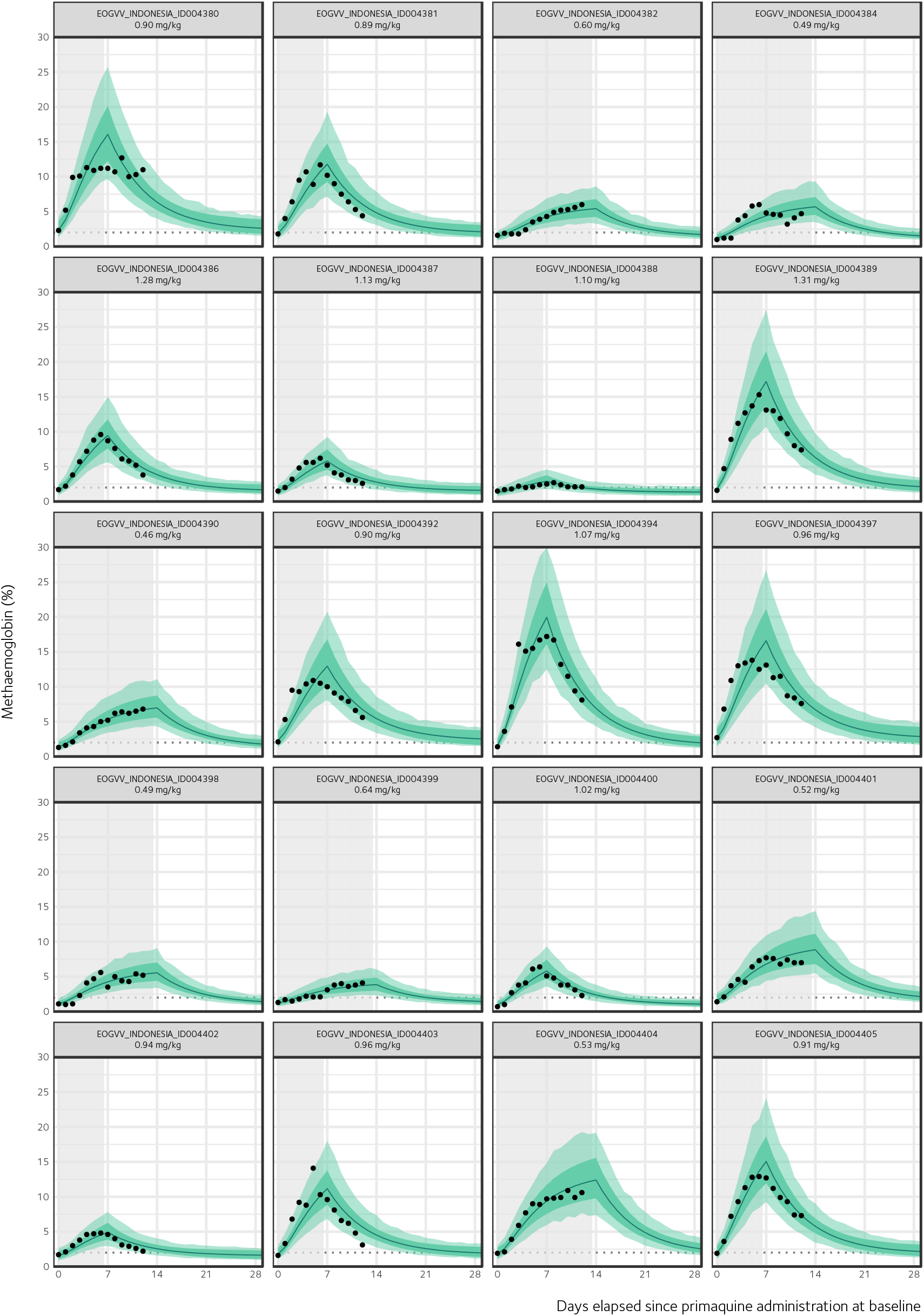
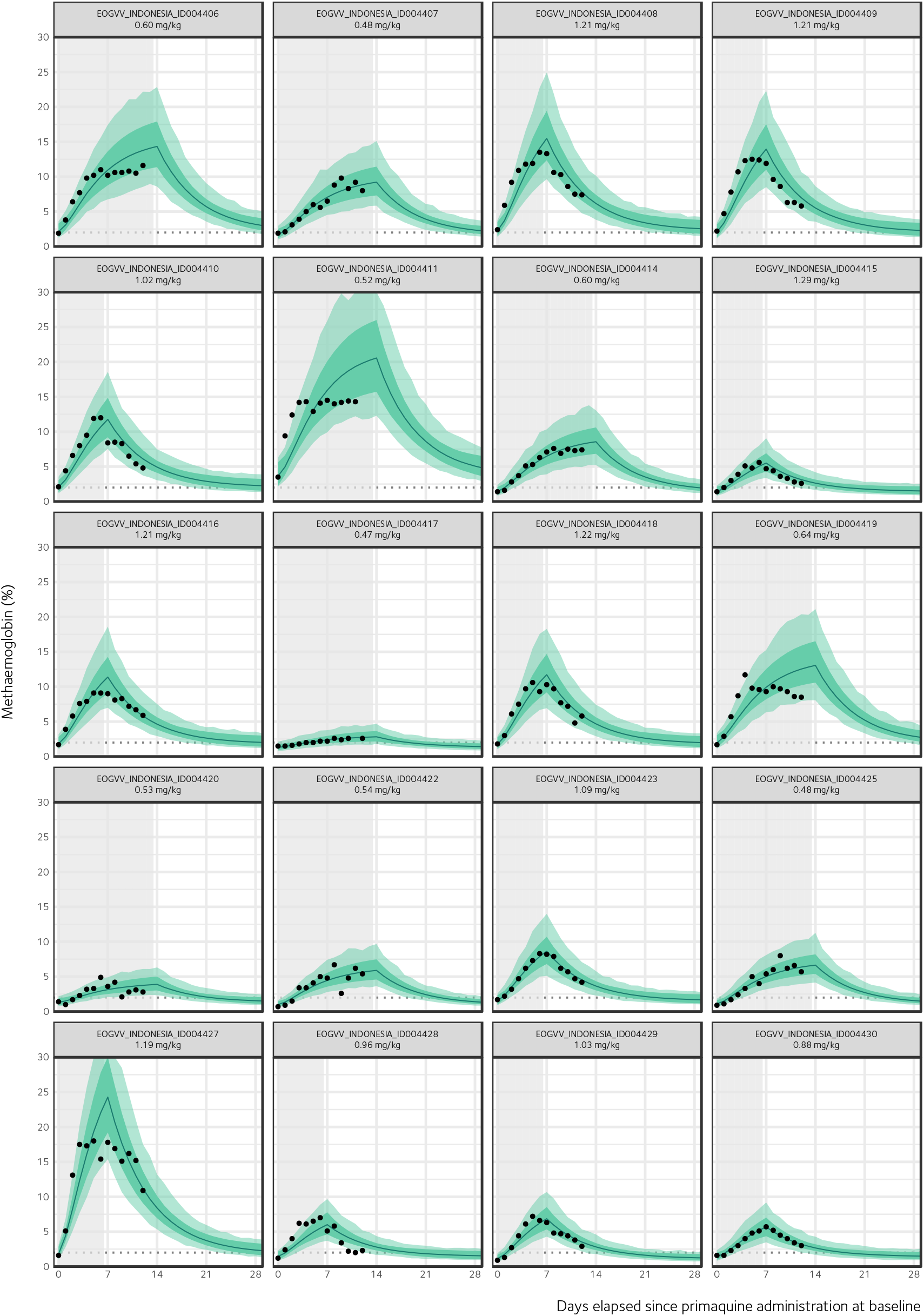
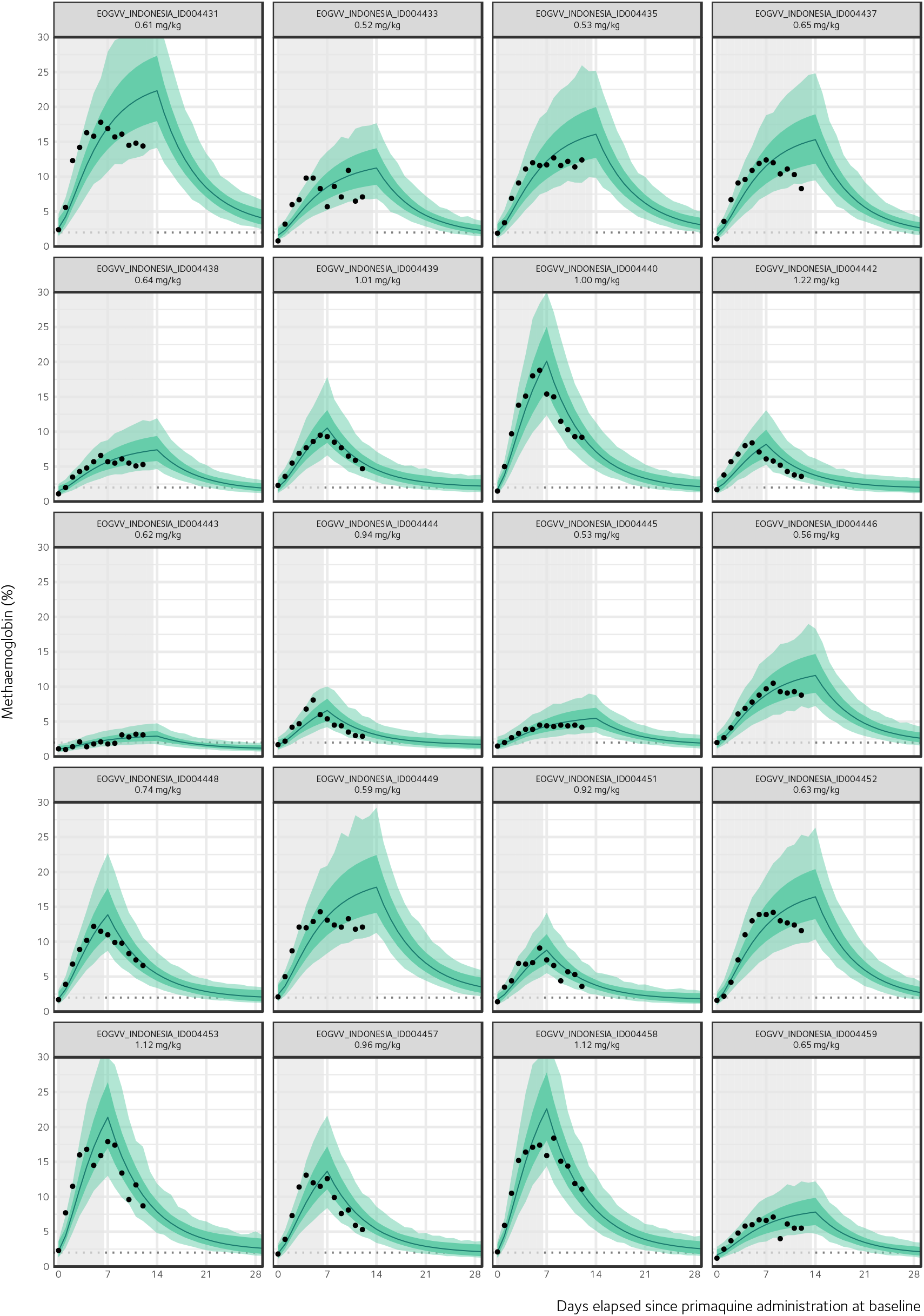
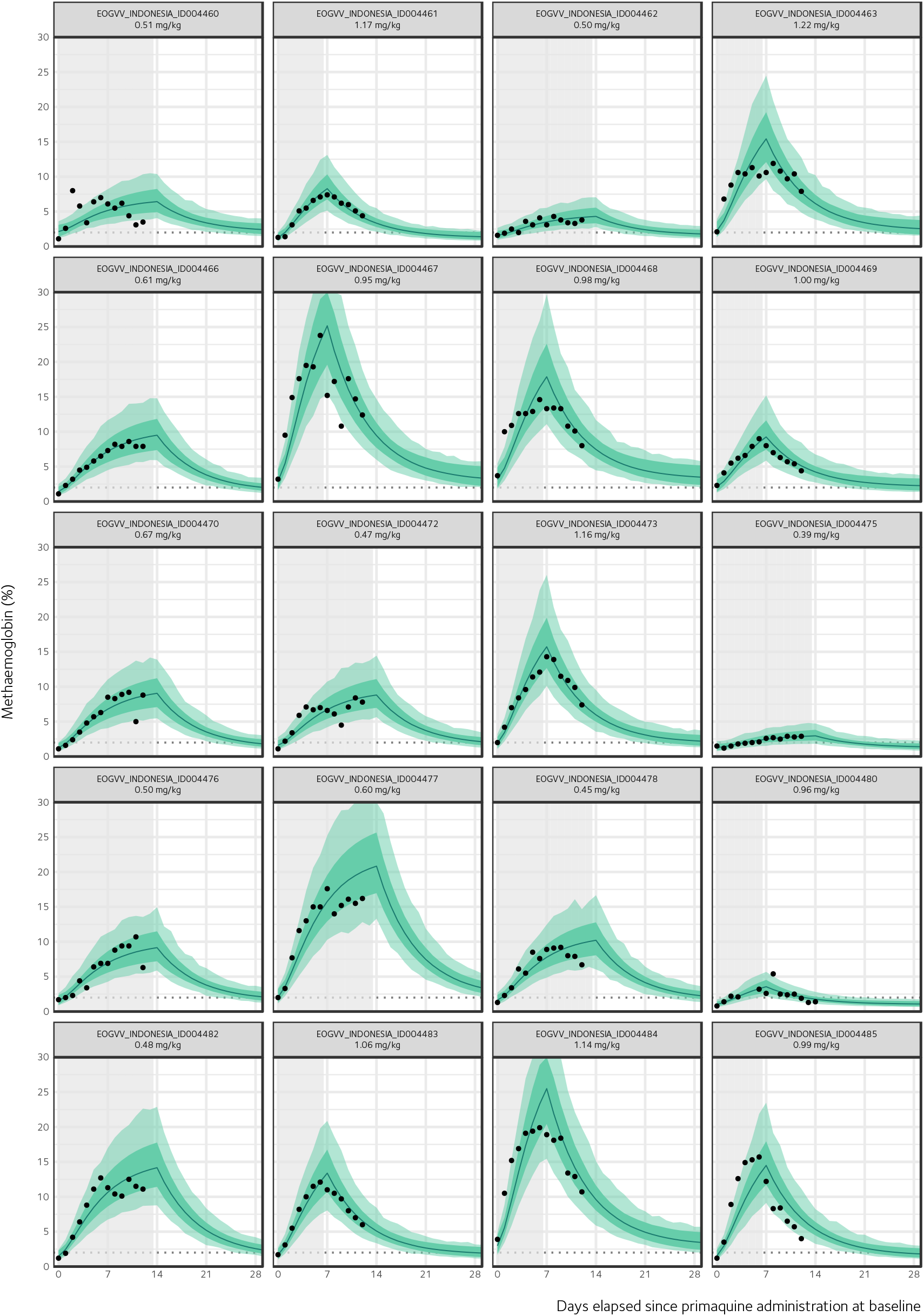
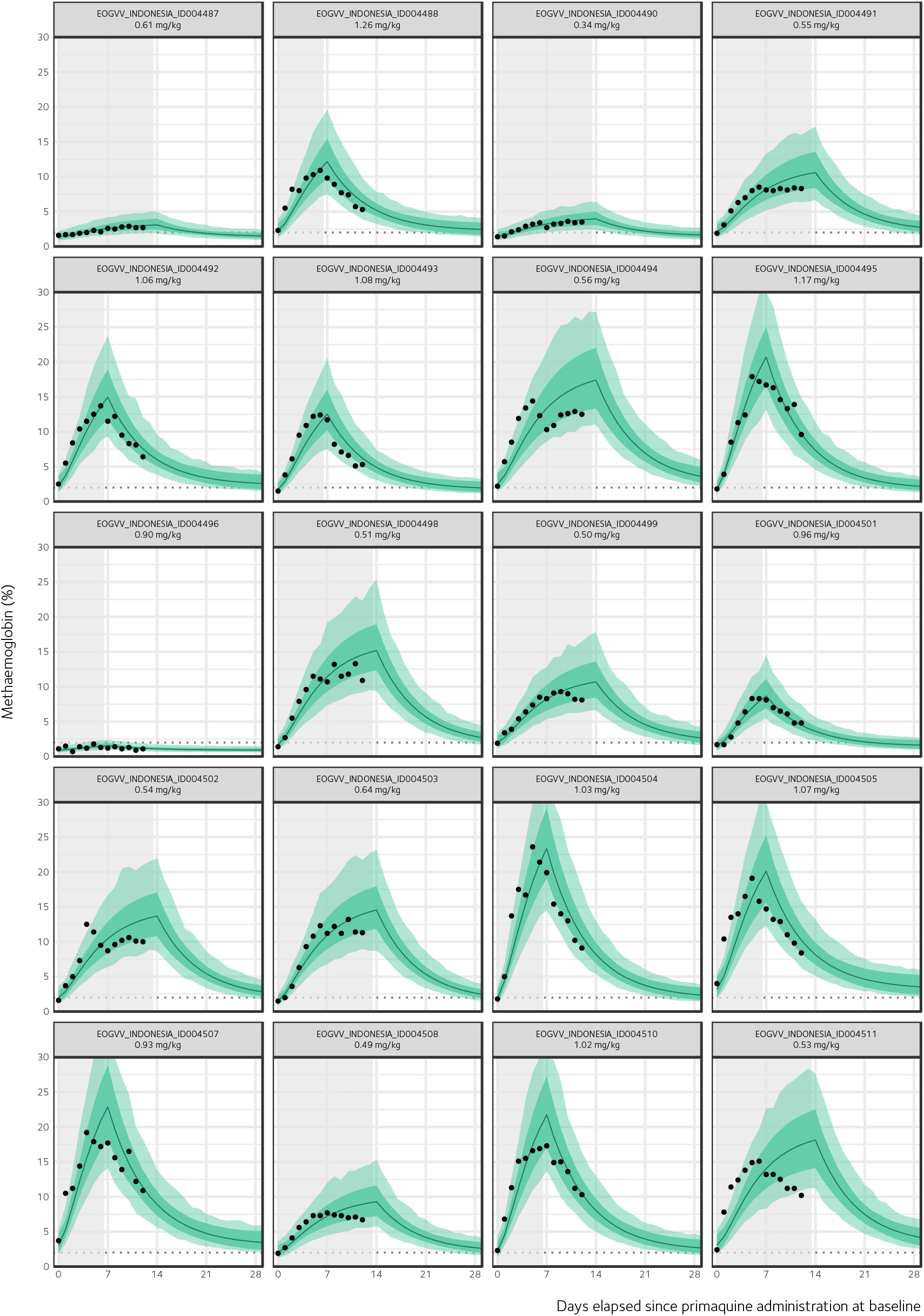
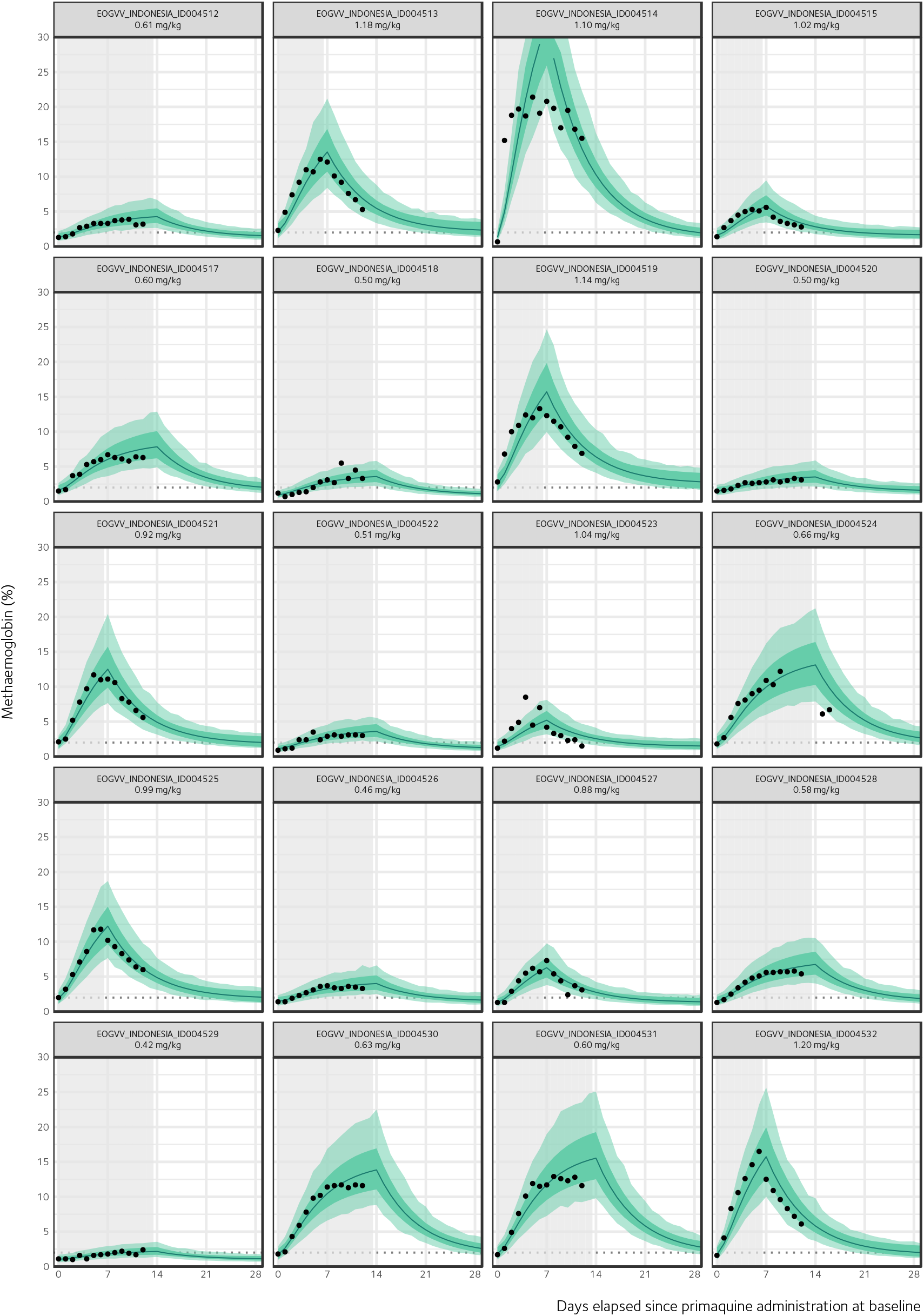
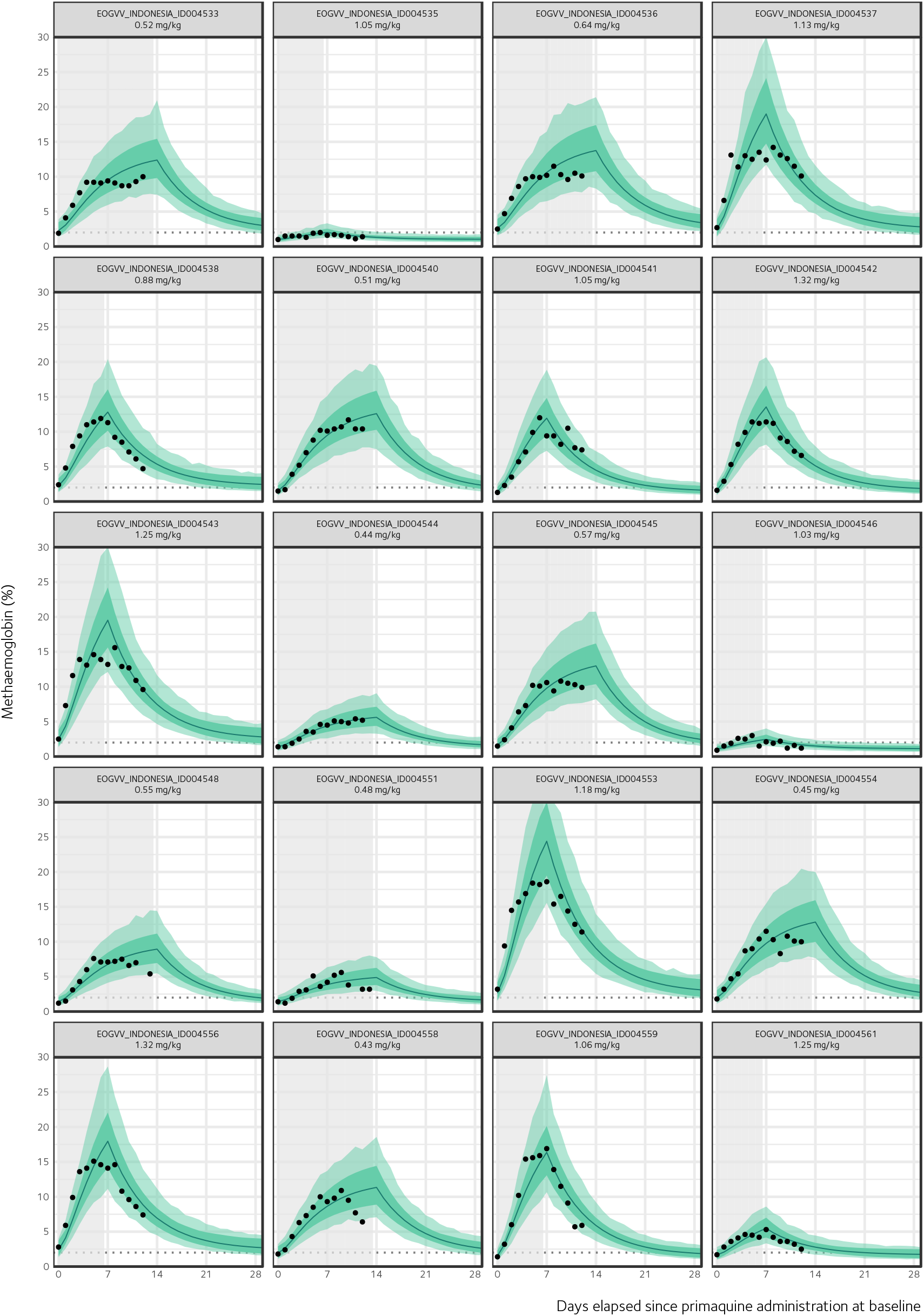
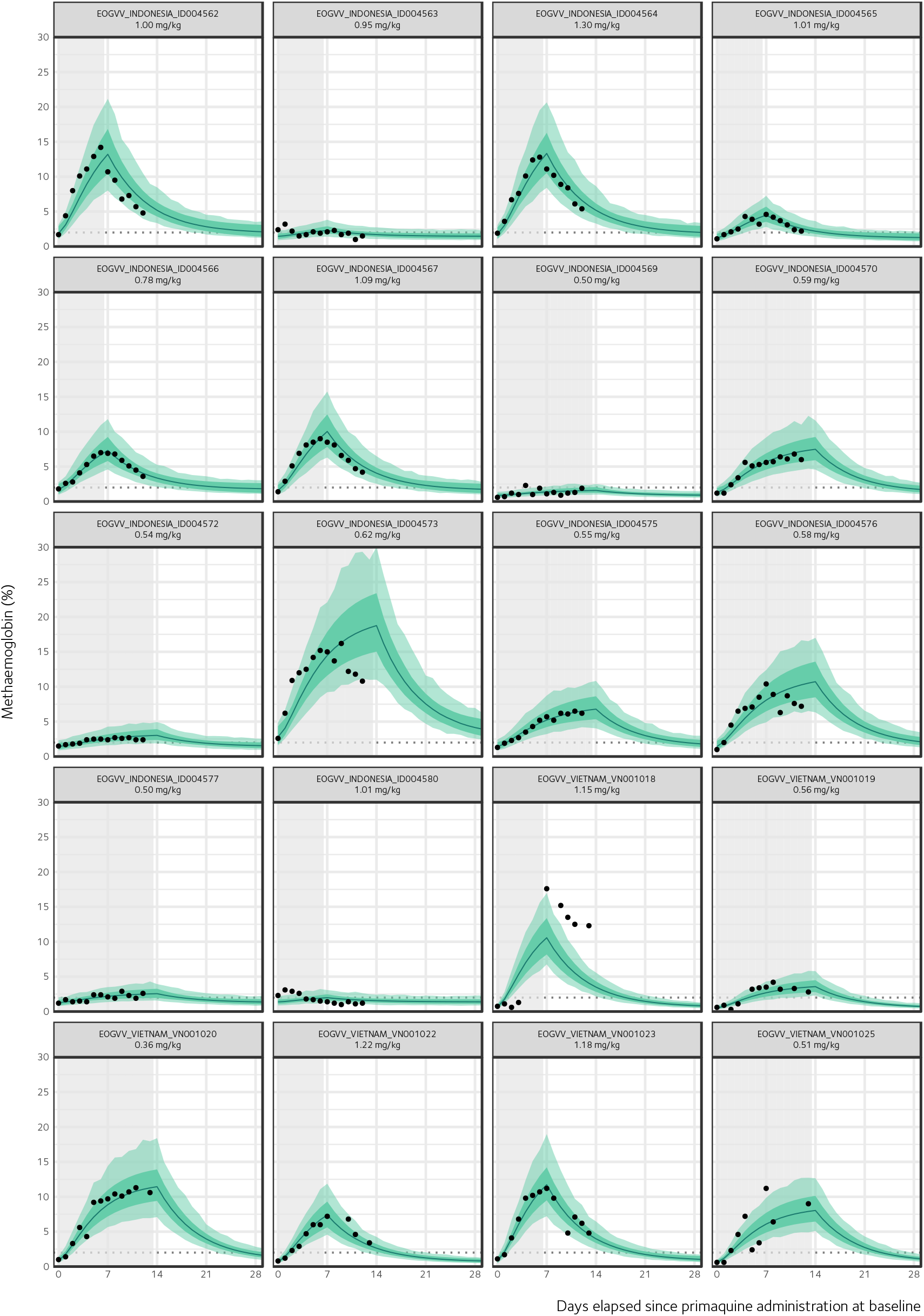
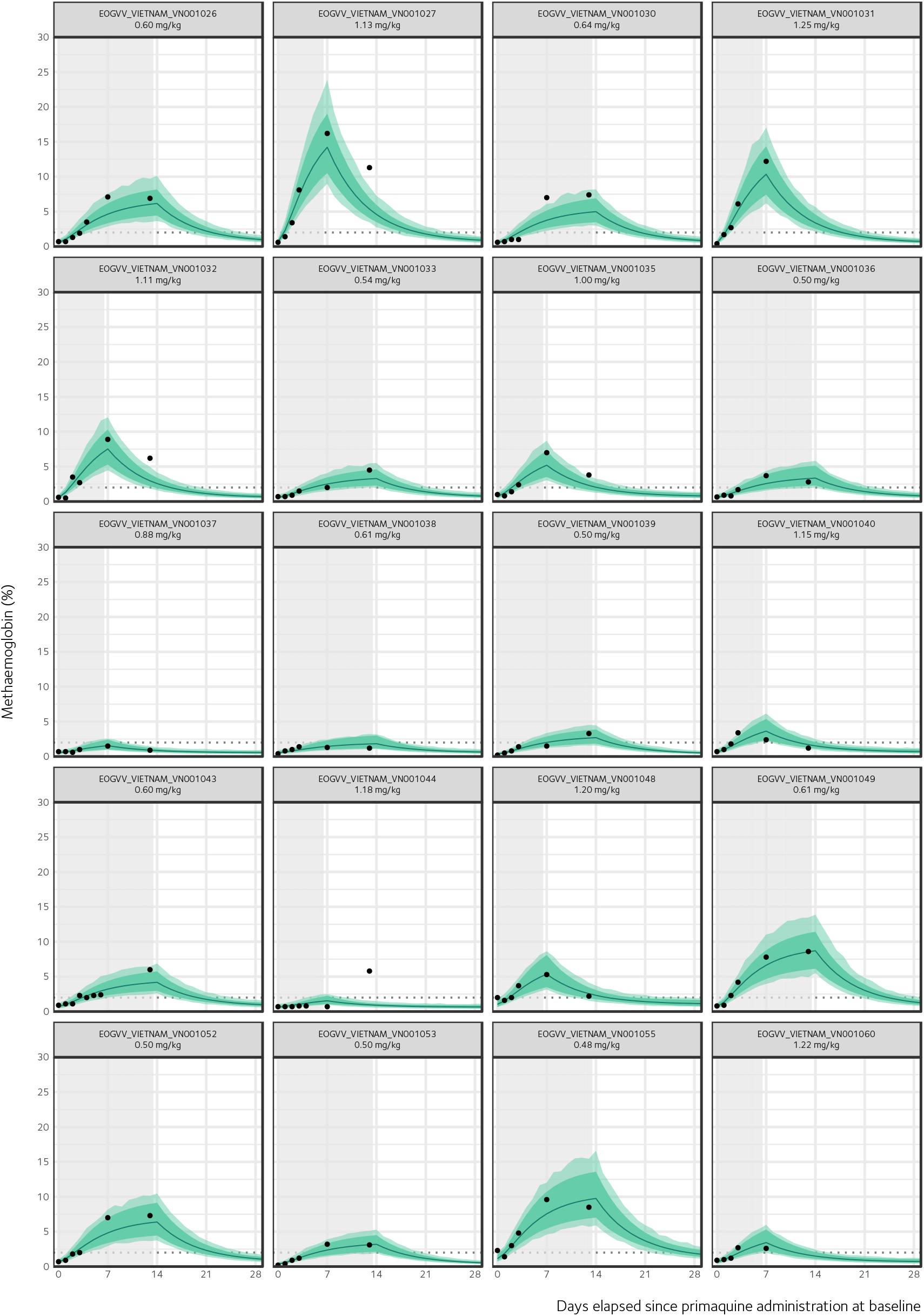
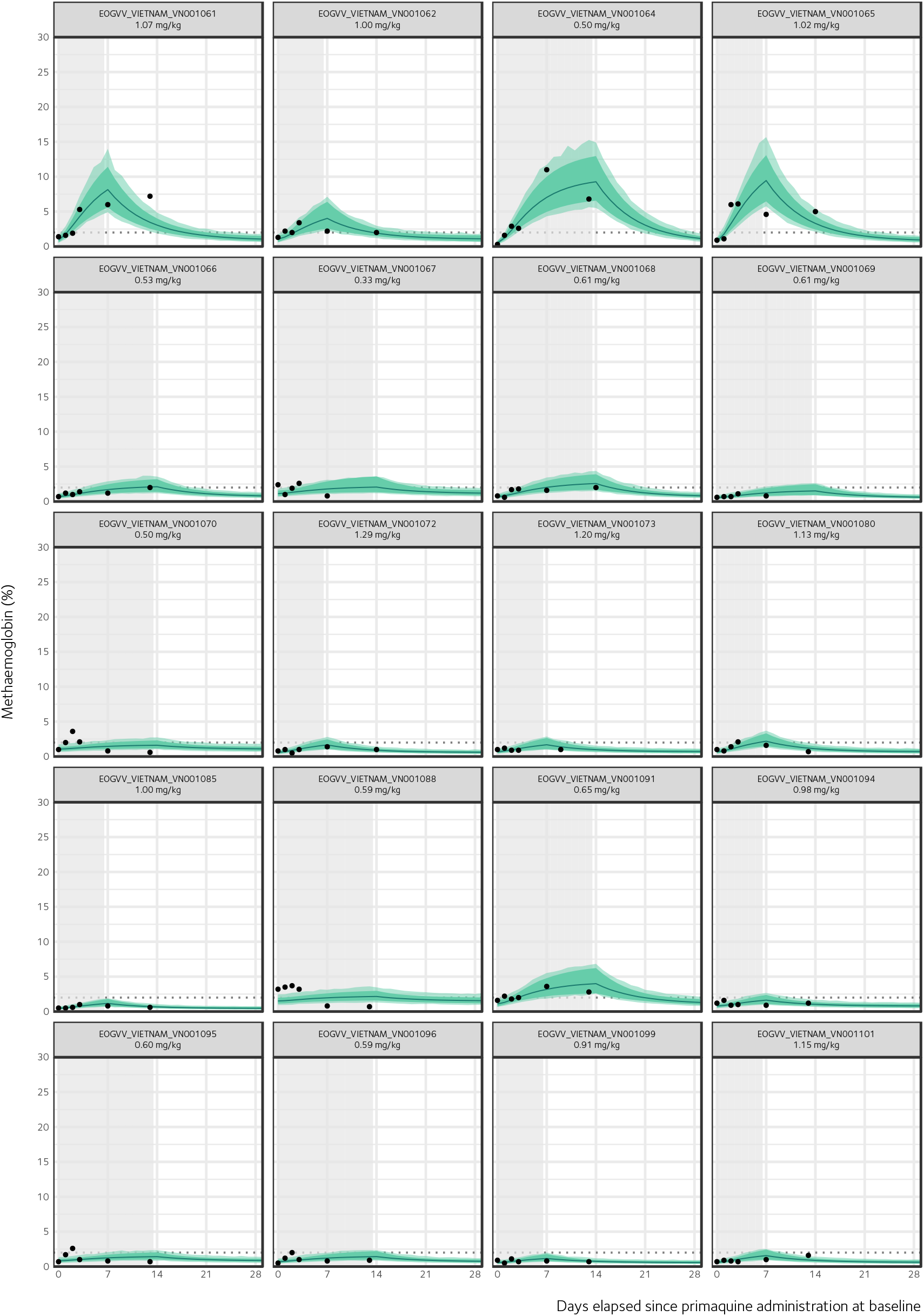
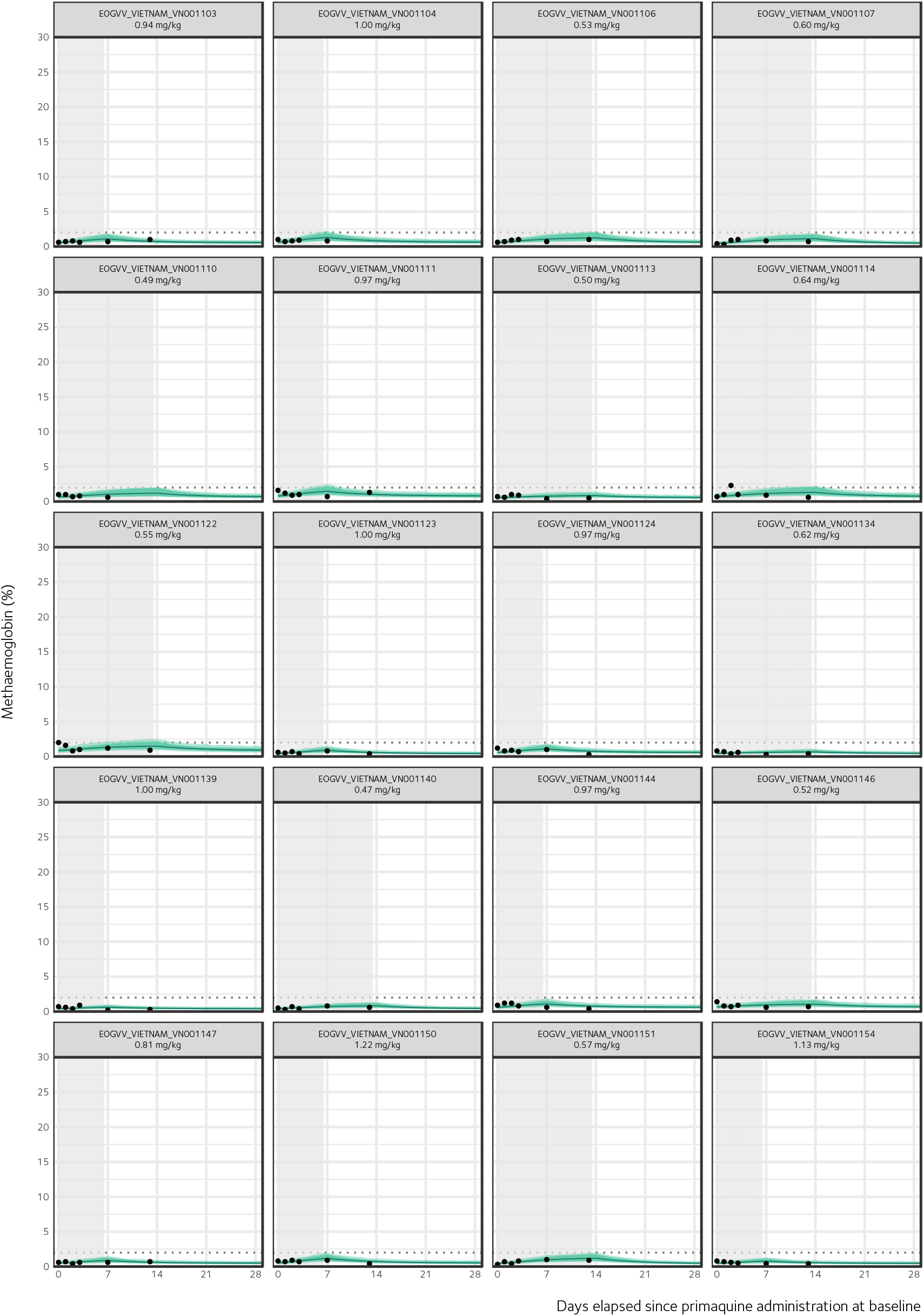
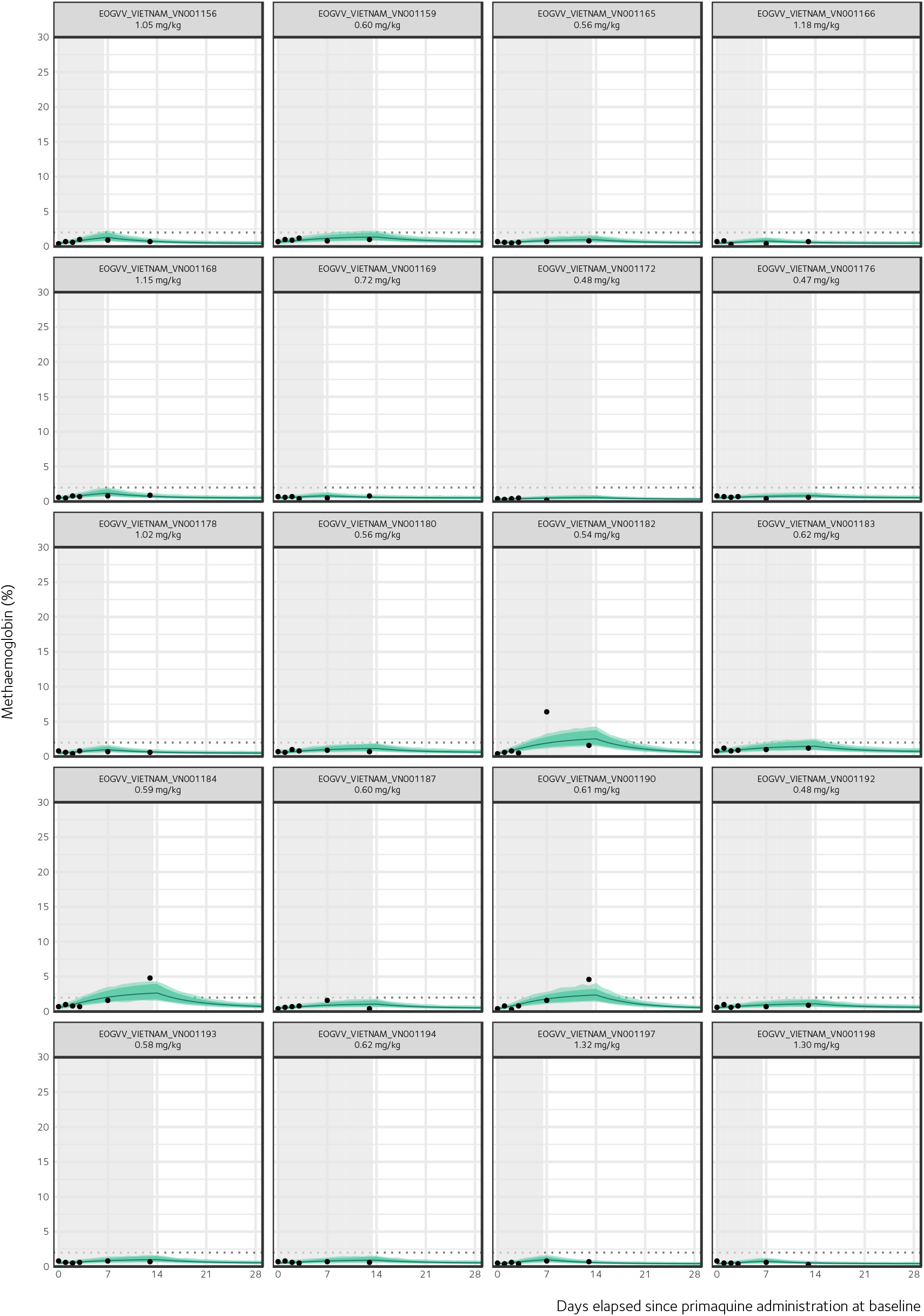
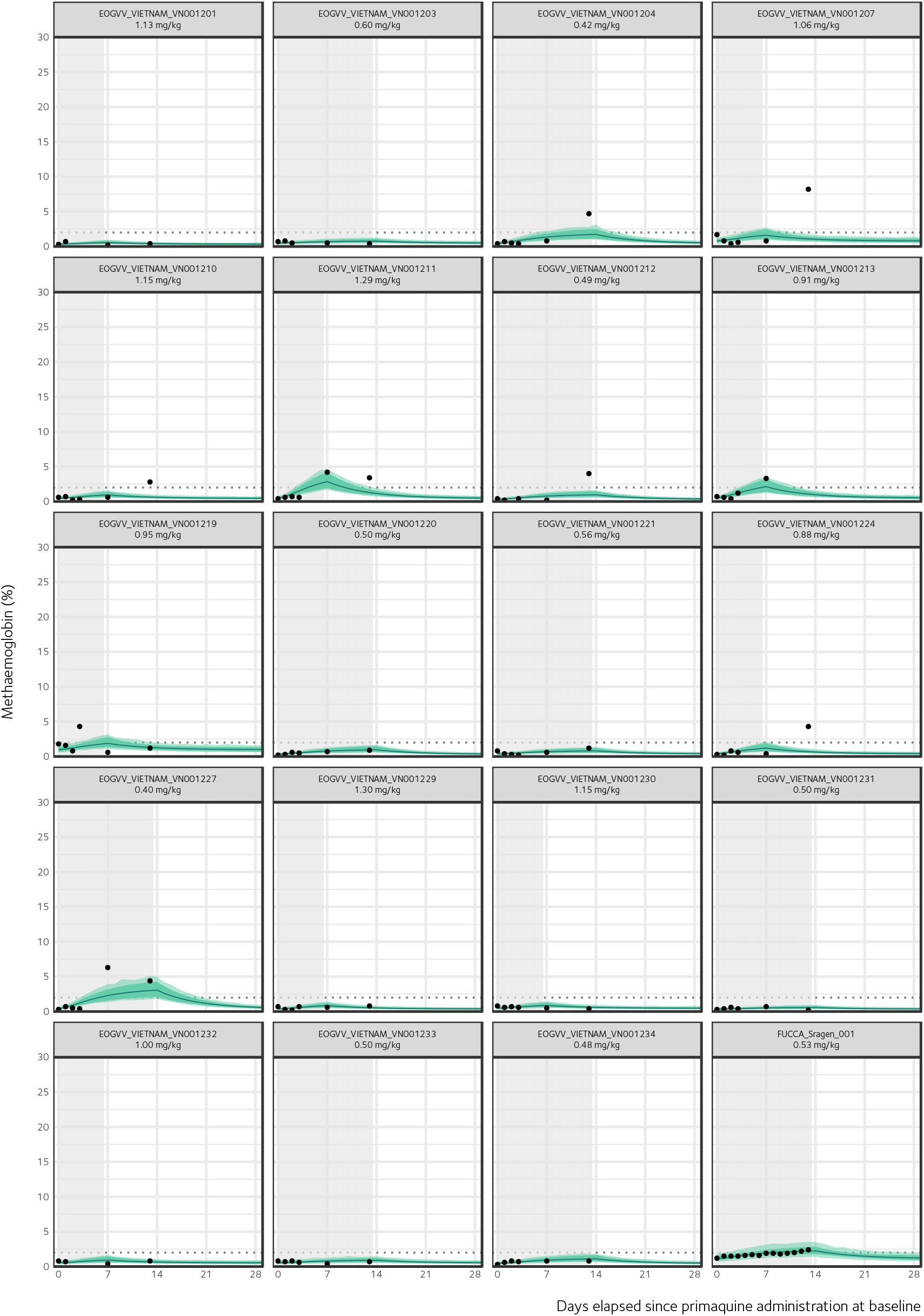
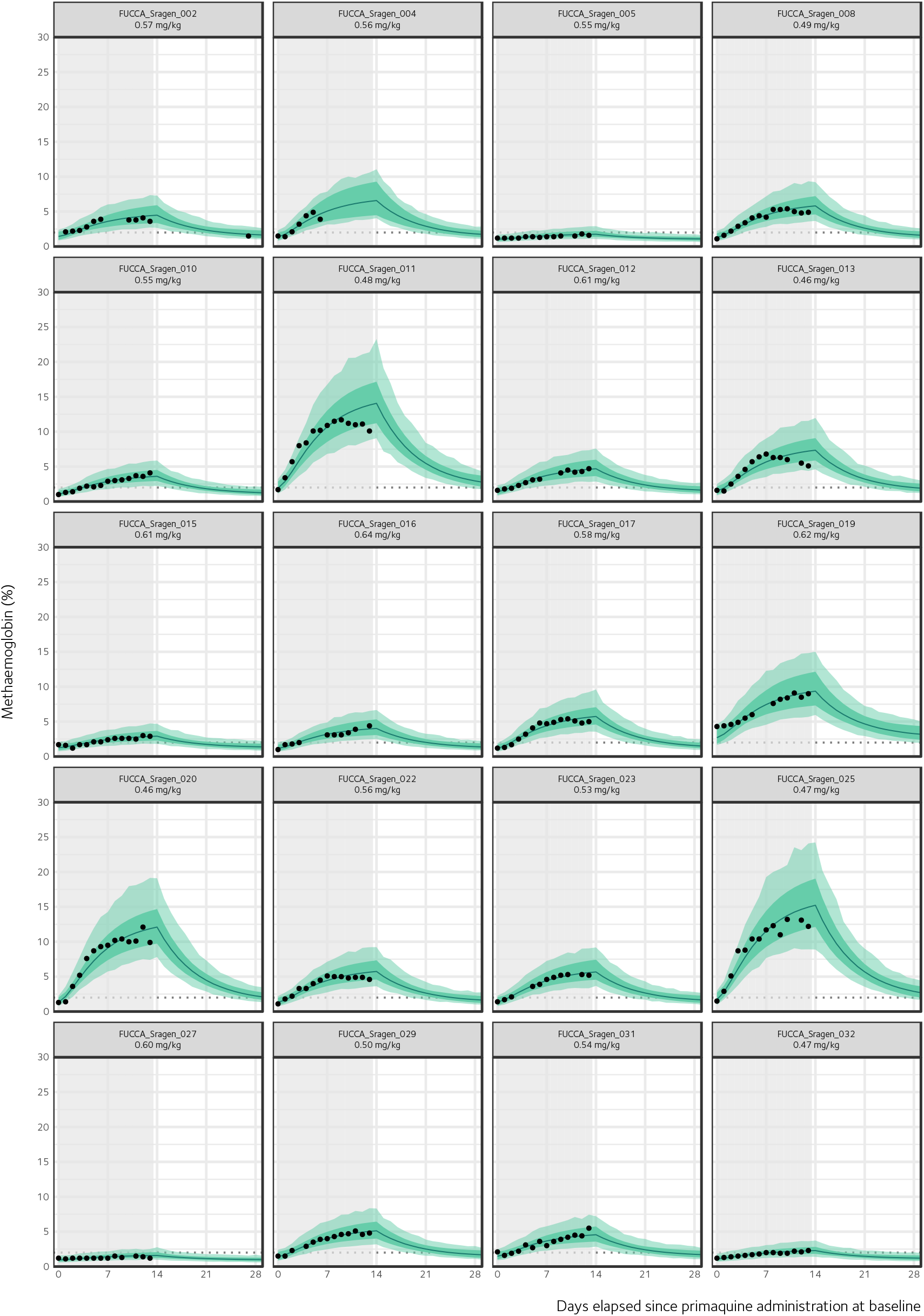
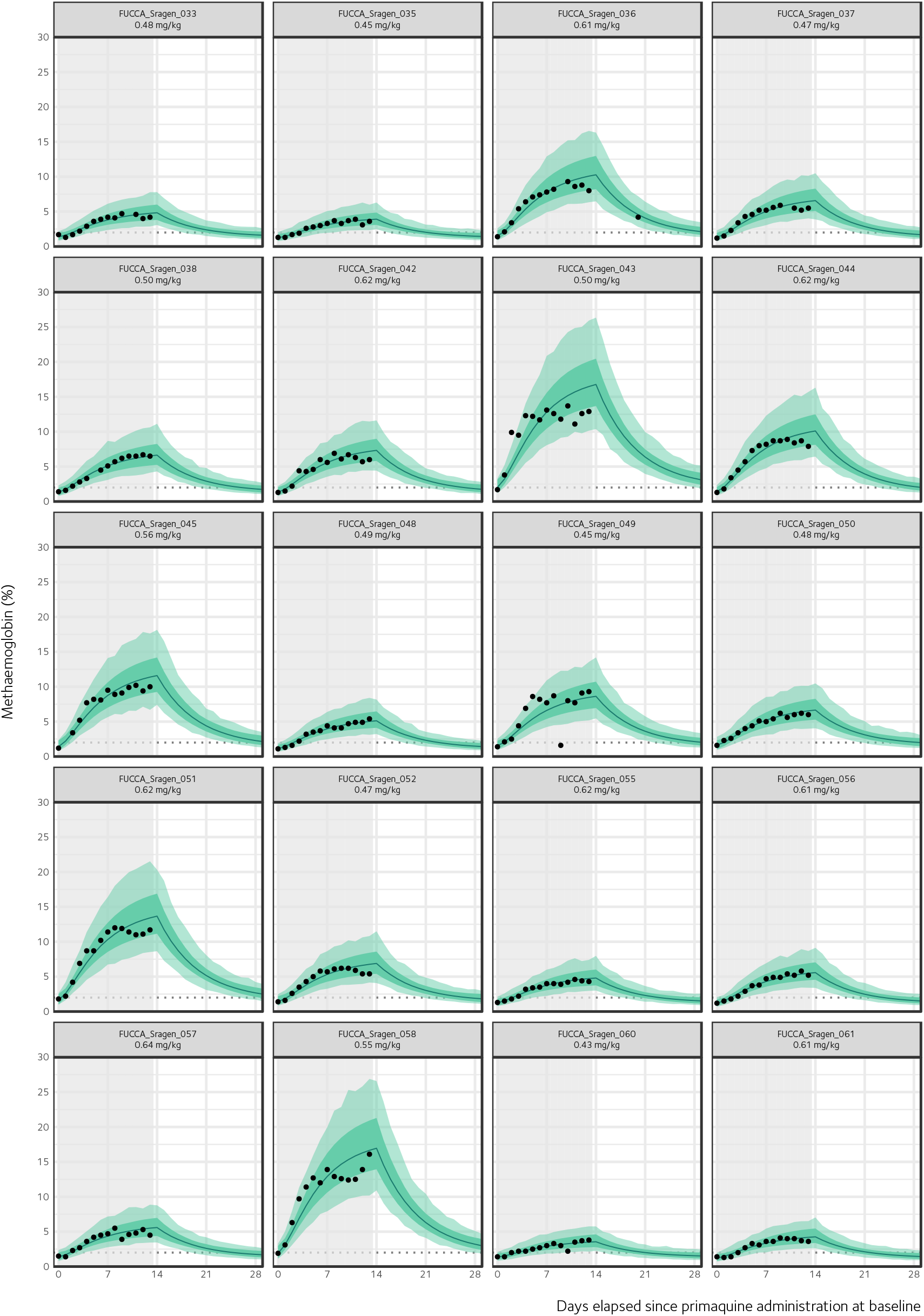
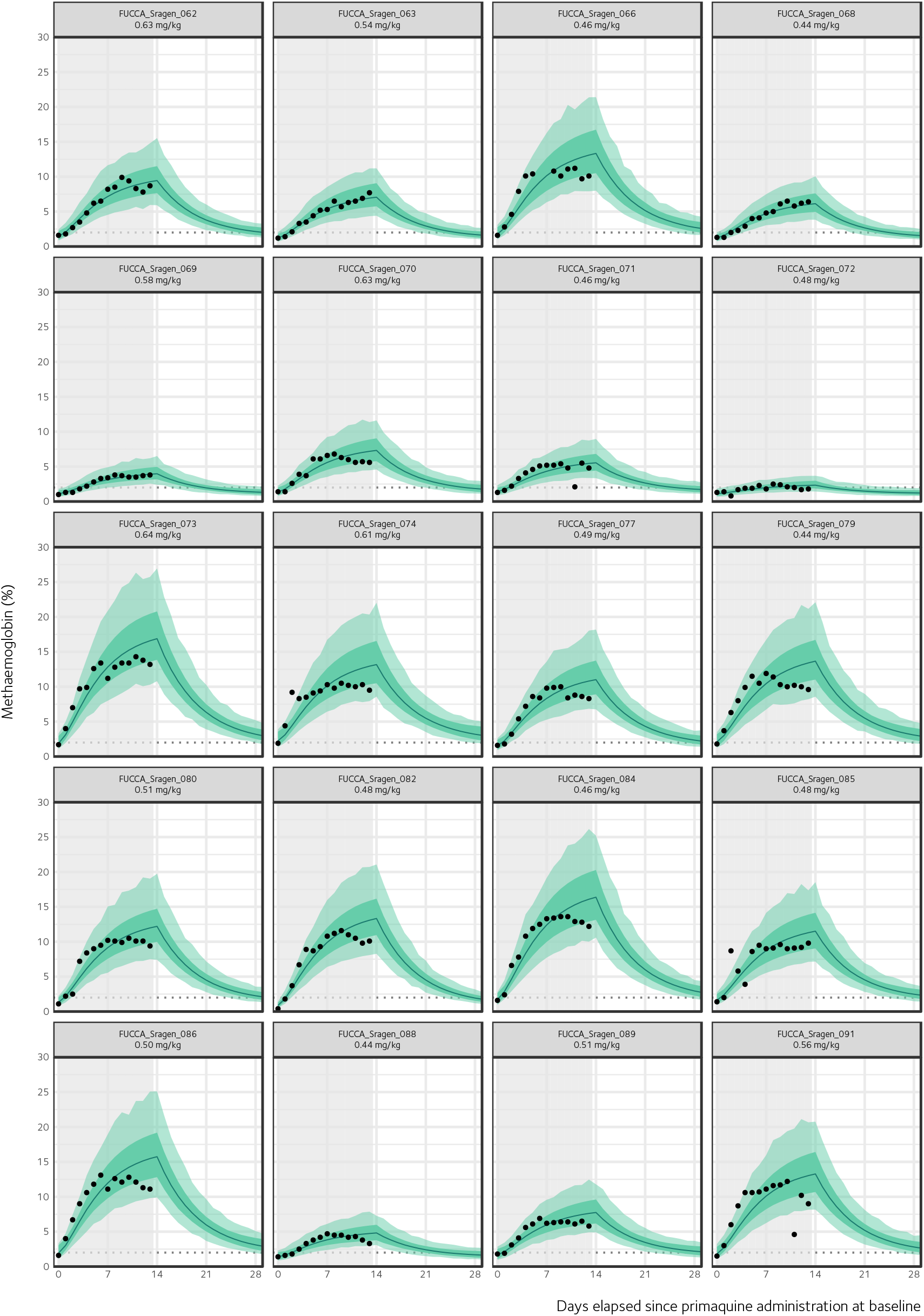
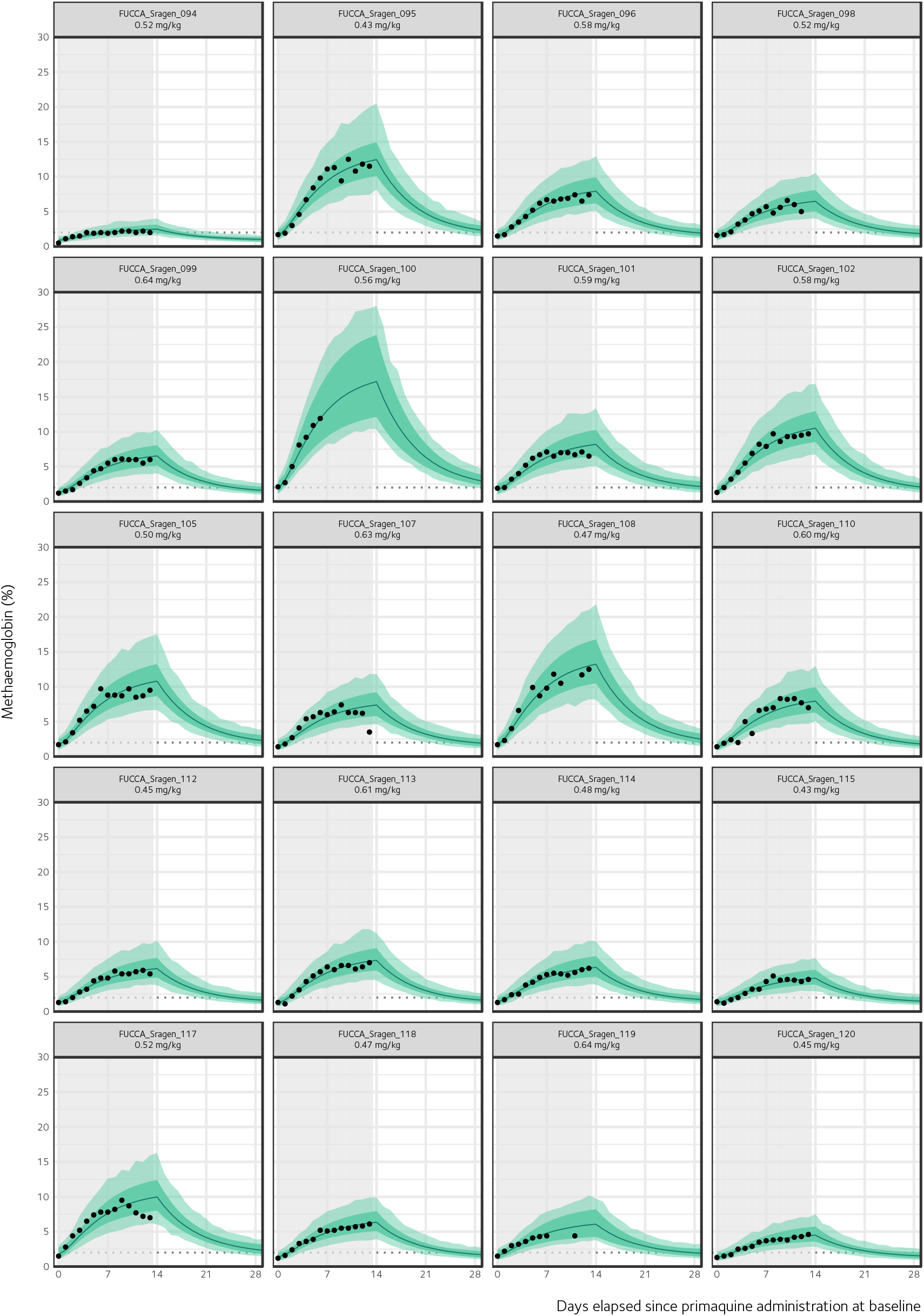
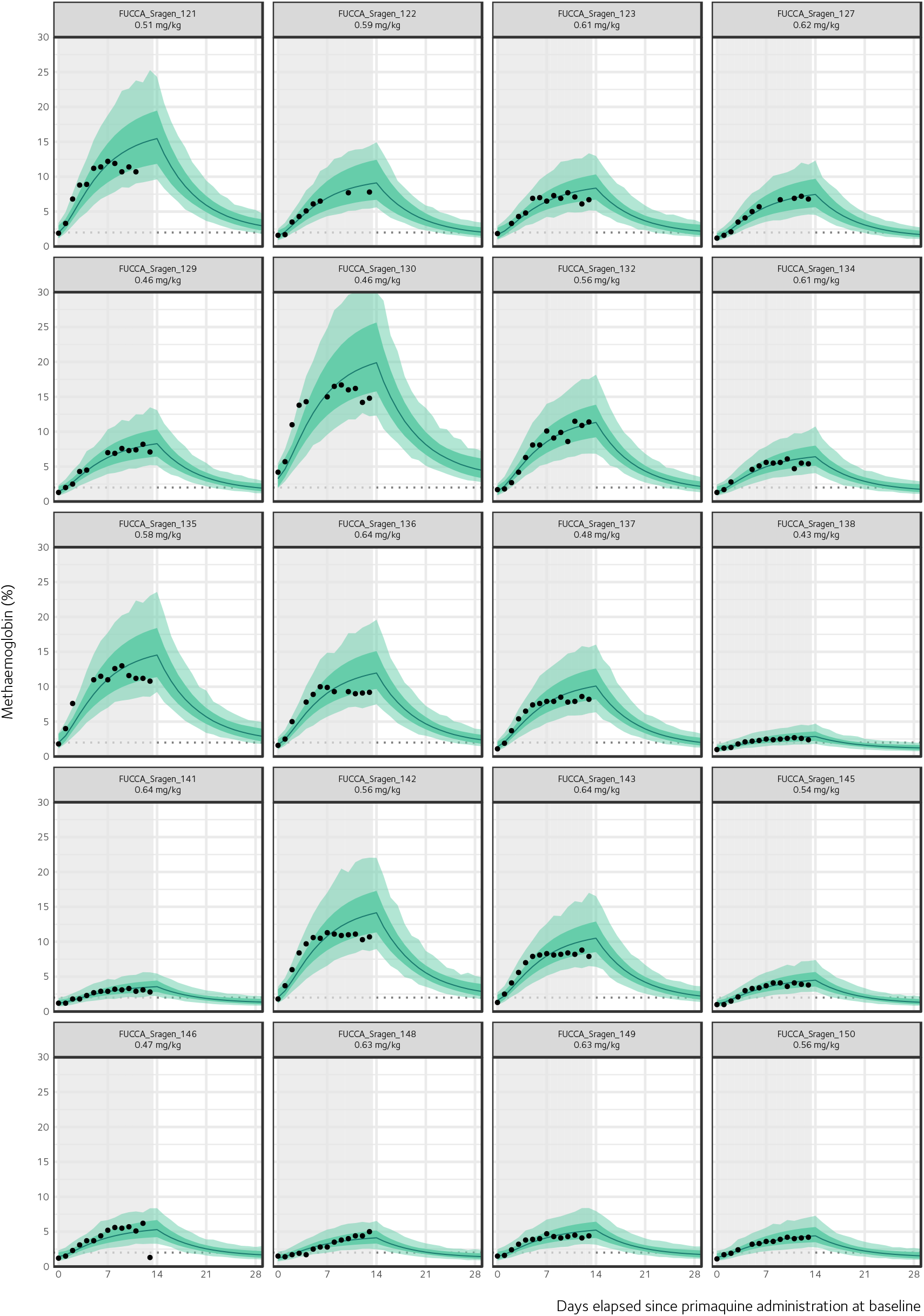
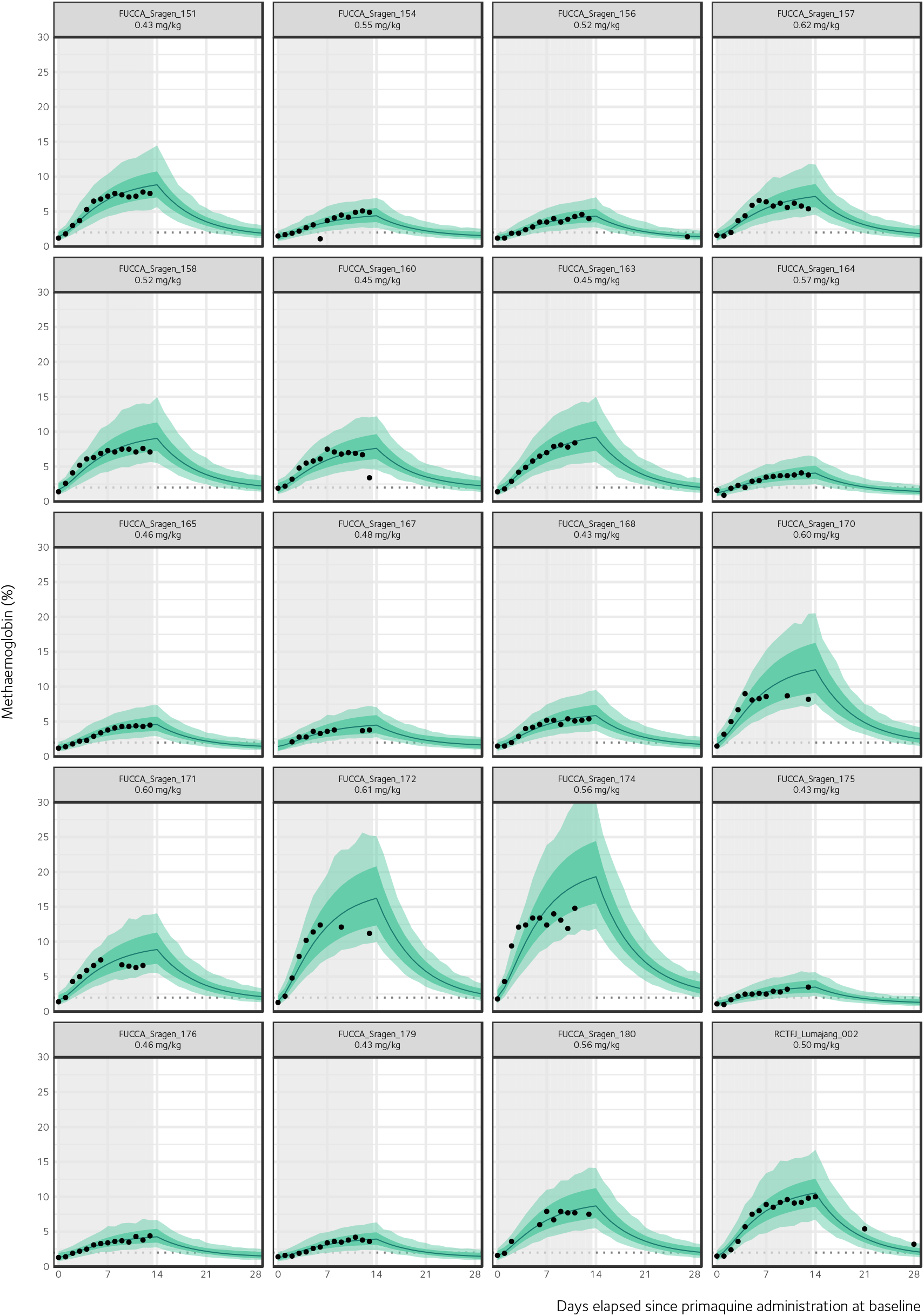
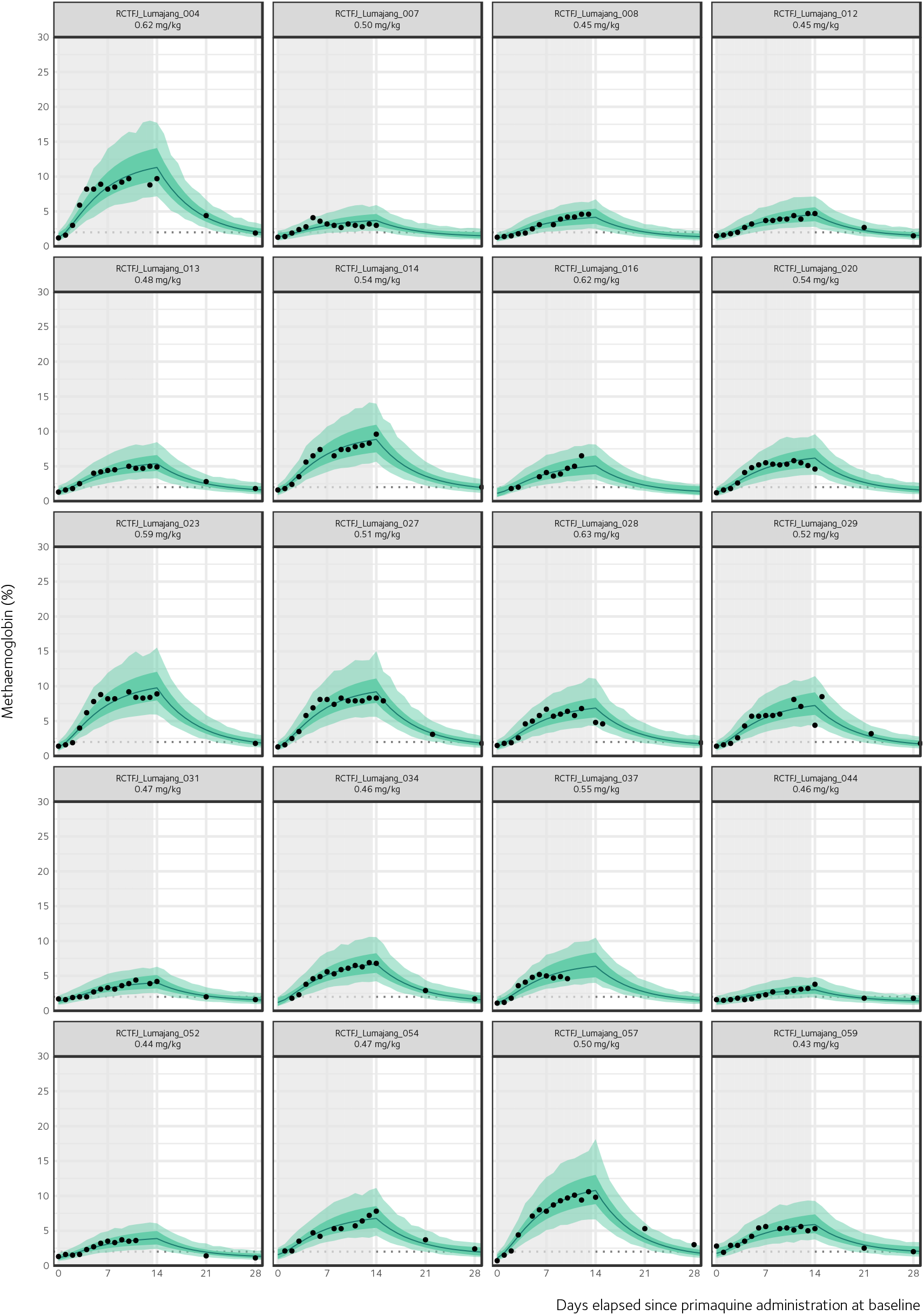
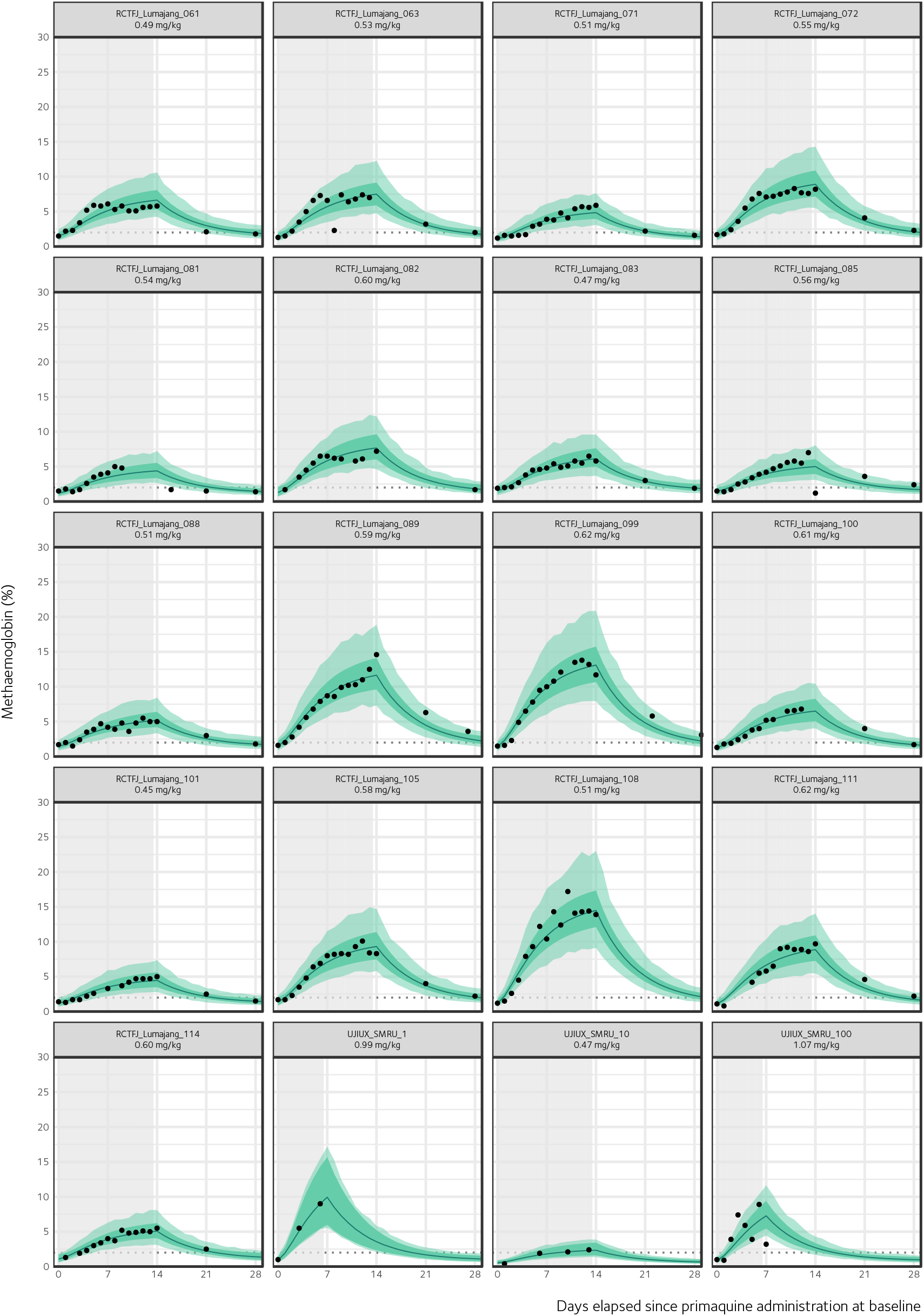
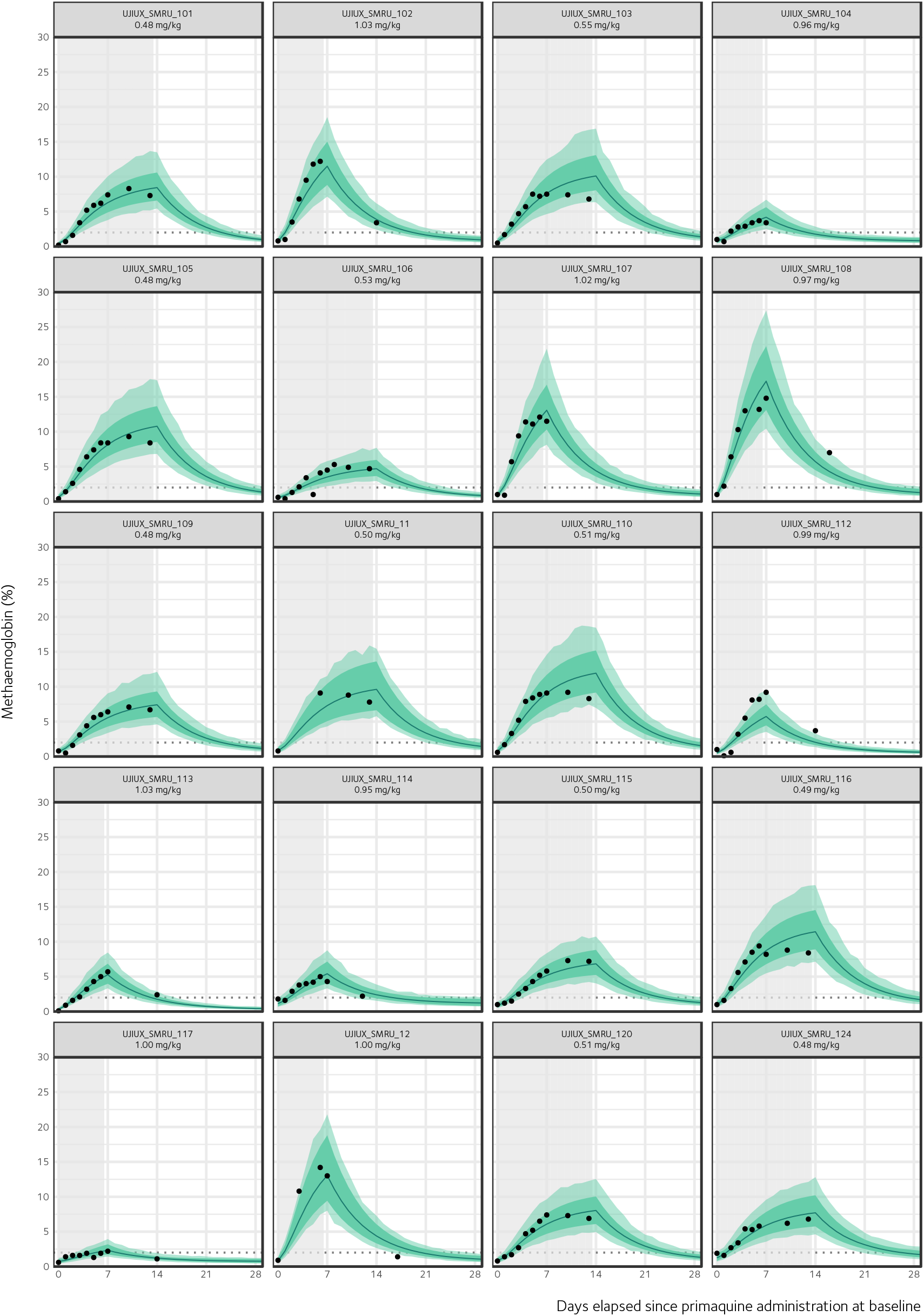
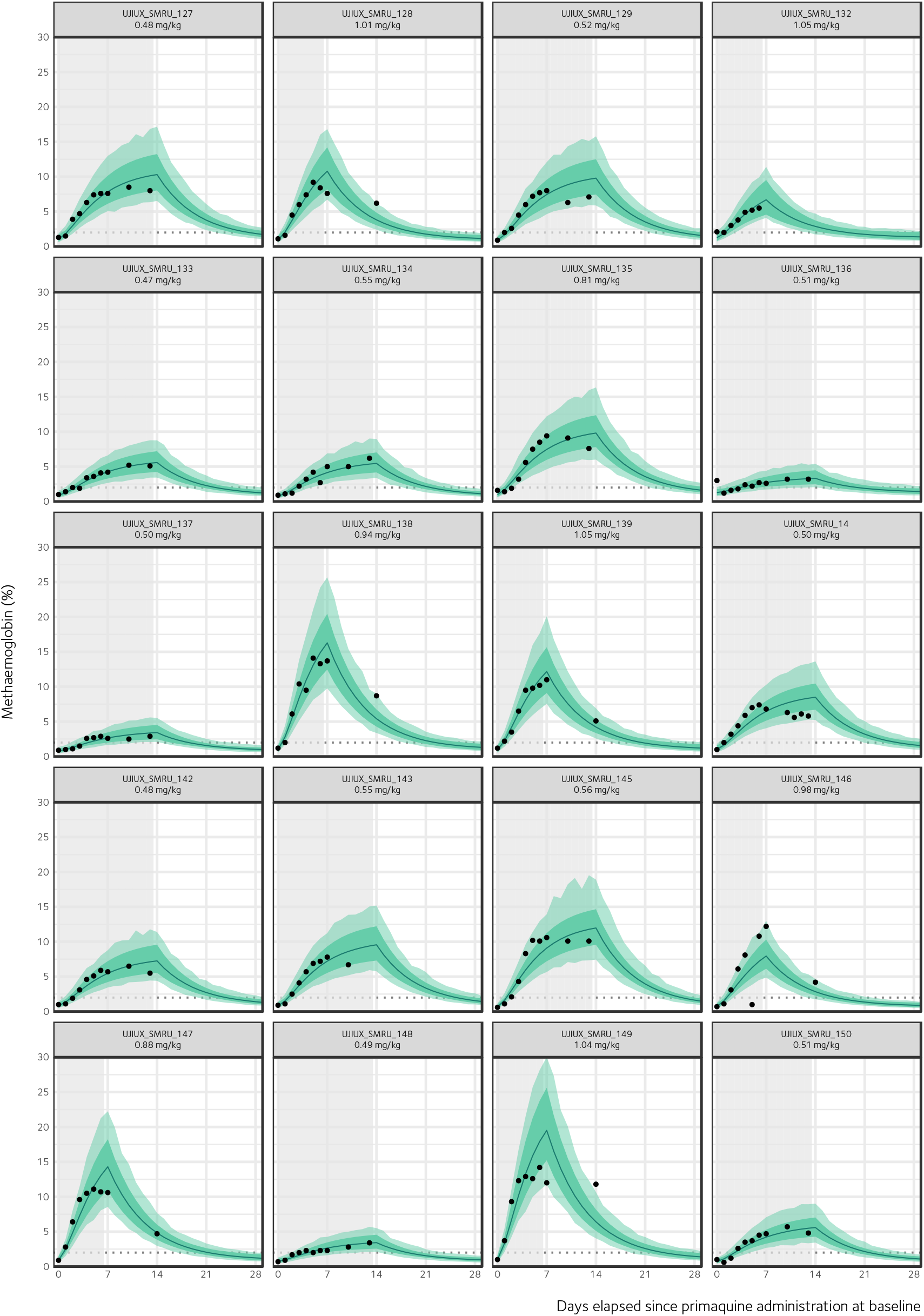
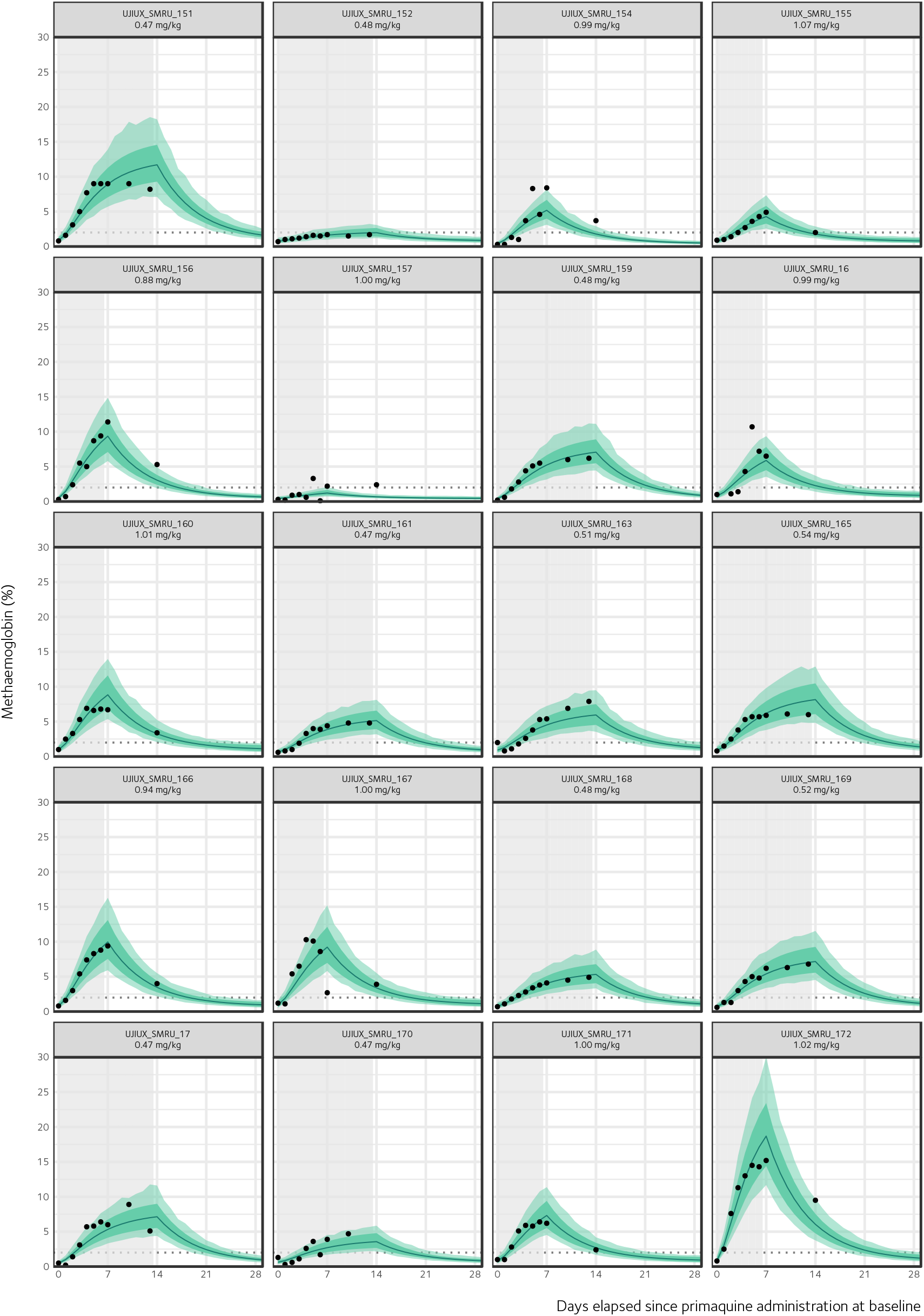
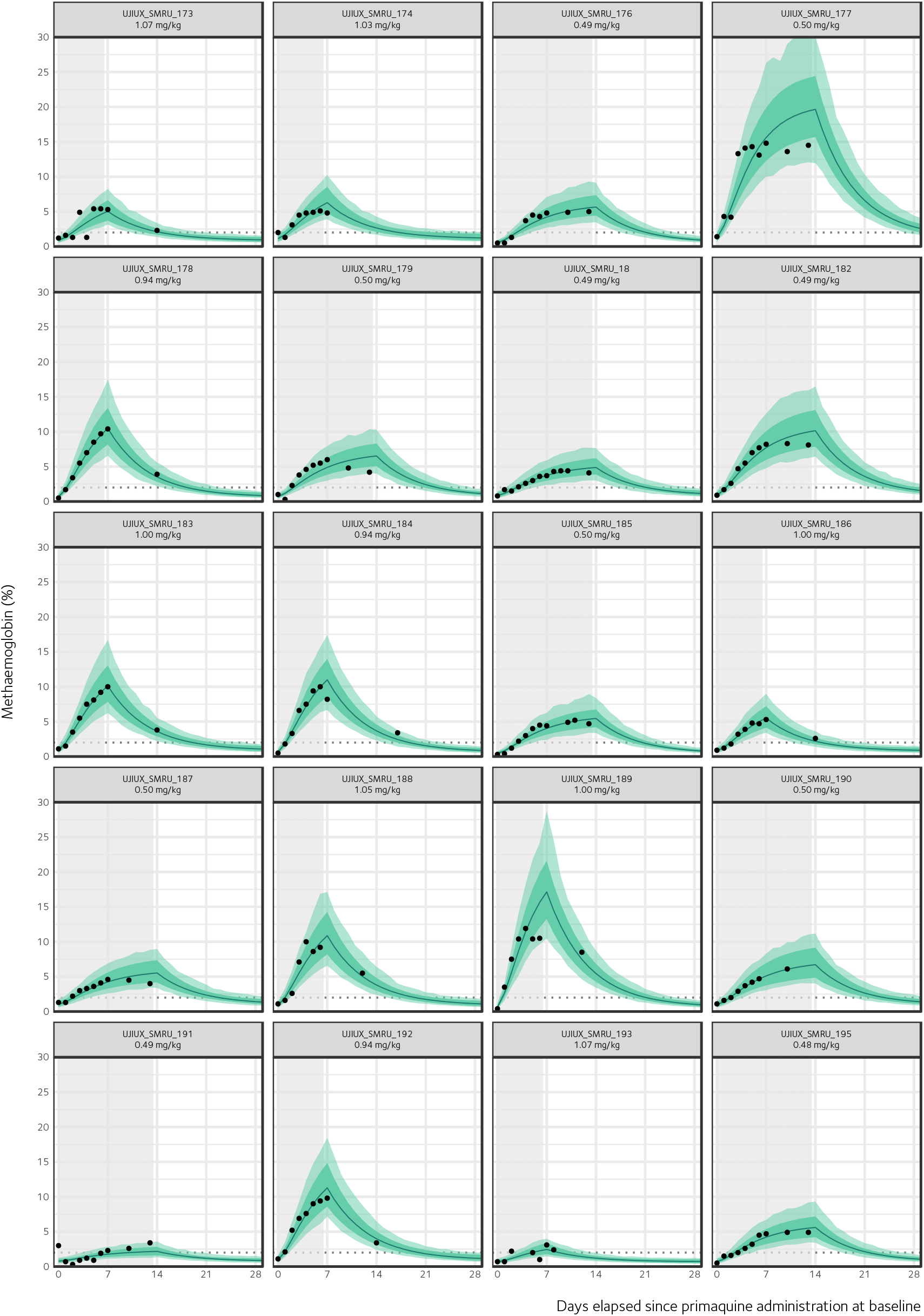
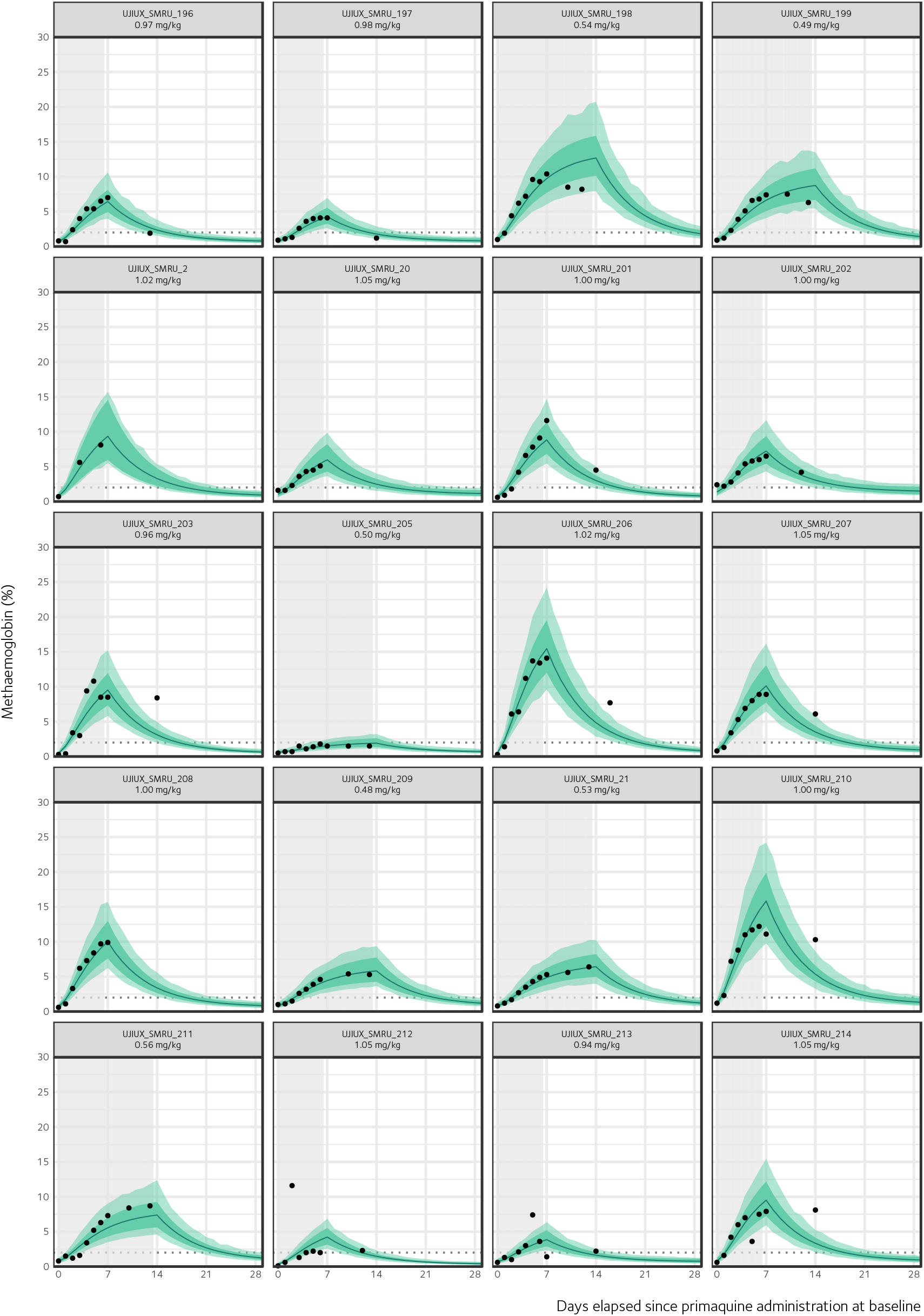
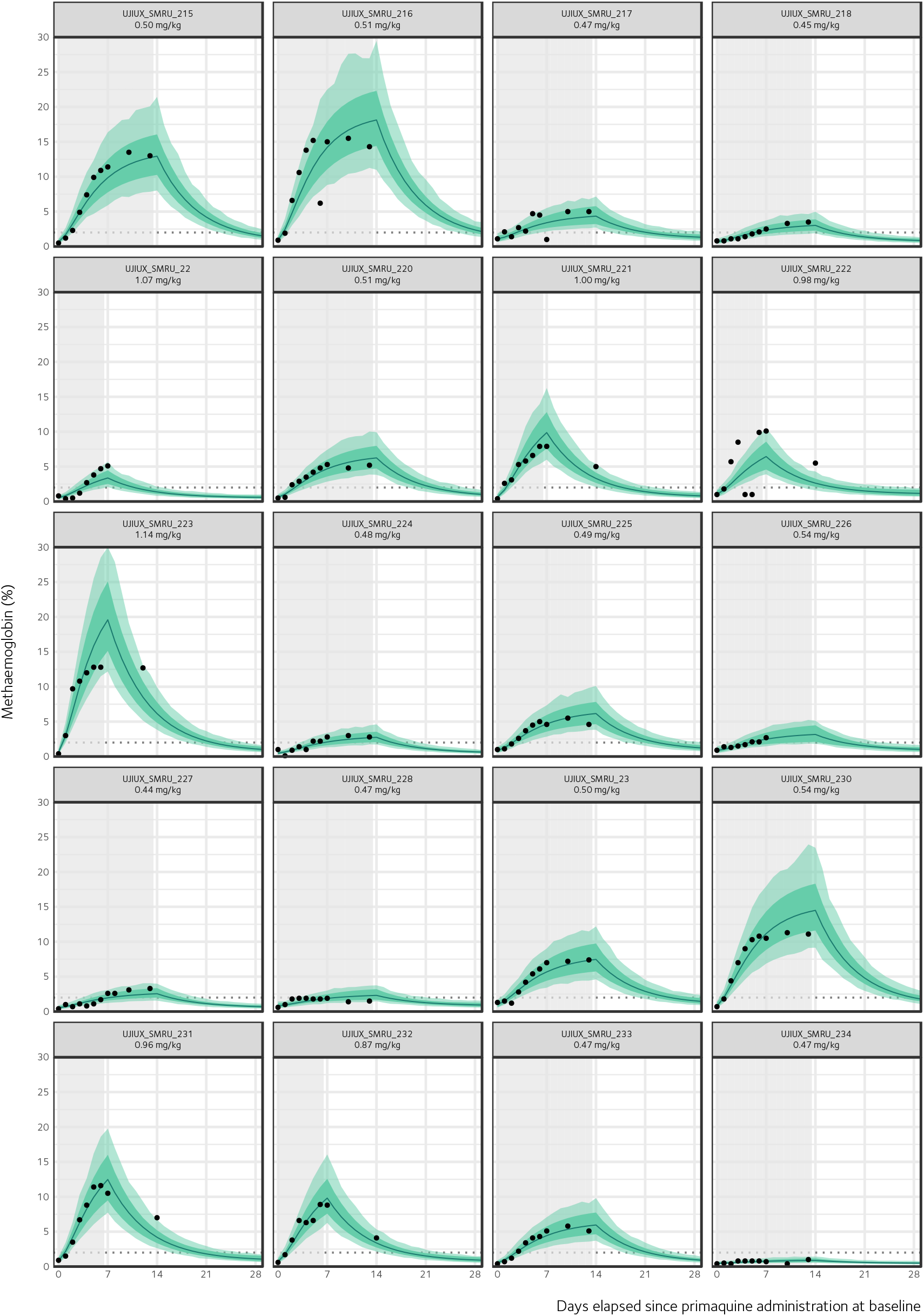
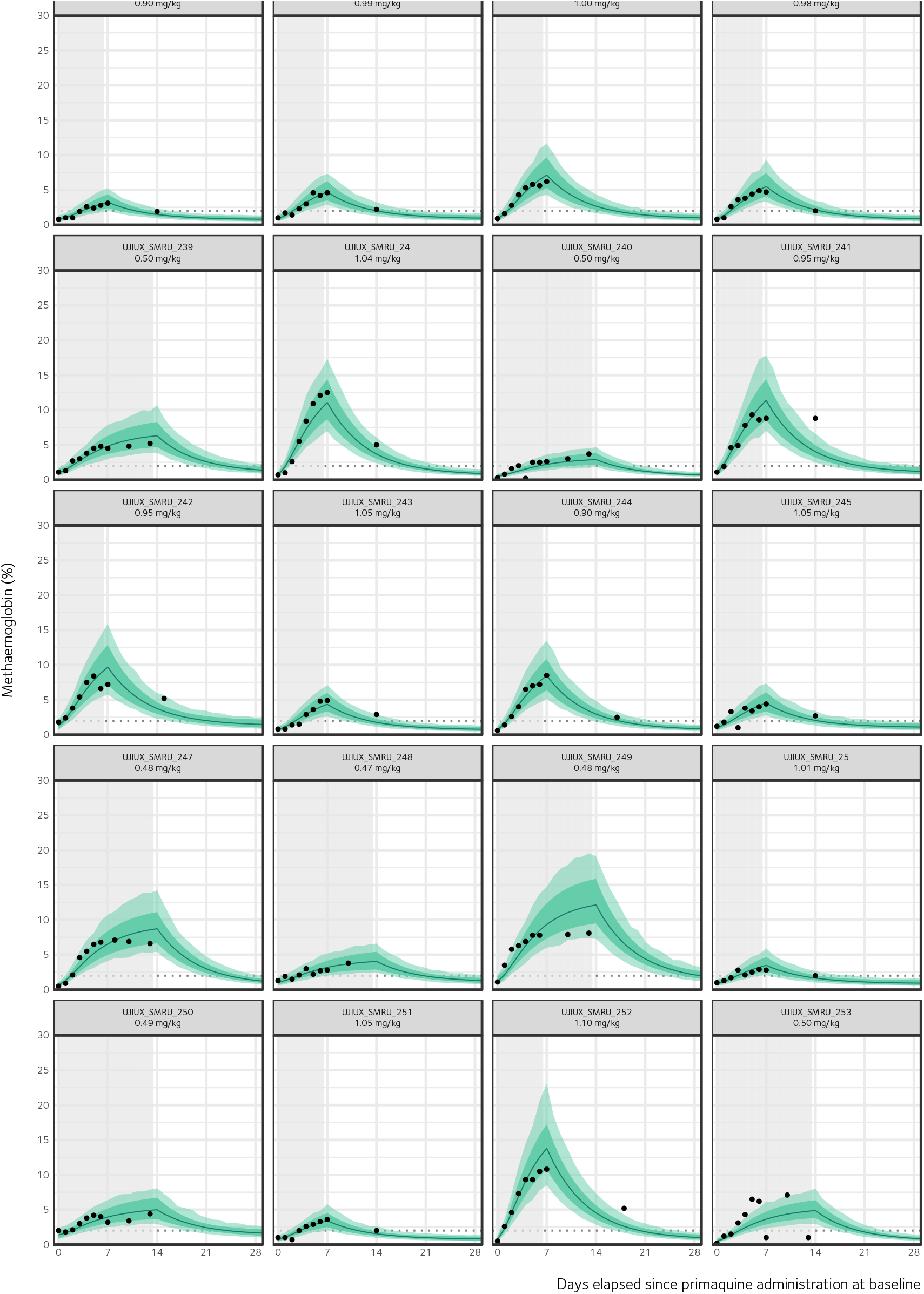
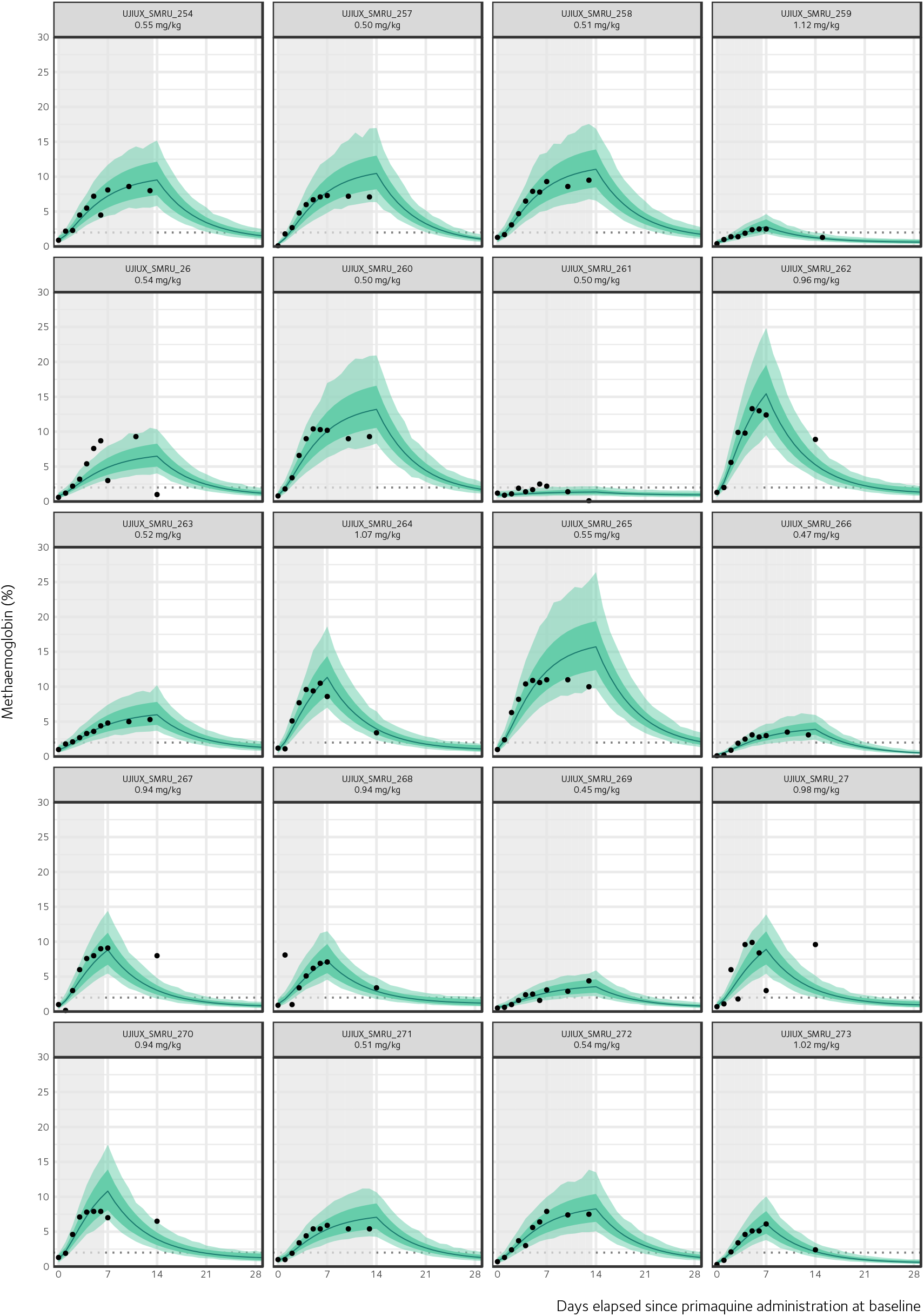
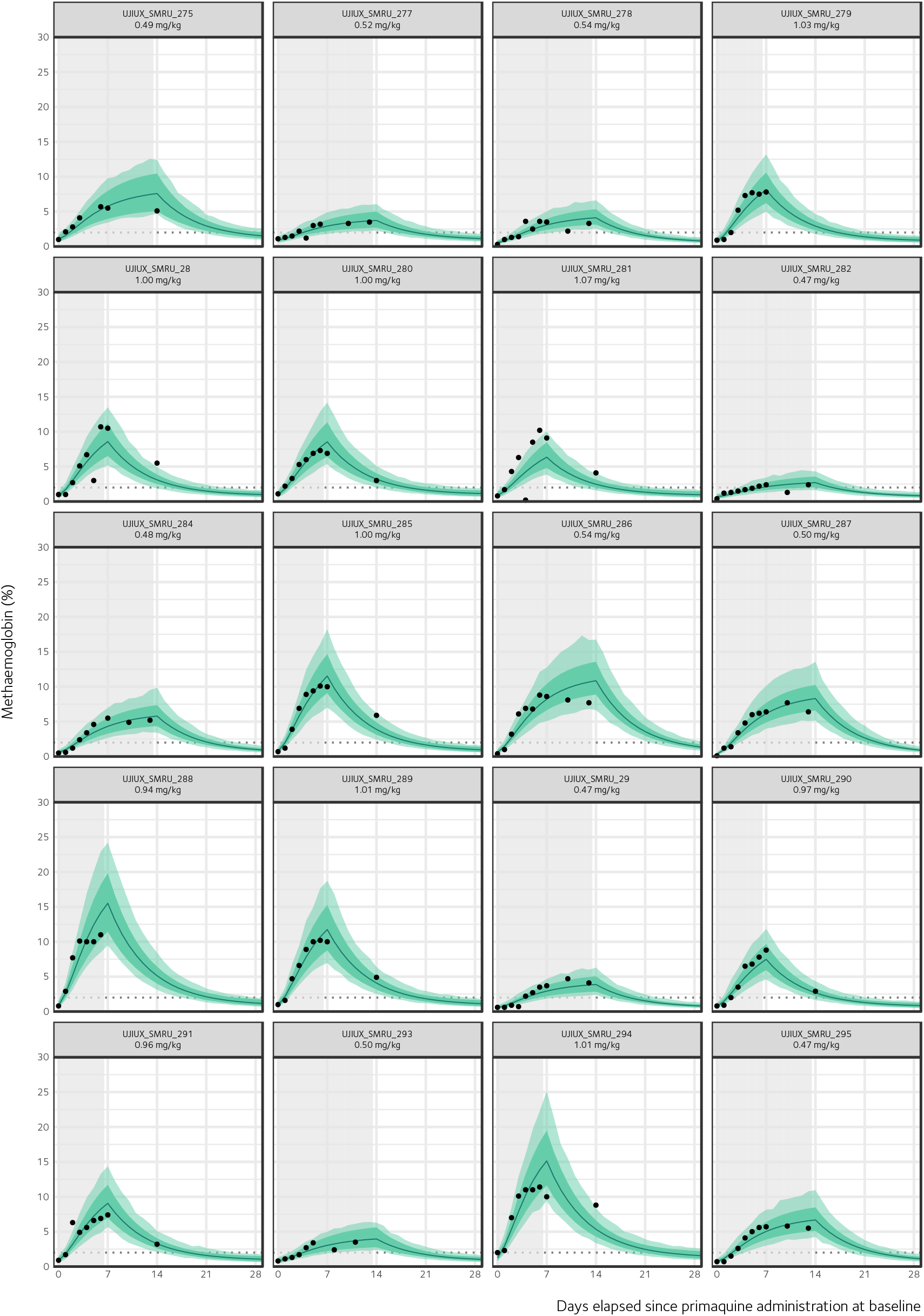
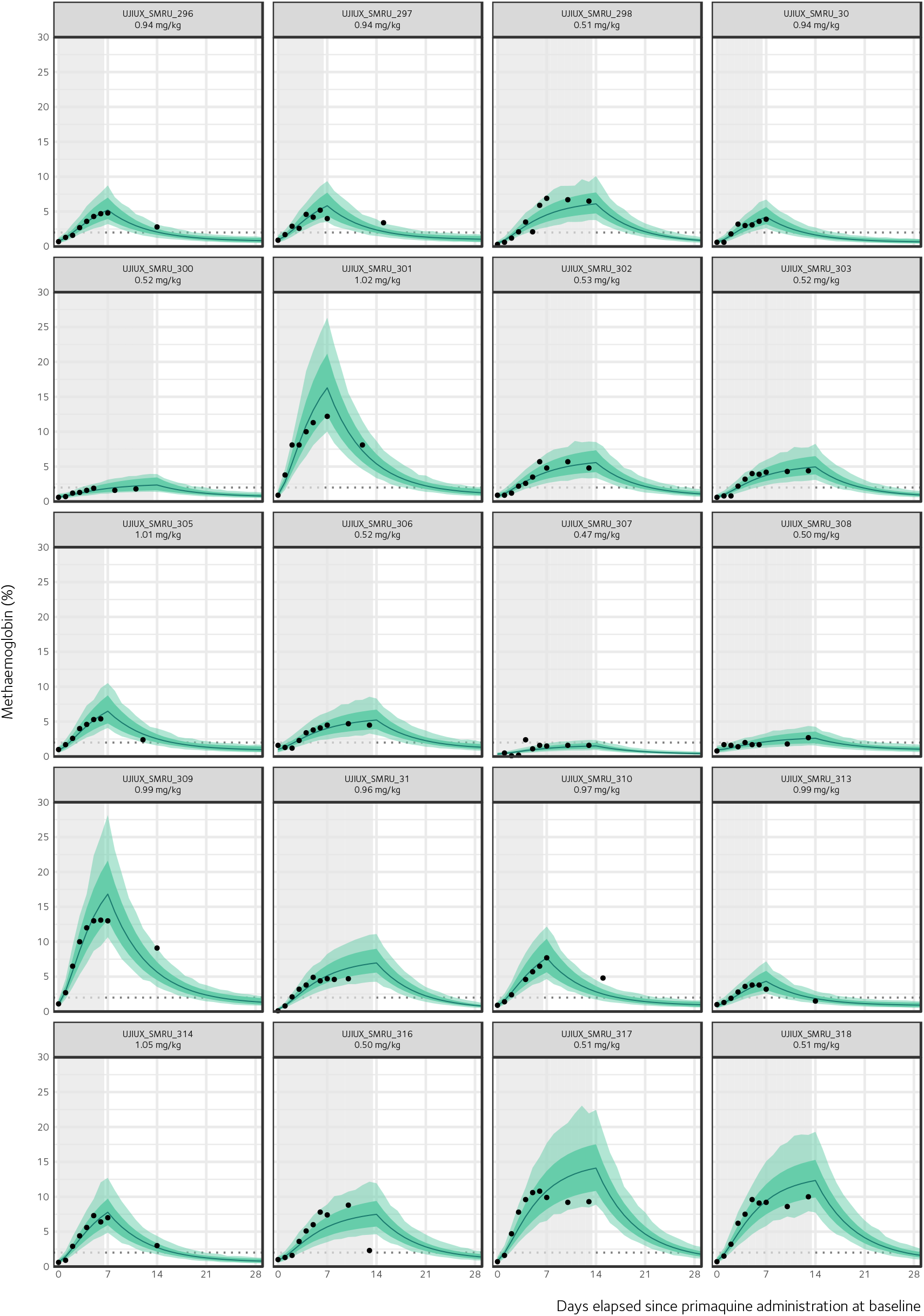
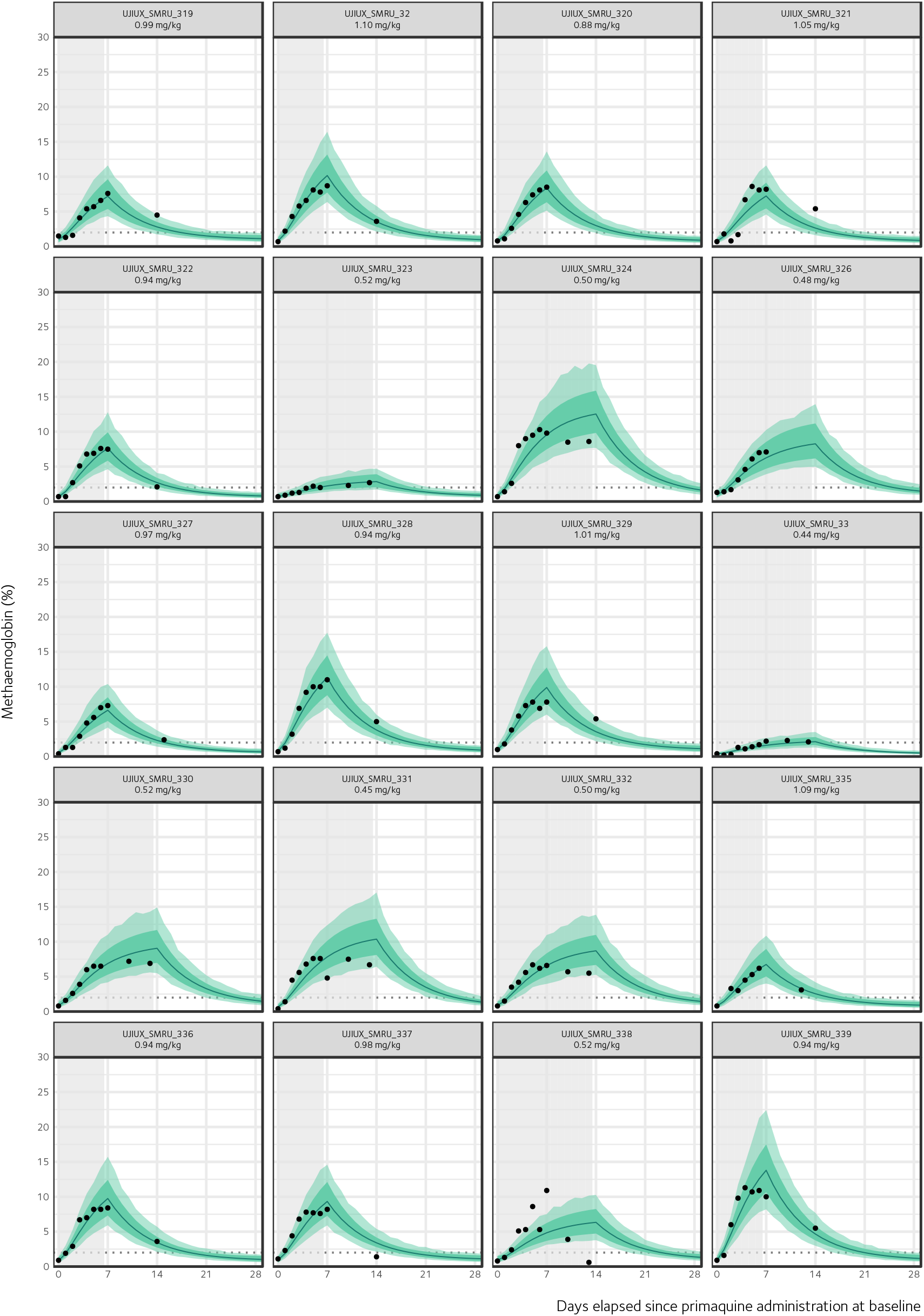
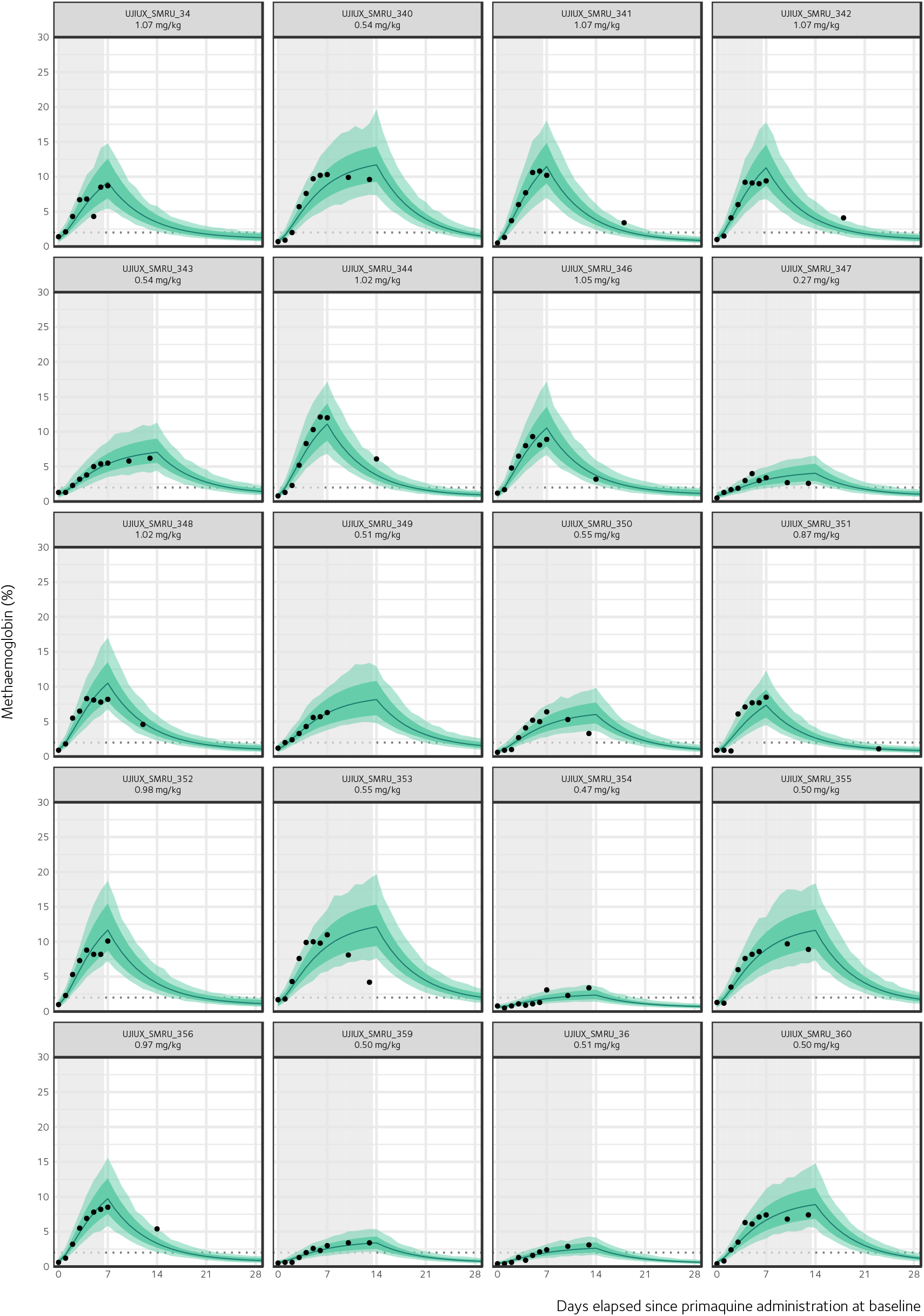
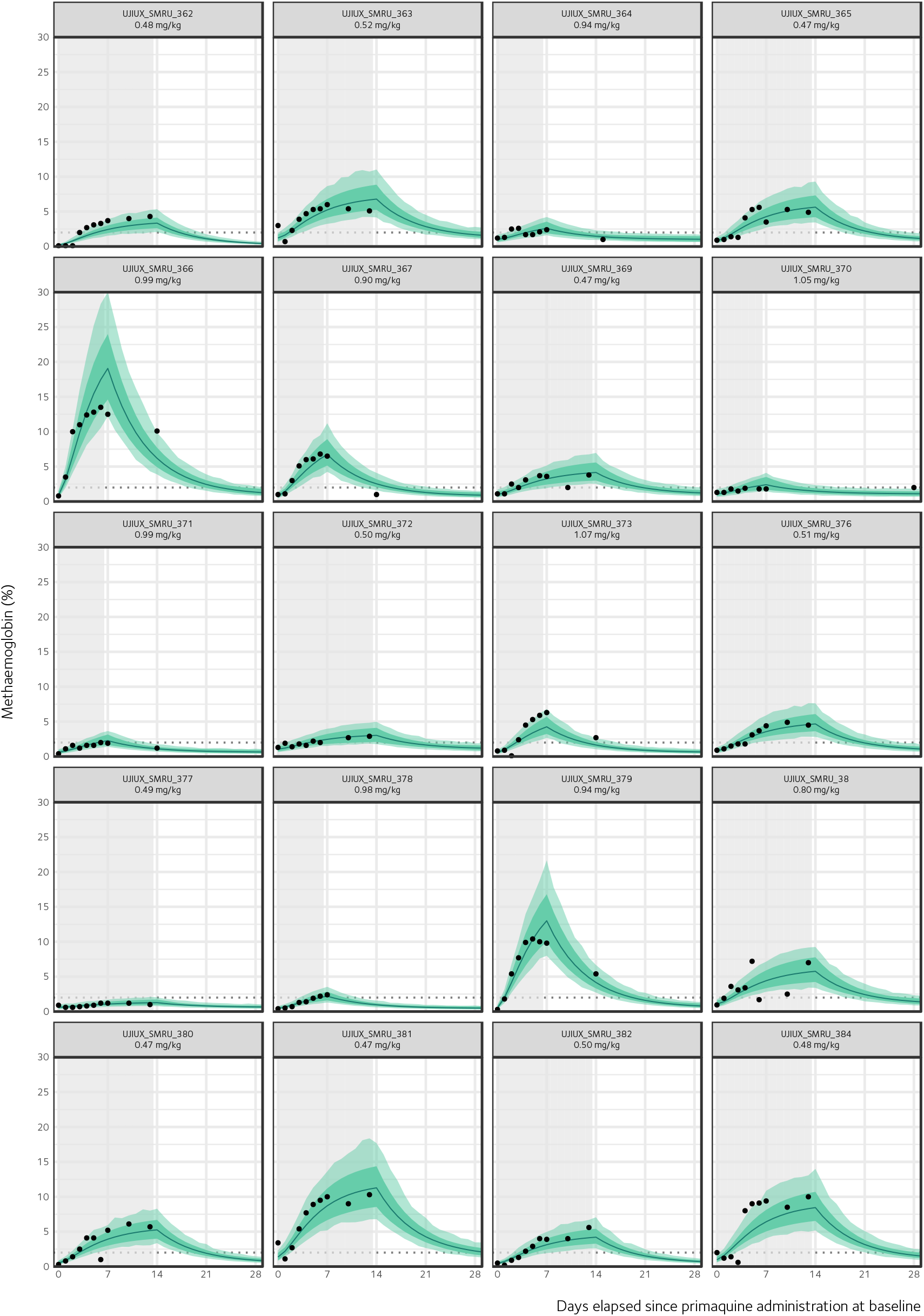
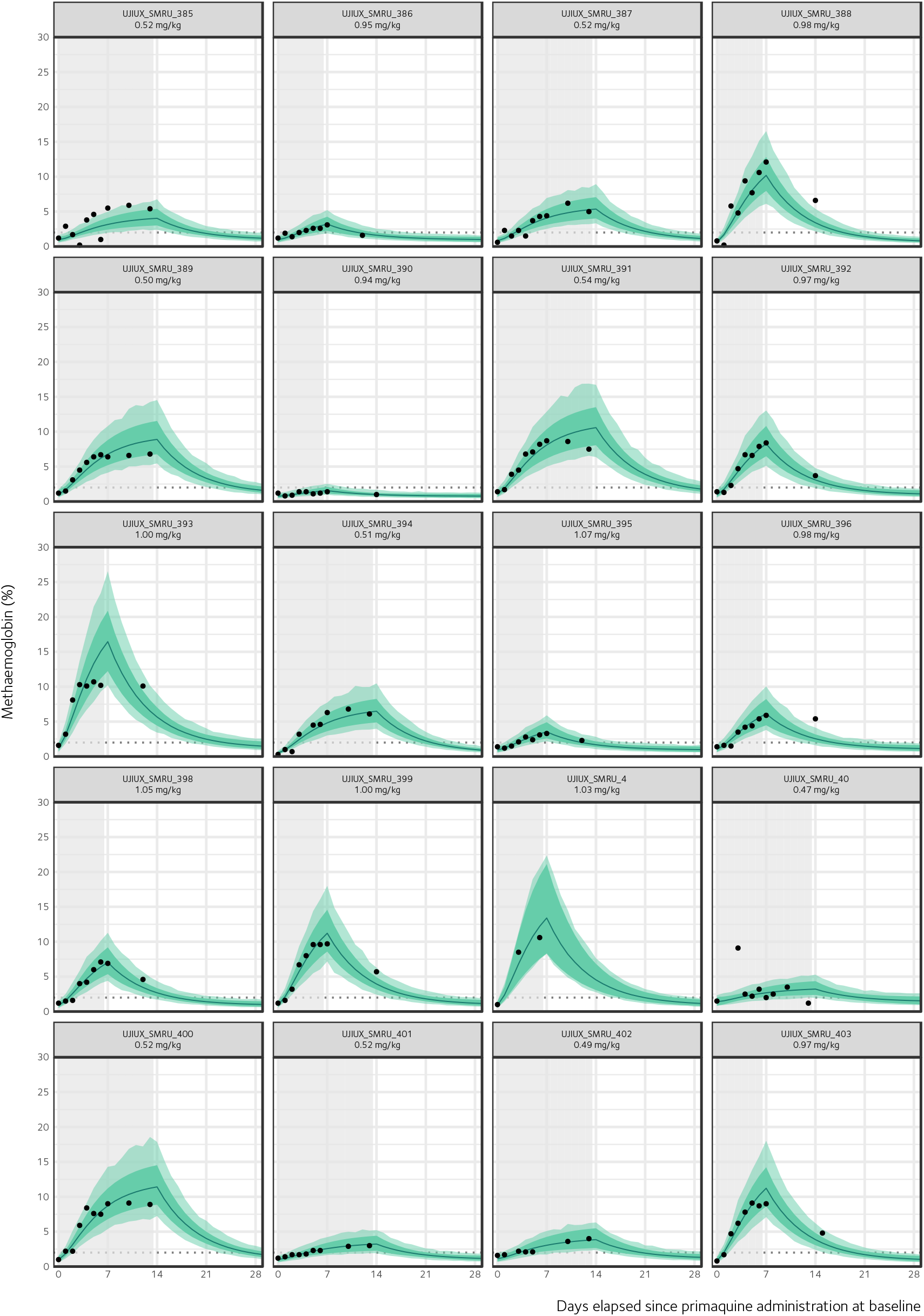
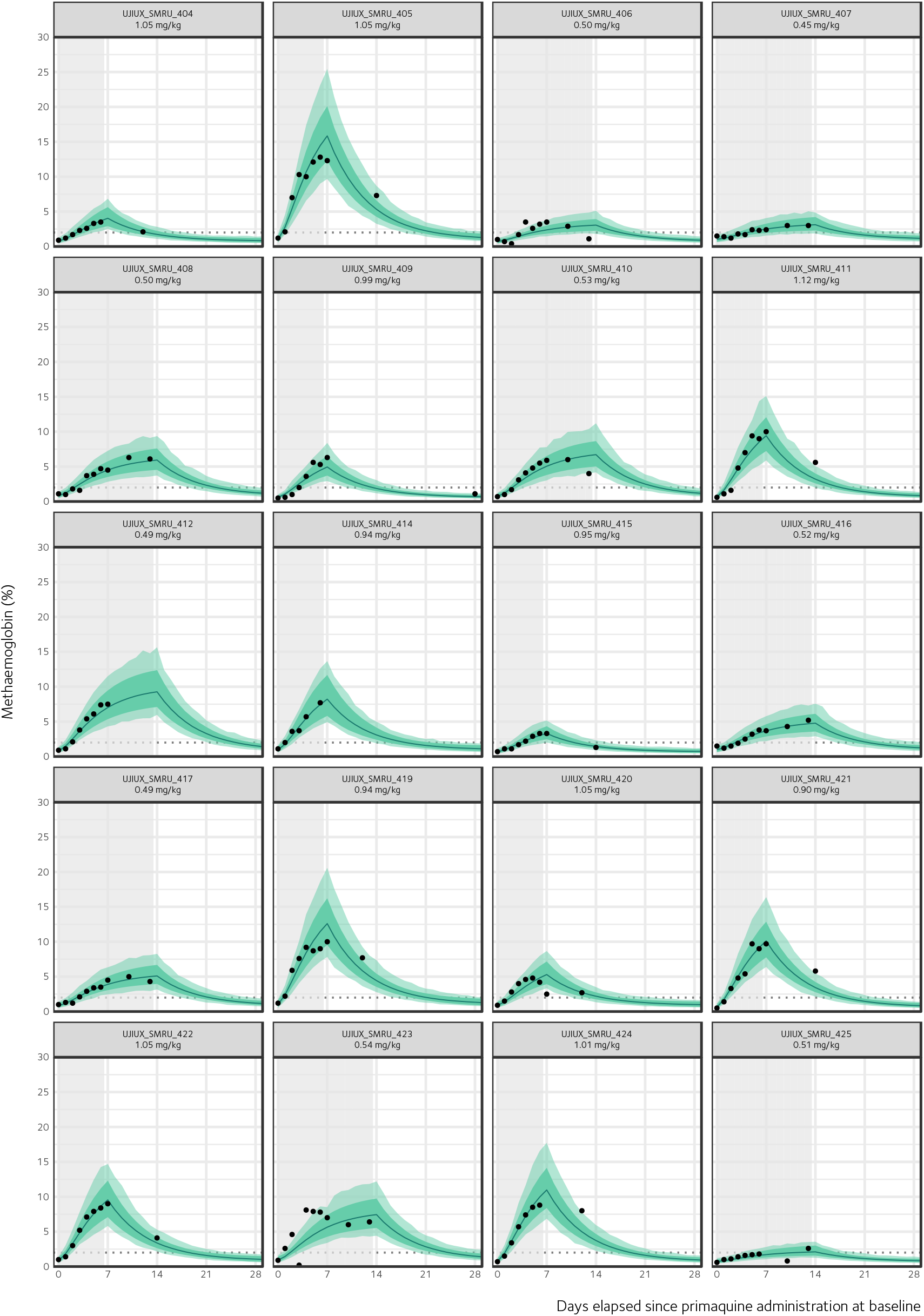
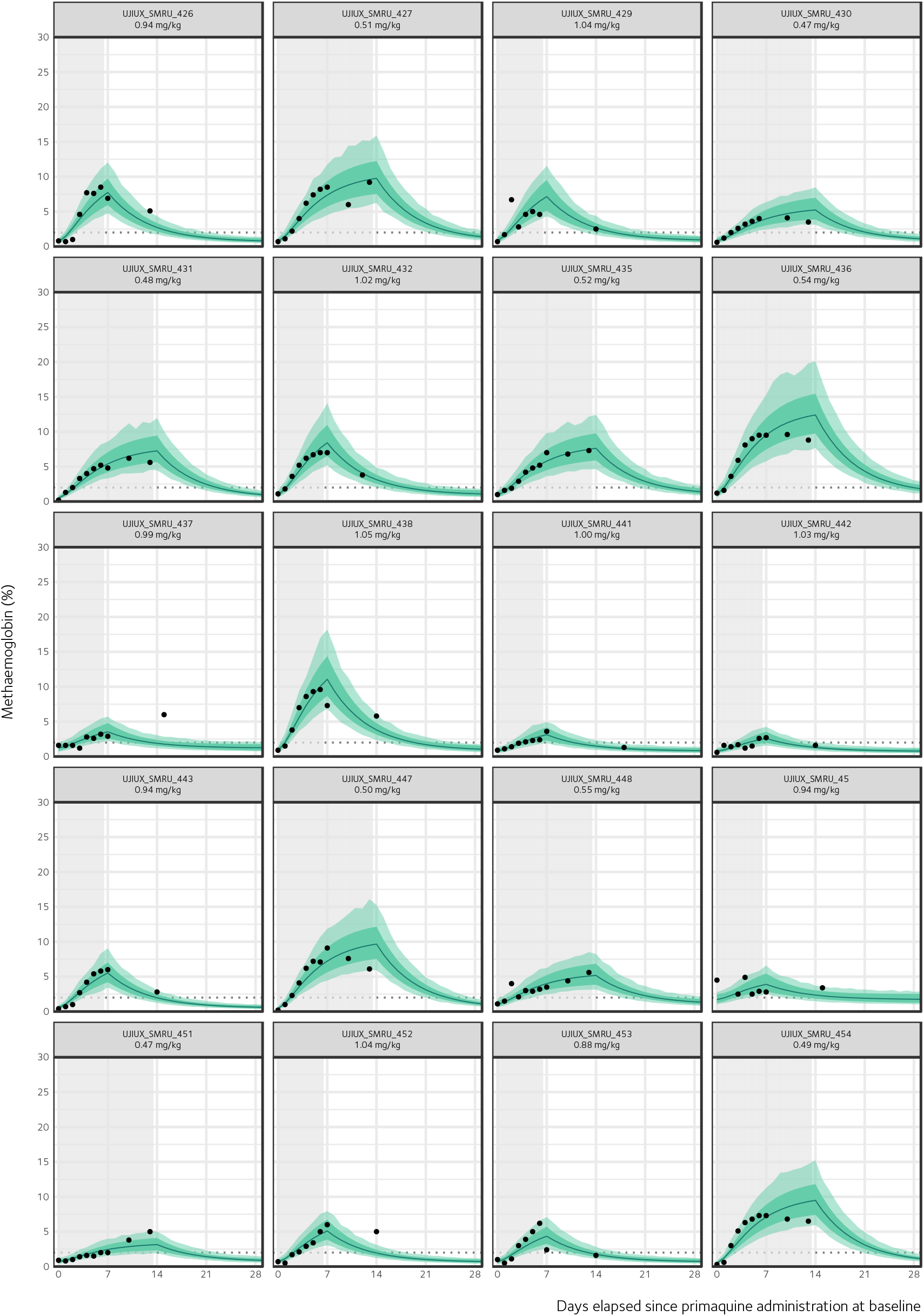
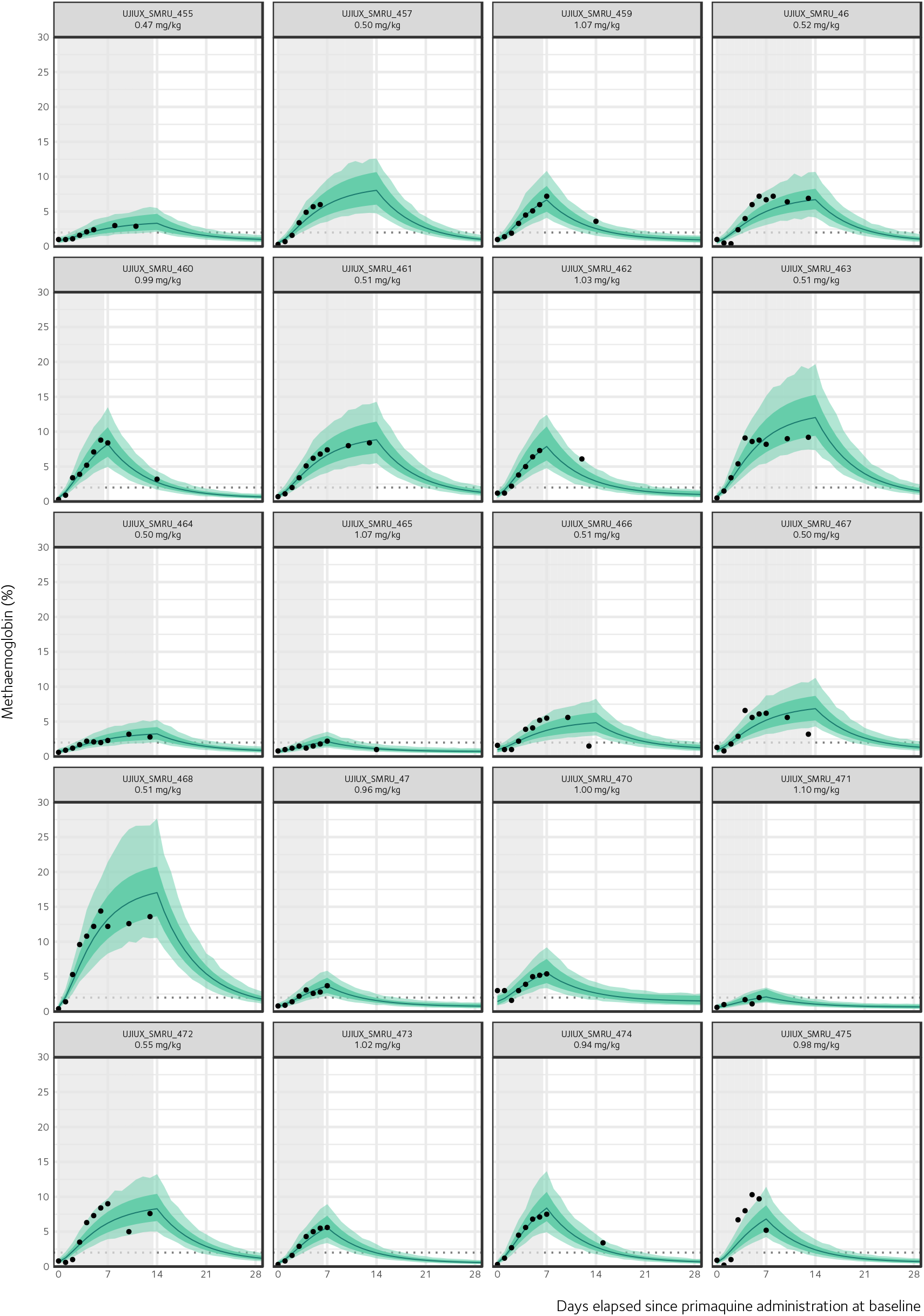
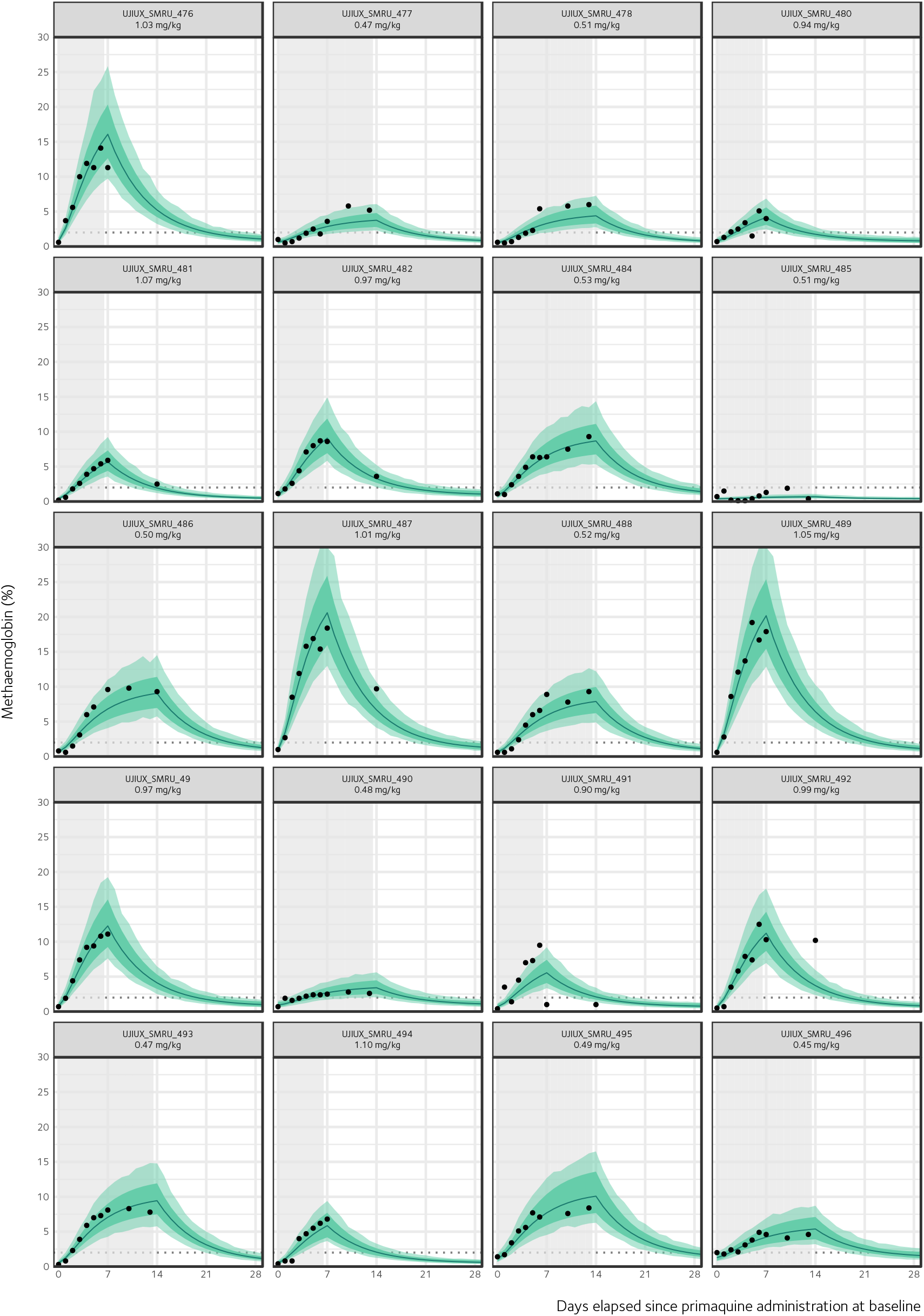
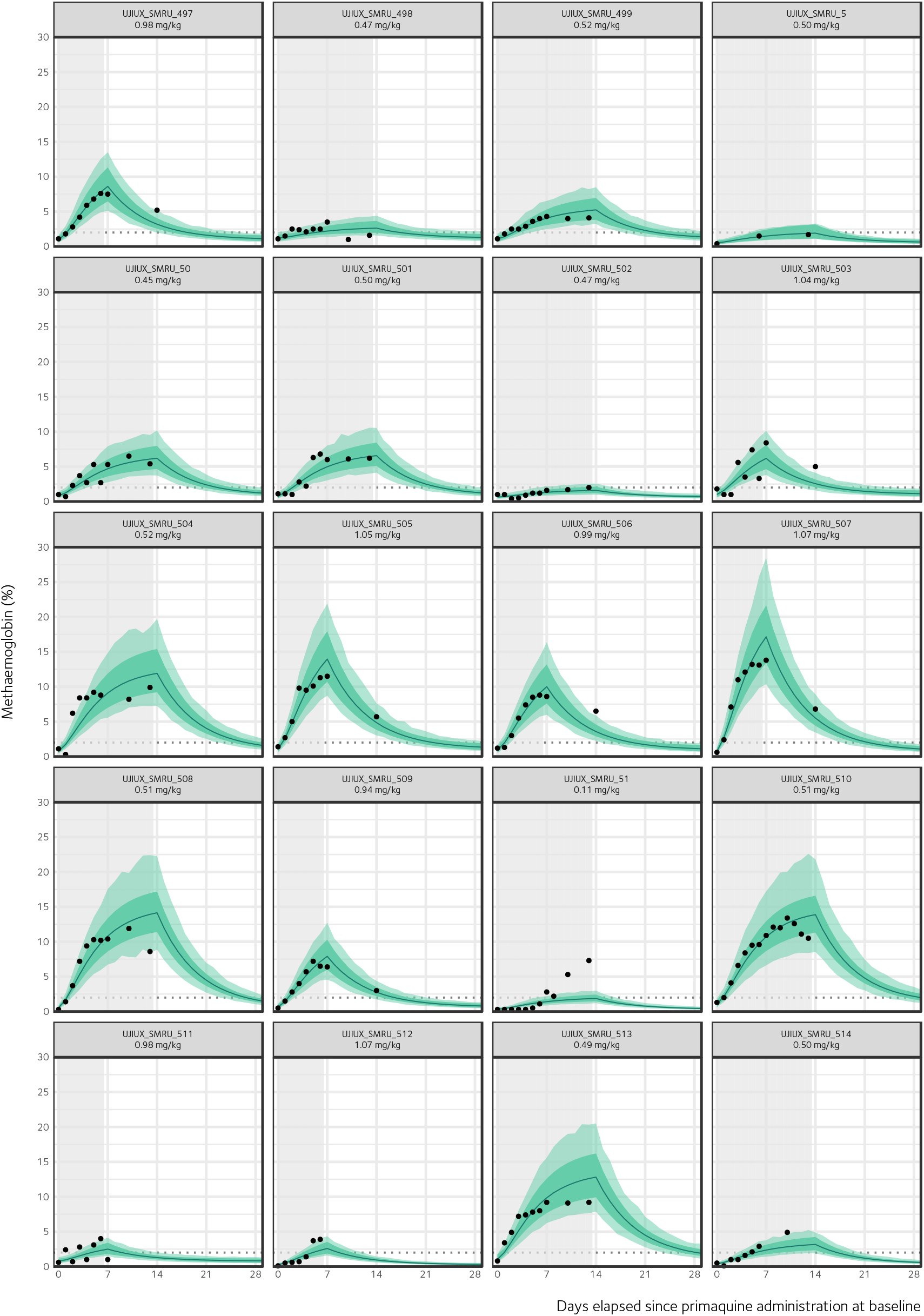
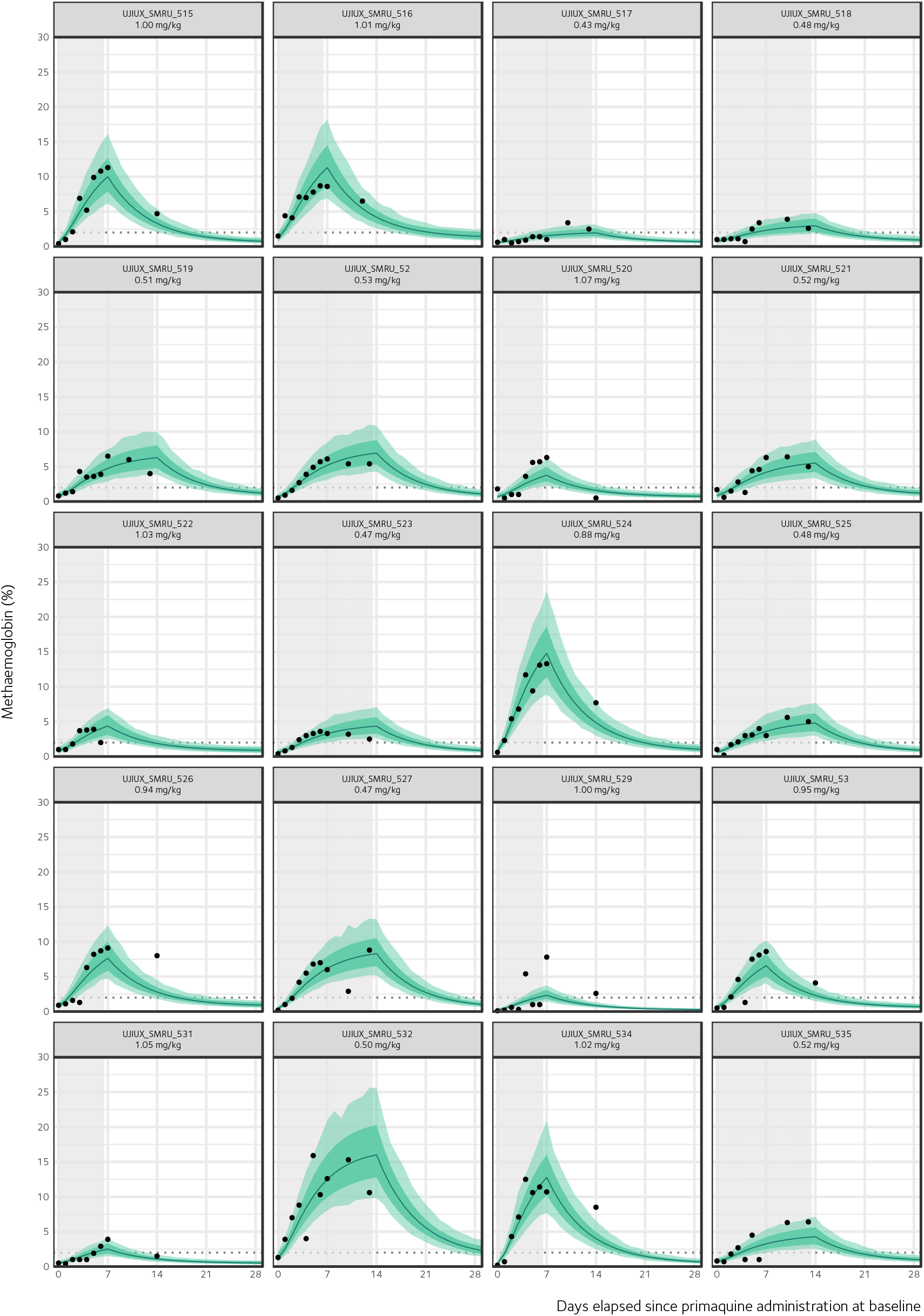
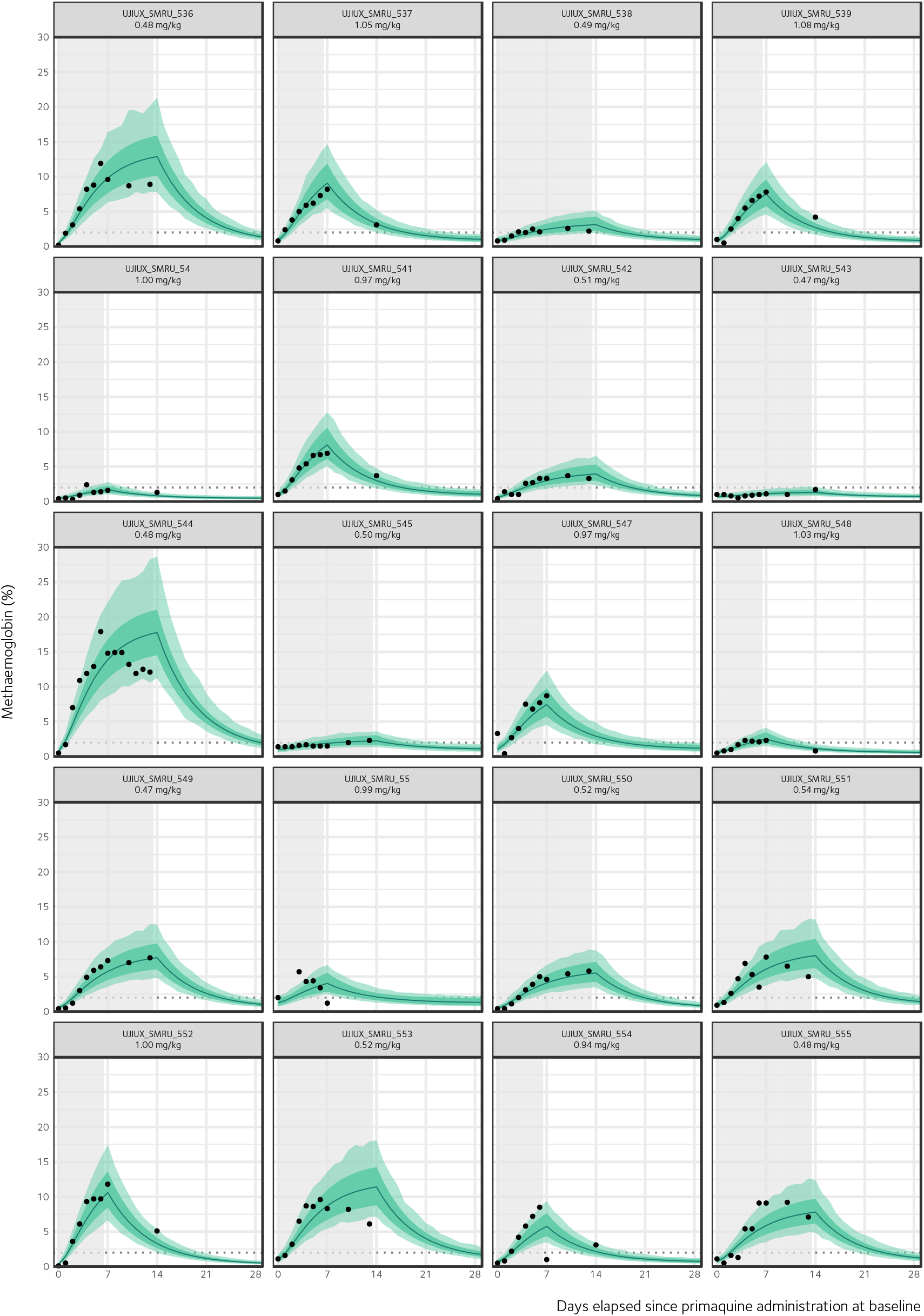
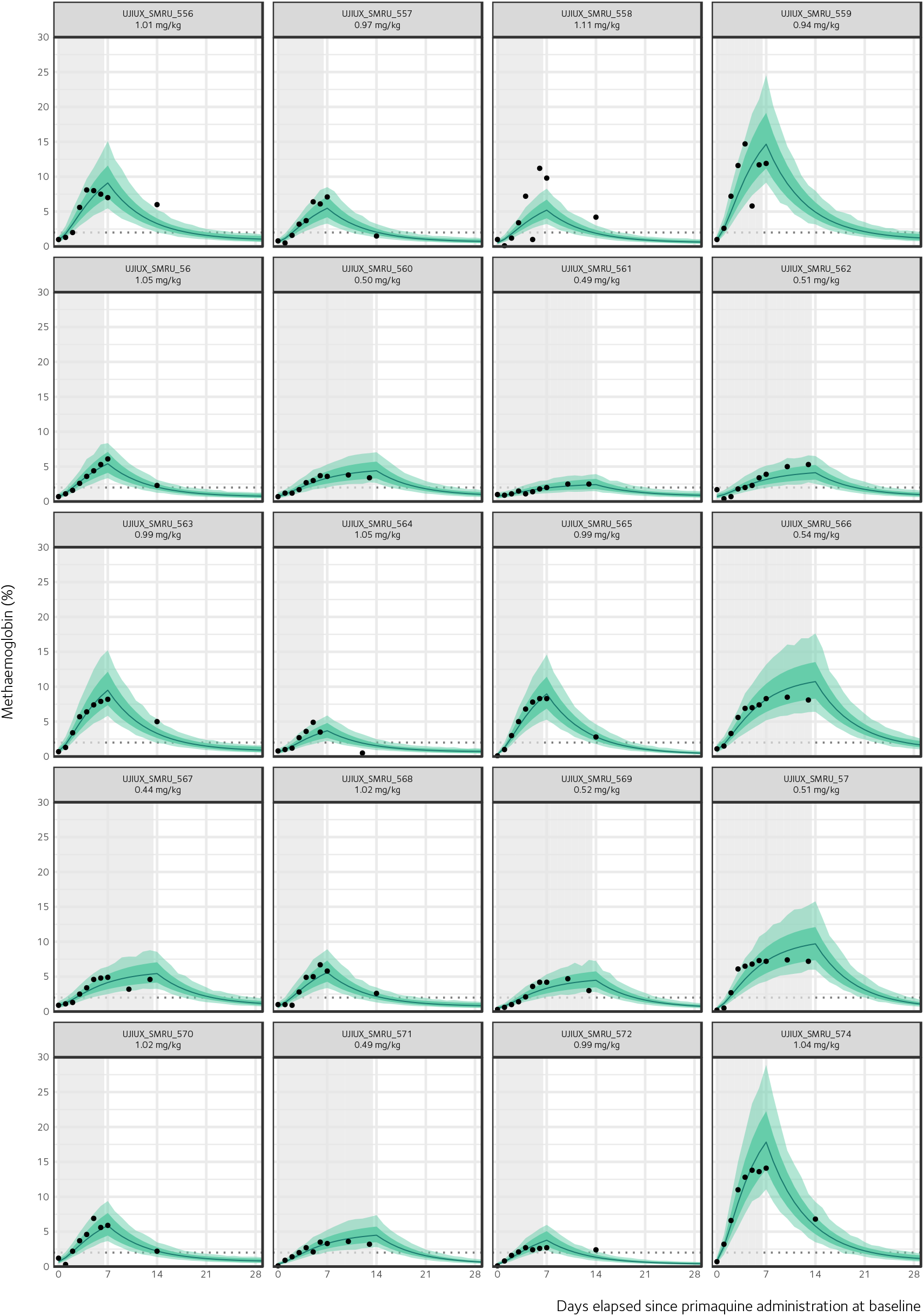
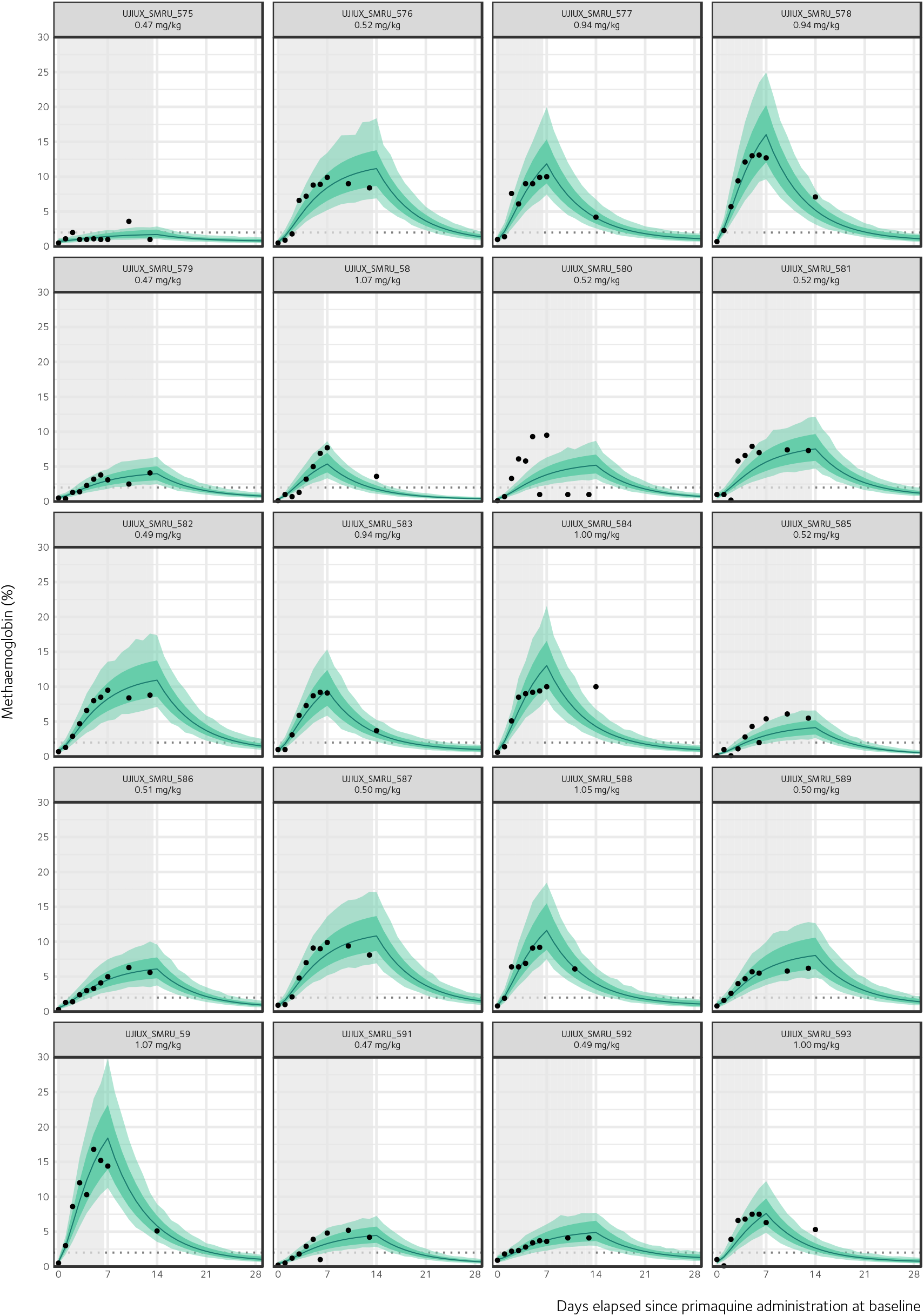
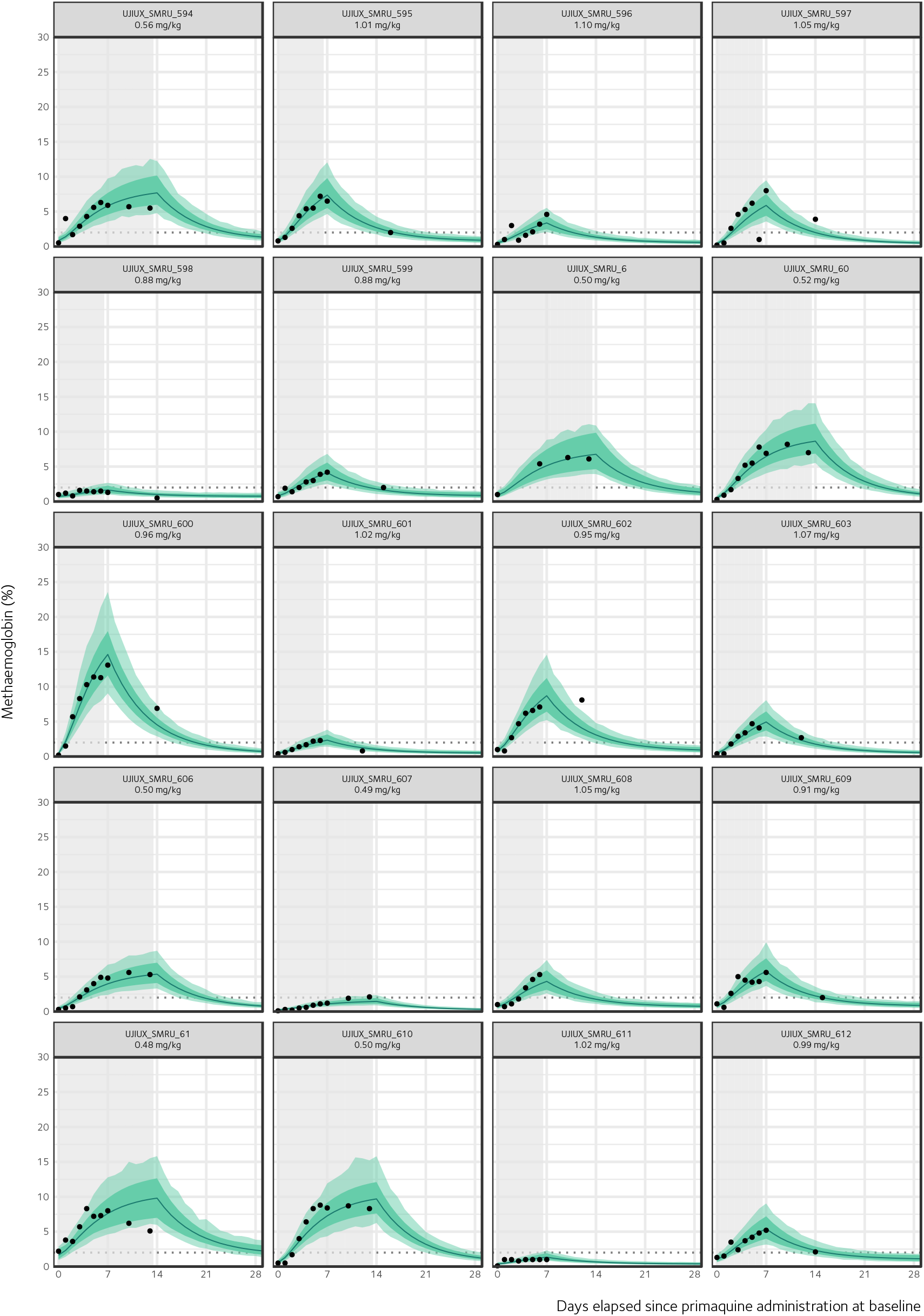
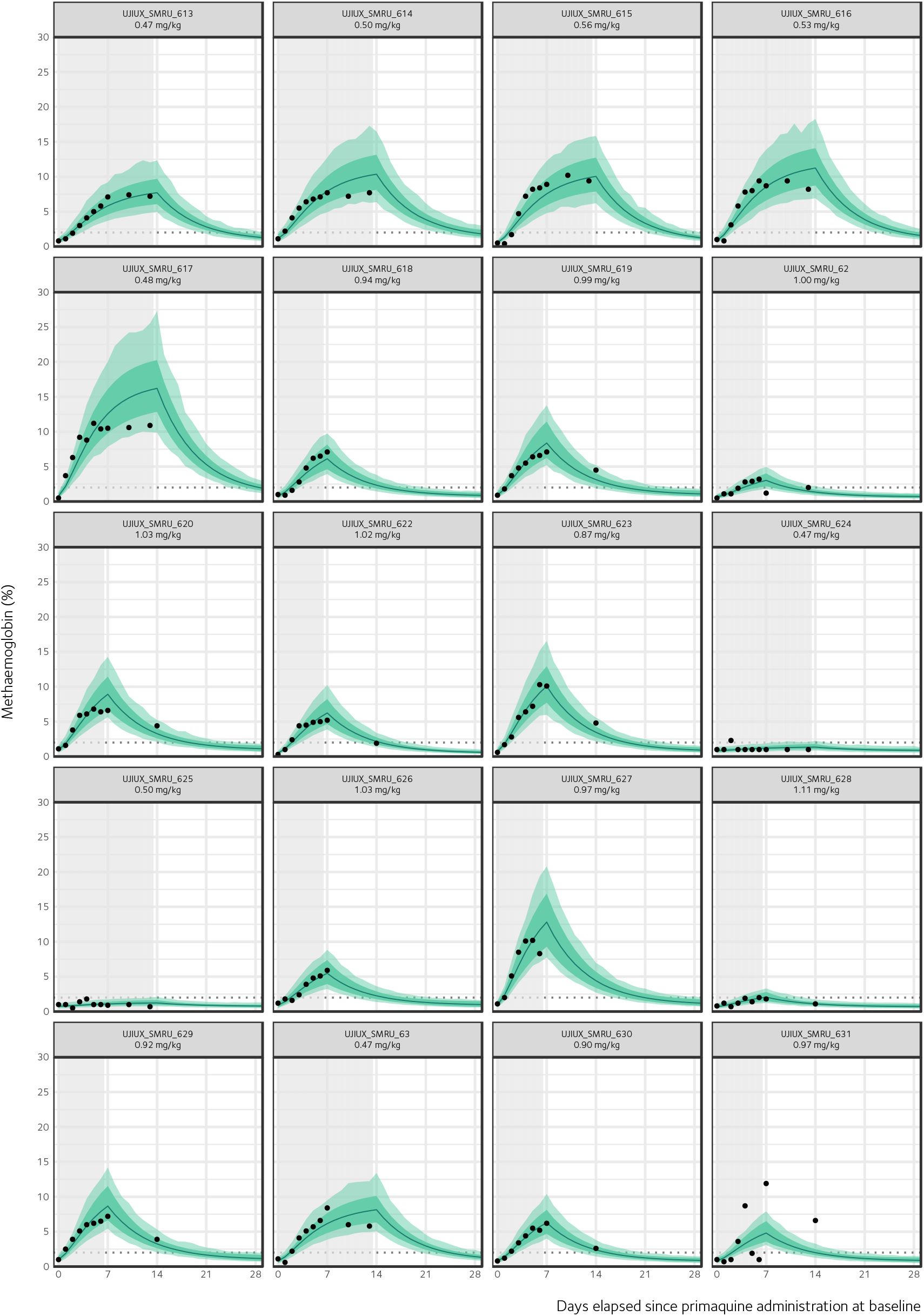
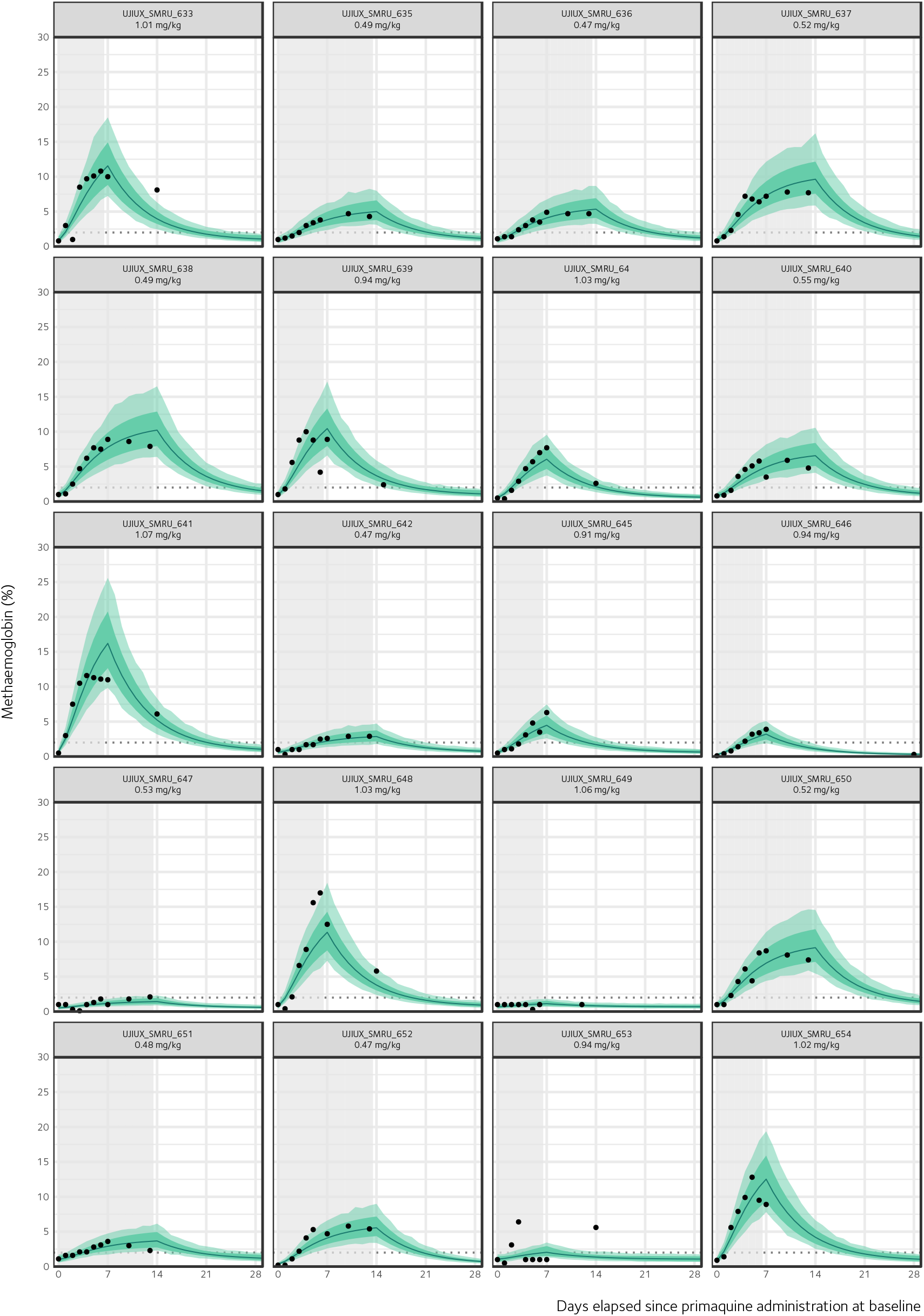
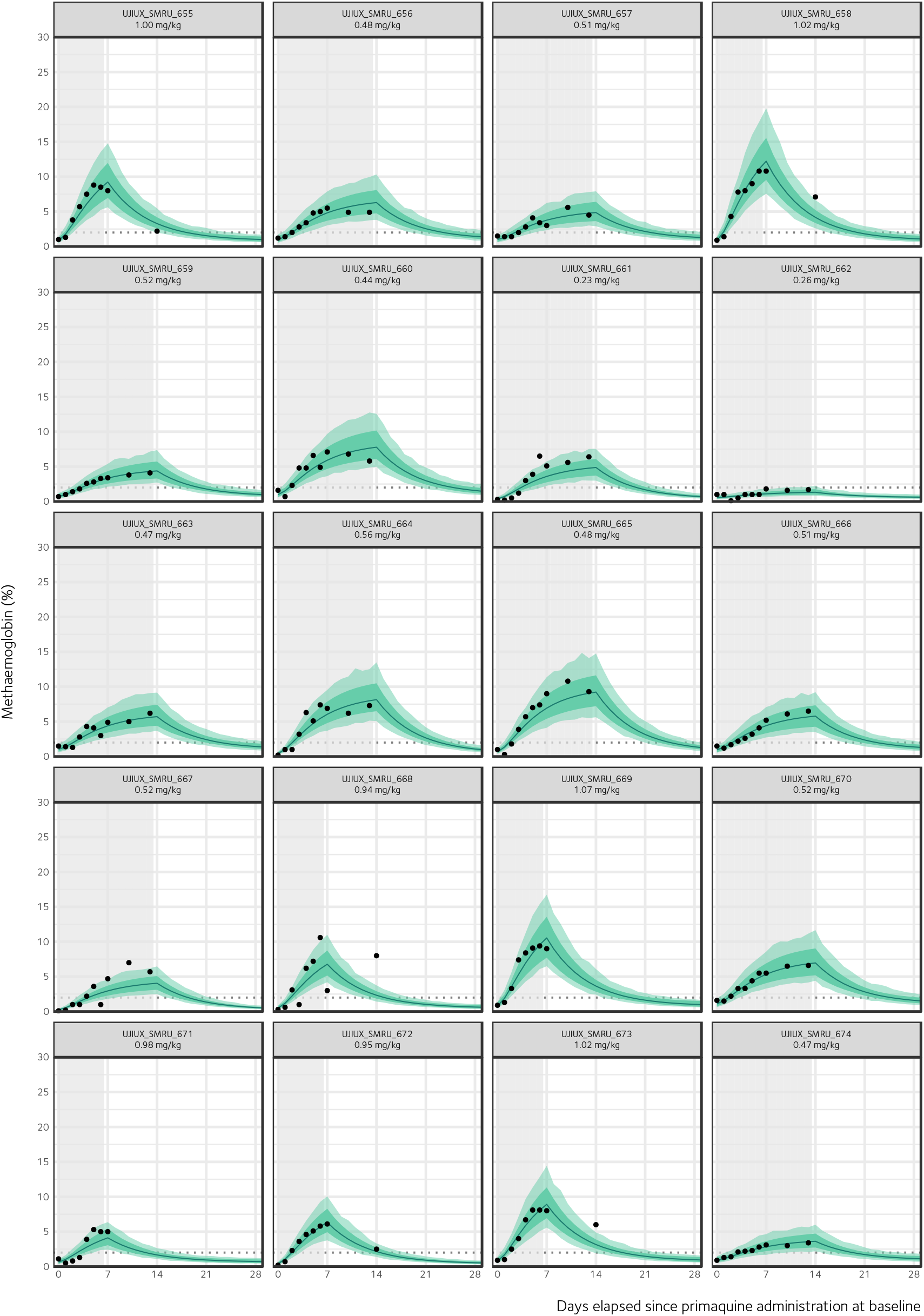
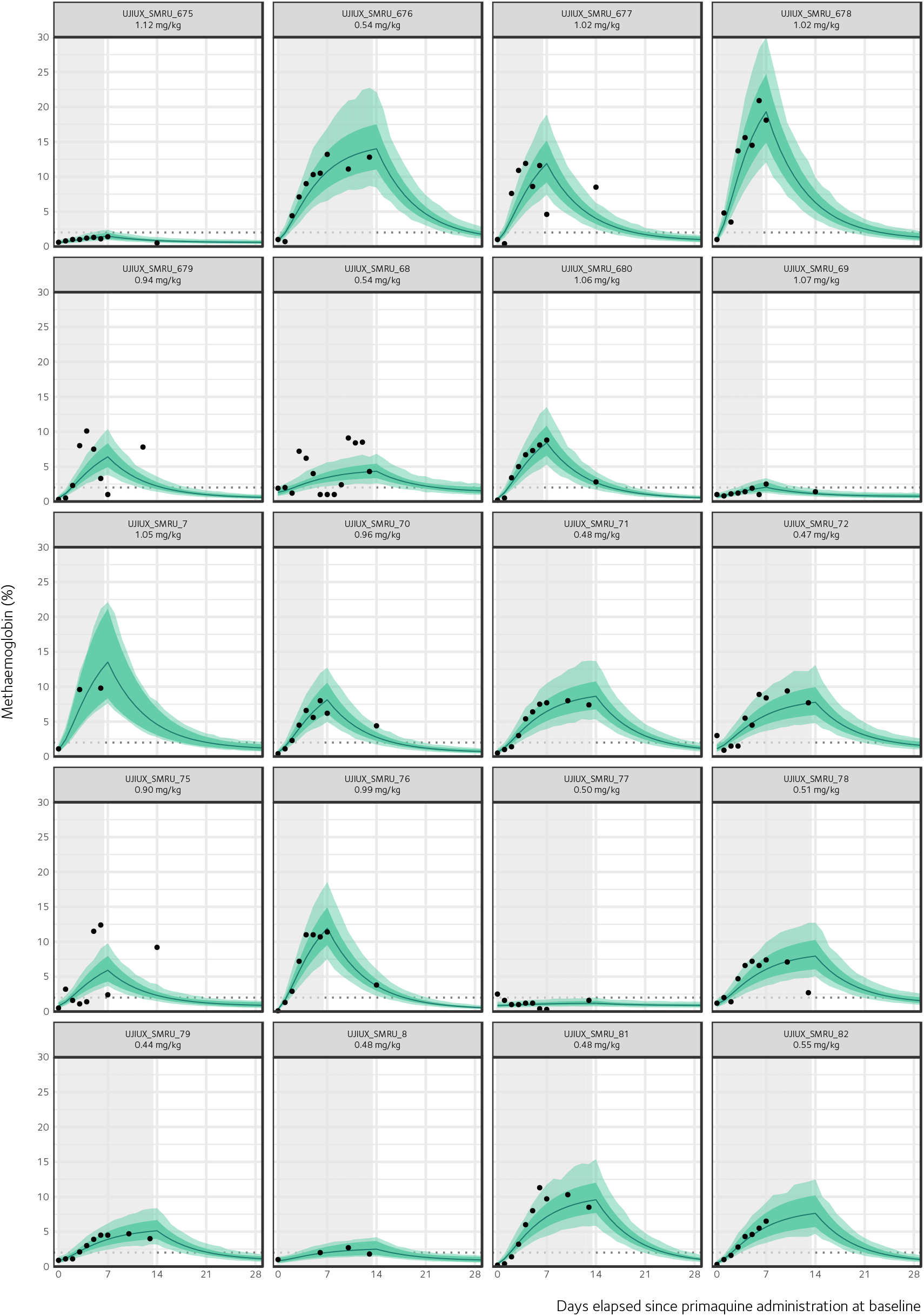
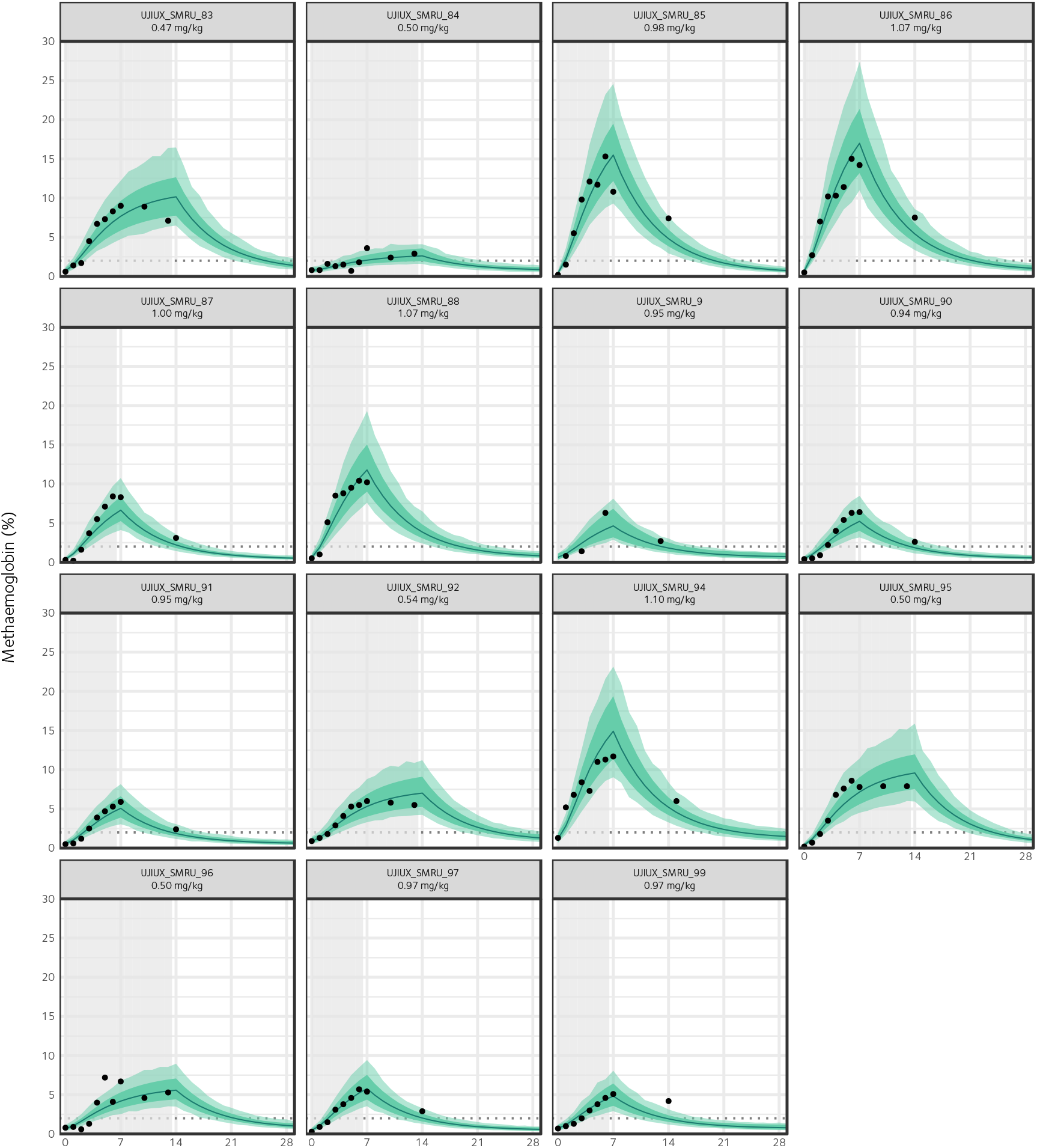
Individual-level posterior predictive checks Observed methaemoglobin concentrations (black dots) overlaid with model predictions for individual patients across all study sites and primaquine regimens. Grey shaded region indicates the period during which patients received daily primaquine dosing. Solid green line represents the posterior median prediction; inner band represents the 95% credible interval for the median; outer band represents the 80% prediction interval (additionally incorporating inter-individual variability and residual measurement error). Horizontal dotted line indicates the approximate steady-state methaemoglobin concentration (*<* 2%) expected in the absence of drug exposure. Each panel is labelled with patient ID, study site, and primaquine daily dose (mg/kg).

